# Frequent asymptomatic carriage and household transmission of non-typhoidal *Salmonella* in urban Malawi: a prospective longitudinal cohort and modelling study

**DOI:** 10.64898/2026.12.20.26371051

**Authors:** Peter I. Johnston, Kenneth Chizani, Esmeda Chirwa, Helen Dale, Priyanka Patel, Agness Lakudzala, James Jafali, Sarah Gallichan, Jon Rigby, Niza Silungwe, Chifundo Mkwangwanya, Tamando Kachala, Chipiliro Mhango, Yohane Diness, Star Mpesi, Richard Wachepa, James E. Meiring, Edward Cunningham-Oakes, Angeziwa Chunga, Tonney Nyirenda, Nicholas Feasey, Chris Jewell, Melita A. Gordon

## Abstract

**Background:** Invasive non-typhoidal *Salmonella* (iNTS) disease causes high mortality in Africa, yet enteric transmission remains poorly described. We characterised enteric NTS (eNTS) acquisition, loss, and household dependence in urban Malawi.

**Methods:** In a prospective whole-household cohort in Blantyre, we collected alternate-day stool samples for ≥28 days. We used culture, PCR, whole-genome sequencing, Cox models, and Bayesian hidden Markov models.

**Findings:** We enrolled 336 participants from 76 households and tested 4414 stools. PCR-defined eNTS affected 158 (47·0%) participants and 64 (84·2%) households. Three of 266 PCR-positive stools were diarrhoeal. Incidence was 14·76 episodes per 1000 person-days at risk (95% CI 11·49–18·15) and mean episode duration 3·0 days (95% CI 2·4–3·8). Each additional latently infected co-resident increased next-day acquisition odds 2·39-fold (95% CrI 1·72–3·21). Leaving the house was associated with higher acquisition hazards, and piped utensil-washing water and hand hygiene with lower hazards. We found no evidence of higher incidence in children younger than 5 years. Seven invasive-associated *S.* Typhimurium ST313 genomes came from six participants in four households.

**Interpretation:** iNTS disease is likely to be sustained not by long-term carriage among a restricted population, but by high-incidence, rapid-turnover, largely asymptomatic enteric exposure. Alternate-day sampling revealed brief, household-dependent events consistent with community seeding and household amplification. The disconnect between childhood eNTS exposure and iNTS disease could reflect differential exposure to invasive lineages, susceptibility to invasion, or both. The associations with water and hygiene suggest considerable scope for community prevention to complement vaccination against invasive disease.

**Funding:** Wellcome and NIHR.

**Research in context:** *Evidence before this study:* We searched PubMed from inception to August 26, 2026, without language restrictions, using terms for non-typhoidal *Salmonella*, asymptomatic carriage or shedding, longitudinal sampling, households, and African settings where iNTS is endemic. We identified 156 unique records. Prior research shows that NTS lineages associated with invasive disease can be recovered from the stool of asymptomatic individuals; patients with iNTS disease and their household contacts occasionally harbour NTS bacteria clonal to the invasive isolate in their stool. These findings support the premise that humans are an important NTS reservoir in iNTS disease endemic settings, and give rise to the term enteric NTS (eNTS) to describe subclinical gastrointestinal NTS detection. Previous research sought to identify eNTS by tracing index cases from healthcare settings to home, entailing delays that likely obscured the transmission that gave rise to the case. Prospective follow up of non-case linked households in case-control studies was not sufficiently granular to resolve short-lived detection. The natural history of eNTS was therefore unresolved.

*Added value of this study:* We prospectively sampled whole households on alternate days, allowing us to observe eNTS acquisition and loss. We found evidence for a shift in our conceptualisation of endemic NTS transmission: rather than a small, stable pool of long-term carriers, a much wider population appears to participate in the continual, largely silent, acquisition and loss of NTS. Community exposure appeared to seed households, where acquisition was amplified. Unpiped water was frequently NTS-contaminated. Using piped water for washing utensils and performing hand hygiene were both associated with lower eNTS-acquisition hazards. Children younger than 5 years, who bear the highest burden of iNTS disease, did not have higher enteric exposure. We recovered invasive-associated *S.* Typhimurium ST313 from eNTS cases, placing lineages commonly responsible for invasive disease in the described context.

*Implications of all the available evidence:* Our findings broaden understanding of NTS transmission beyond the visible endpoint of bloodstream infection and the traditional focus on zoonotic reservoirs, highlighting hidden enteric exposure, environmental hygiene, and the mechanisms that amplify similar eNTS exposure into disproportionate iNTS burden in certain populations. The household emerges as a practical unit in which transmission might be interrupted. Safer domestic water use and hand hygiene provide potential WASH targets. Surveillance and vaccine-site preparation should triangulate eNTS exposure, iNTS disease, and susceptibility. Vaccines that interrupt household amplification could confer population benefit not captured by individual invasive-disease endpoints. Beyond *Salmonella*, low-resolution sampling might create false certainty about persistence and transmission of other silent, transient, or repeatedly reacquired infections.

## Introduction

Invasive non-typhoidal *Salmonella* (iNTS) disease is a severe disseminated infection disproportionately affecting young children in Africa south of the Sahara.^1,2^ Estimates suggest that 500,000-550,000 iNTS cases incur 4 to 5 million disability adjusted life years annually.^1–4^ In Africa case fatality exceeds 17%,^5^ while average per-episode costs exceed those of other endemic threats like malaria or diarrhoea.^6^ Incidence peaks in children under five years and falls markedly thereafter,^2^ but it is not known whether the prerequisite gastrointestinal exposure preceding iNTS follows the same age pattern. Two serovars - *Salmonella enterica* serovars Typhimurium (*S.* Typhimurium) and Enteritidis (*S.* Enteritidis) - account for >85% of iNTS cases.^7^

iNTS disease is a WHO priority pathogen for vaccine development.^8^ Expert consultations cite poor understanding of endemic transmission as a critical barrier to the evaluation of current iNTS vaccine candidates.^9,10^ Understanding NTS transmission is imperative to inform and optimise water, sanitation and hygiene (WASH) and vaccine mediated iNTS prevention.^9^

In Malawi, iNTS cases have been detected since 1998, when blood culture surveillance began through the Malawi Liverpool Wellcome Programme,^11^ suggesting consistent endemic transmission. This differs from the episodic foodborne or zoonotic pathways that sustain *Salmonella* gastroenteritis in high-income settings with industrialised food production.^12^ In Africa, prevalent *Salmonella* pathotypes (such as *S.* Typhimurium ST313^13,14^ and specific lineages of *S.* Enteritidis ST11^15^) and host susceptibilities (including malaria, HIV, sickle cell disease, and malnutrition^2,16^) conspire to create the conditions for invasive disease. These salmonellae may, however, reach the bloodstream without causing the gastroenteritis associated with their more generalist cousins.^16^ Colonisation by NTS in the absence of symptoms, termed enteric NTS (eNTS),^17^ is a largely invisible and as-yet unquantified component of iNTS epidemiology.

Genomes of human iNTS isolates associated with invasive lineages in Africa are genetically distinct from NTS found in cross-sectional studies among household or domestic animals, food, and household environments in the same communities^18–21^, and show evidence of degradation and host adaptation.^13–15,22^ Genetically near-identical NTS isolates have been recovered from the stools of patients with iNTS disease and their asymptomatic household contacts.^21,23^ Targeted sampling of household animals and the environment in Blantyre recovered diverse NTS but found no isolates matching invasive strains.^21^ Thus, it has been hypothesised that iNTS disease is sustained by largely unobserved transmission within the human population.^17^ As with typhoid, contaminated water and domestic environments may provide indirect pathways between successive human infections, so called long-cycle transmission.^24^

The frequency and duration of eNTS have hitherto been poorly described in settings where iNTS disease is endemic.^9^ Previous case-linked studies and infrequent sampling schedules could not resolve brief episodes of acquisition and loss, recurrence, or temporal dependence between household detections.^21,23,25^

Here we present a prospective longitudinal household cohort study from an informal settlement in Malawi, designed to describe in granular detail the enteric transmission processes from which invasive disease emerges. We hypothesised that iNTS is sustained by asymptomatic transmission of NTS bacteria; that repeated eNTS detections within households would reveal transmission pathways; and that eNTS risk varies with individual and household behaviours, demographics, environmental exposures, and living circumstances.

## Methods

### Study design and setting

We recruited in Ndirande, an informal settlement in Blantyre, Malawi, with high population density and limited WASH infrastructure.^26^ Fieldwork ran from November 2023 to July 2024; laboratory analyses finished in July 2025.

### Participants and recruitment

We recruited households from random spatial coordinates, half within 100 metres of the Nasolo River and half beyond. At each coordinate, a bottle spin determined direction of approach, and we recruited the first household encountered, repeating the process where a household was ineligible or declined participation.

Eligible households comprised ≥four permanent residents including one child aged <18 years, spoke Chichewa or English, and planned no relocation within three months (appendix section 2.1).

### Study procedures and data collection

Consenting households received at least 14 visits over 28 days. Participants provided alternate-day stool samples. We extended follow-up where an index stool culture-positive event occurred with fewer than 14 days of scheduled observation remaining. We followed persistently positive individuals weekly until they provided two consecutive culture-negative stools.

We collected demographic, socioeconomic, behavioural, contact, medical, and WASH data on enrolment; we recorded symptom data at each subsequent visit.

We collected three grab-water and three bootsock samples from each household and up to two Moore swabs from the household’s usual river access points.

The appendix (section 2.1), an online repository (https://zenodo.org/records/15690901) and the published study protocol provide full study procedures and materials.^27^

### Laboratory methods

We cultured stool samples after selenite enrichment, presumptively identifying salmonellae by morphologic appearance and flagellin latex agglutination to inform immediate study follow-up procedures. Single colonies of presumptive *Salmonella* were subsequently whole genome sequenced (WGS). Environmental samples followed the same pathway after BPW pre-enrichment.^28^

We extracted DNA from stool-inoculated selenite and environmental BPW enrichment media using a magnetic bead-based protocol and performed real-time qPCR targeting pan-*Salmonella* marker tetrathionate reductase (*ttr),* as previously described.^29^

Full laboratory and assay methods are provided in the appendix (section 2.2).

### Outcomes and definitions

Our primary outcome was longitudinal detection of the pan-*Salmonella ttr* target in stool using an empirically derived cycle threshold (Ct).

A positive PCR test after two consecutive negatives marked a new eNTS episode. Two consecutive negatives established clearance. We assigned onset to 24 h before the first positive test and offset to 24 h after the last (appendix sections 2.4–2.5, figure S3). We estimated incidence from completed episodes per person-time at risk and prevalence from the proportion of evaluable person-time spent in completed episodes. Household bootstrapping yielded 95% CIs.

Bristol stool types 6–7 were considered diarrhoeal; household environmental contamination was defined by culture or PCR detection in any linked environmental specimen.

### Study size

Study-size modelling targeted at least 25 new-onset eNTS episodes over 28 days and indicated ≥60 households (approximately 300 participants).^27^

### Statistical and mathematical frameworks

An expert panel combined overlapping CRF measures, excluded implausible predictors, and identified wealth indicators; the first principal component of the latter formed the household wealth index.

We prespecified age, sex, and household wealth as confounders. We used elastic-net penalised Cox regression to select 12 predictor groups, keeping households intact during ten-fold cross-validation.^30^ We fitted start–stop Cox proportional hazards models for first events and Andersen–Gill models for first and recurrent events. Episodes with an observed onset contributed to these analyses even if clearance was unobserved.

We fitted two Bayesian hidden Markov models (HMMs) with daily transitions between susceptible and infected states. The individual-level HMM estimated daily acquisition and clearance probabilities. In the household HMM, acquisition depended on the number of infected co-residents the previous day, baseline environmental contamination, mobility, and a household random intercept. Both models allowed for imperfect PCR detection in either state. Conditional on PCR amplification, we modelled all observed Ct values using state-specific normal distributions. We modelled non-amplification by cycle 45 separately and treated missing tests as uninformative. We report posterior medians with 95% credible intervals (CrIs). Full details are in appendix (section 2.11).

As a sensitivity analysis, we compared the observed distribution of completed episodes per participant with that expected under a Poisson acquisition model offset by individual time at risk, using one-sided simulations to test for excess within-person recurrence.

We repeated episode-based epidemiological analyses across alternative PCR thresholds from Ct ≤30 to Ct ≤40 and Bayesian analyses using alternative prior specifications. We performed analyses in R 4.3.3 using psych (v2.5.6), glmnet (v4.1.0), and survival (v3.8.3), and fitted Bayesian models in Stan 2.37.0 through cmdstanr (v0.9.0.9000), using posterior (v1.6.1) and loo (v2.8.0) for posterior summaries and model assessment.^31–33^

Full statistical methods, model specifications, priors, diagnostics, and sensitivity analyses are provided in the appendix (sections 2.5–2.13).

### Bioinformatic methods

We depleted human reads, classified host-depleted WGS libraries, capped sequencing depth at 120×, and assessed assemblies against prespecified quality-control criteria.^34^ We assigned serovars, sequence types (Achtman scheme), and AMR determinants, reconciled technical replicates, and inferred a maximum-likelihood core-genome phylogeny. Full bioinformatic methods, quality-control thresholds, and software versions are provided in the appendix (section 2.14, table S5).

### Ethics

We obtained ethical approval from the Malawi College of Medicine Research Ethics Committee (P.06/23-0093) and University of Liverpool Central University Research Ethics Committee D (12765); the University of Liverpool sponsored the study.

Study materials were available in English or Chichewa; each household member gave individualised consent; parents / guardians consented for children, and children aged 7– 17 years were also invited to assent.

## Results

### Participants and follow-up

We screened 131 households and enrolled 76 (58·0%; 336 participants); 41 of 55 non-enrolled households declined, and 14 were ineligible (Figure 1). Median household size was six (IQR 5–7).

**Figure 1.**
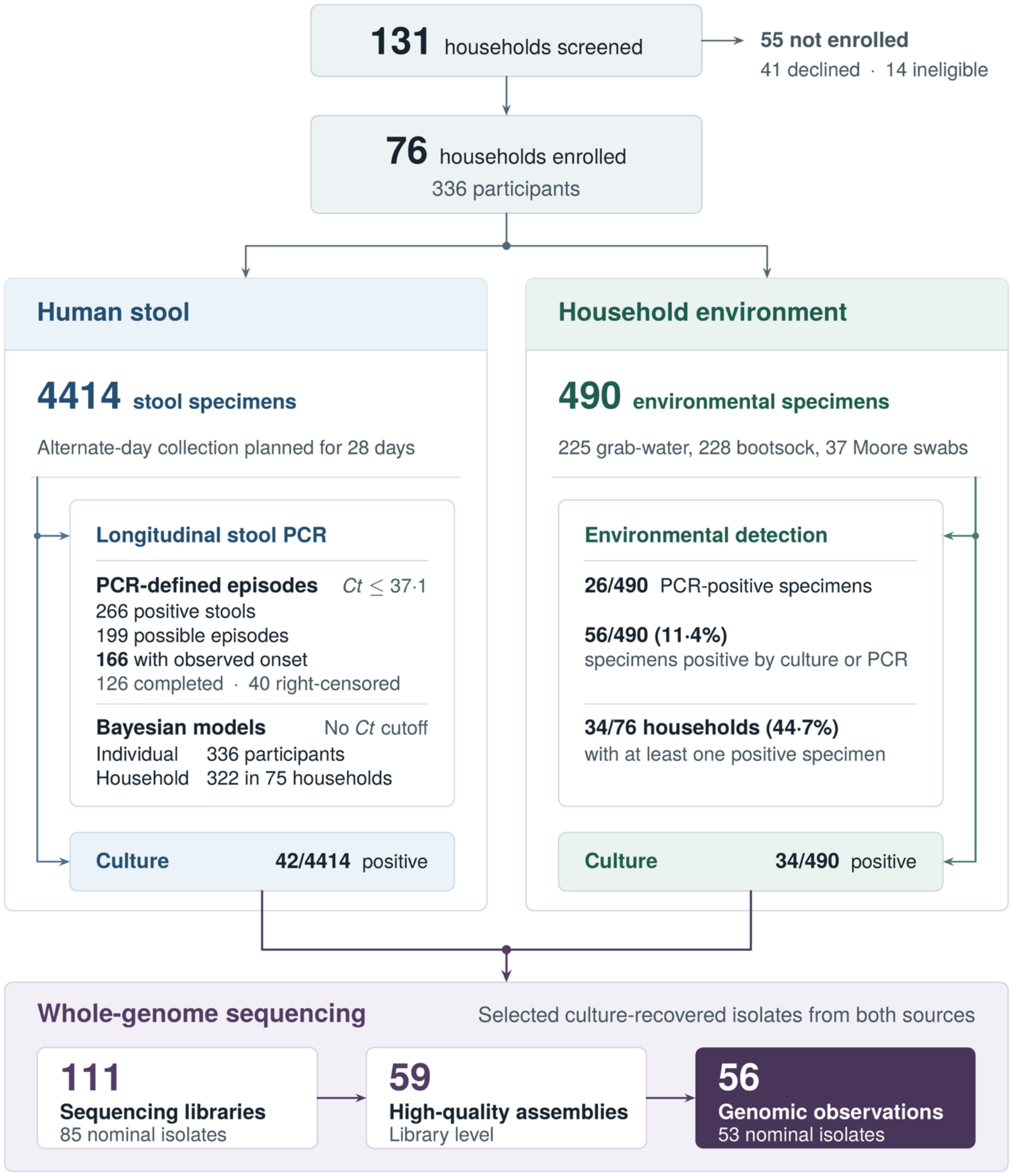
Recruitment, longitudinal sampling, microbiological ascertainment, and analytical populations in the TiNTS study. Participants underwent alternate-day stool sampling for at least 28 days, with parallel human, environmental, and genomic analyses. PCR-defined episodes used Ct ≤37·1; Bayesian models used amplification and Ct values without this threshold. Ct=cycle threshold; PCR=polymerase chain reaction; WGS=whole-genome sequencing. Culture and genomic analyses incorporated isolates recovered from both human stool and environmental specimens.

Ages ranged from 14 weeks and 6 days to 72.6 years, with a median of 17.2 years; 175/336 participants (52.1%) were aged under 18 years and 161/336 (47.9%) were aged 18 years or older; 213/336 participants (63·4%) were female.

All households met the contemporaneous World Bank extreme-poverty definition (Table 1). We collected 4414 stools, representing 86·2% of expected scheduled samples (median 13 per participant), over 9850 evaluable person-days.

**Table 1.**
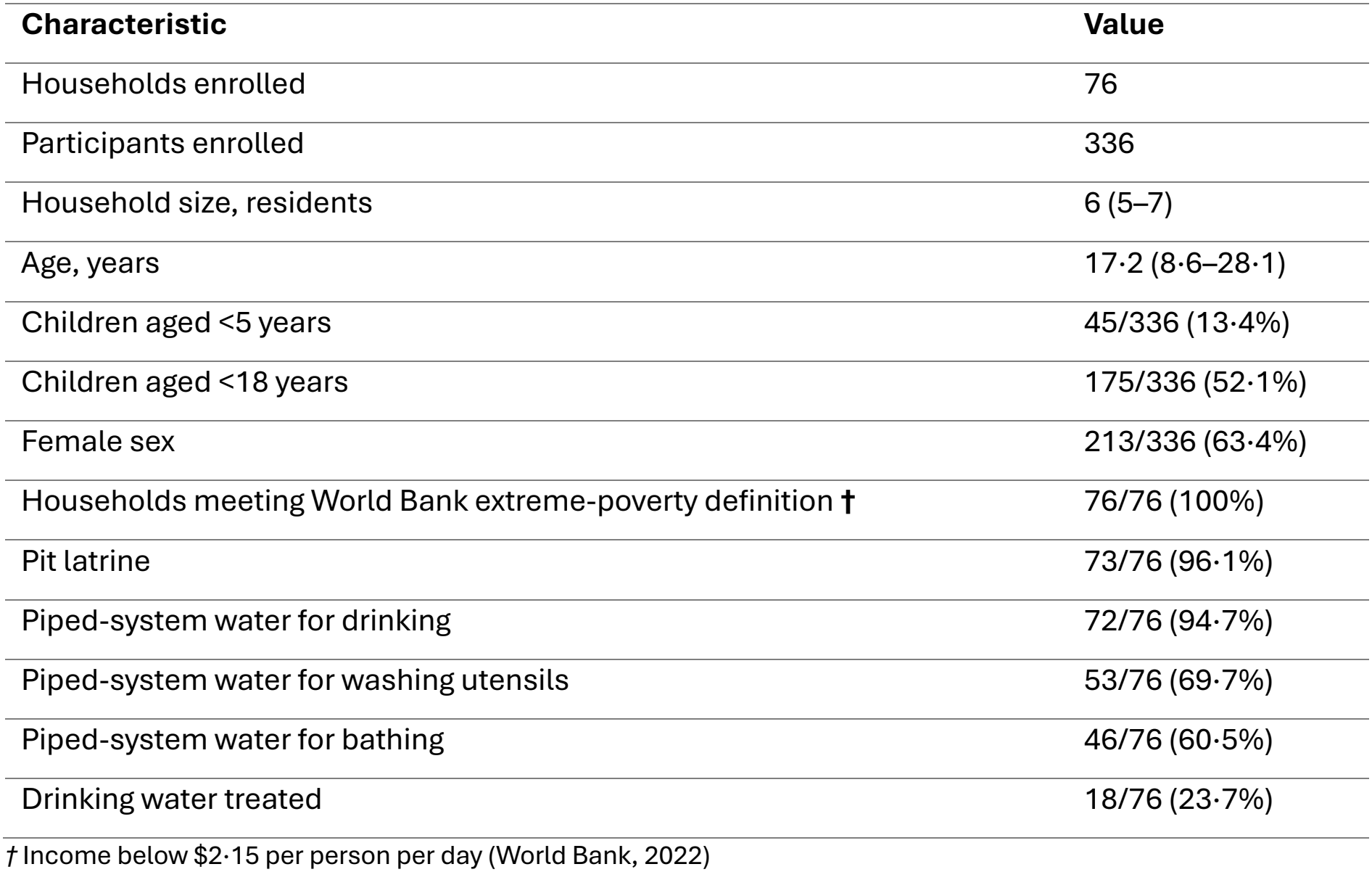
Baseline participant, household, socioeconomic, sanitation, and water-use characteristics.

| **Characteristic** | **Value** |
|---|---|
| Households enrolled | 76 |
| Participants enrolled | 336 |
| Household size, residents | 6 (5–7) |
| Age, years | 17·2 (8·6–28·1) |
| Children aged <5 years | 45/336 (13·4%) |
| Children aged <18 years | 175/336 (52·1%) |
| Female sex | 213/336 (63·4%) |
| Households meeting World Bank extreme-poverty definition **†** | 76/76 (100%) |
| Pit latrine | 73/76 (96·1%) |
| Piped-system water for drinking | 72/76 (94·7%) |
| Piped-system water for washing utensils | 53/76 (69·7%) |
| Piped-system water for bathing | 46/76 (60·5%) |
| Drinking water treated | 18/76 (23·7%) |

*†* Income below \$2·15 per person per day (World Bank, 2022)

### Microbiological detection and symptoms

Calibration against 29 culture-positive, genome-confirmed *Salmonella* samples (identified by an early sequencing run of culture-positive isolates conducted while field work was ongoing) gave an operational PCR threshold of Ct ≤37·1; positive and negative percent agreement with culture were 72·5% and 94·6%, respectively (appendix section 3.3; figure S6).

Of 4414 stools, 42 (0·95%) were culture-positive and 266 (6·0%) PCR-positive; 30 were concordant (236 PCR-only positive, and 12 culture-only positive). PCR-only detections had higher median Ct than concordant samples (29·2 vs 22·1). NTS were isolated from 33/336 participants (9·8%) in 24/76 households (31·6%); PCR-defined eNTS was detected in 158 individuals (47·0%) and in 64 households (84·2%), including 47 households (73·4%) with more than one PCR-positive participant (Figure 2).

**Figure 2.**
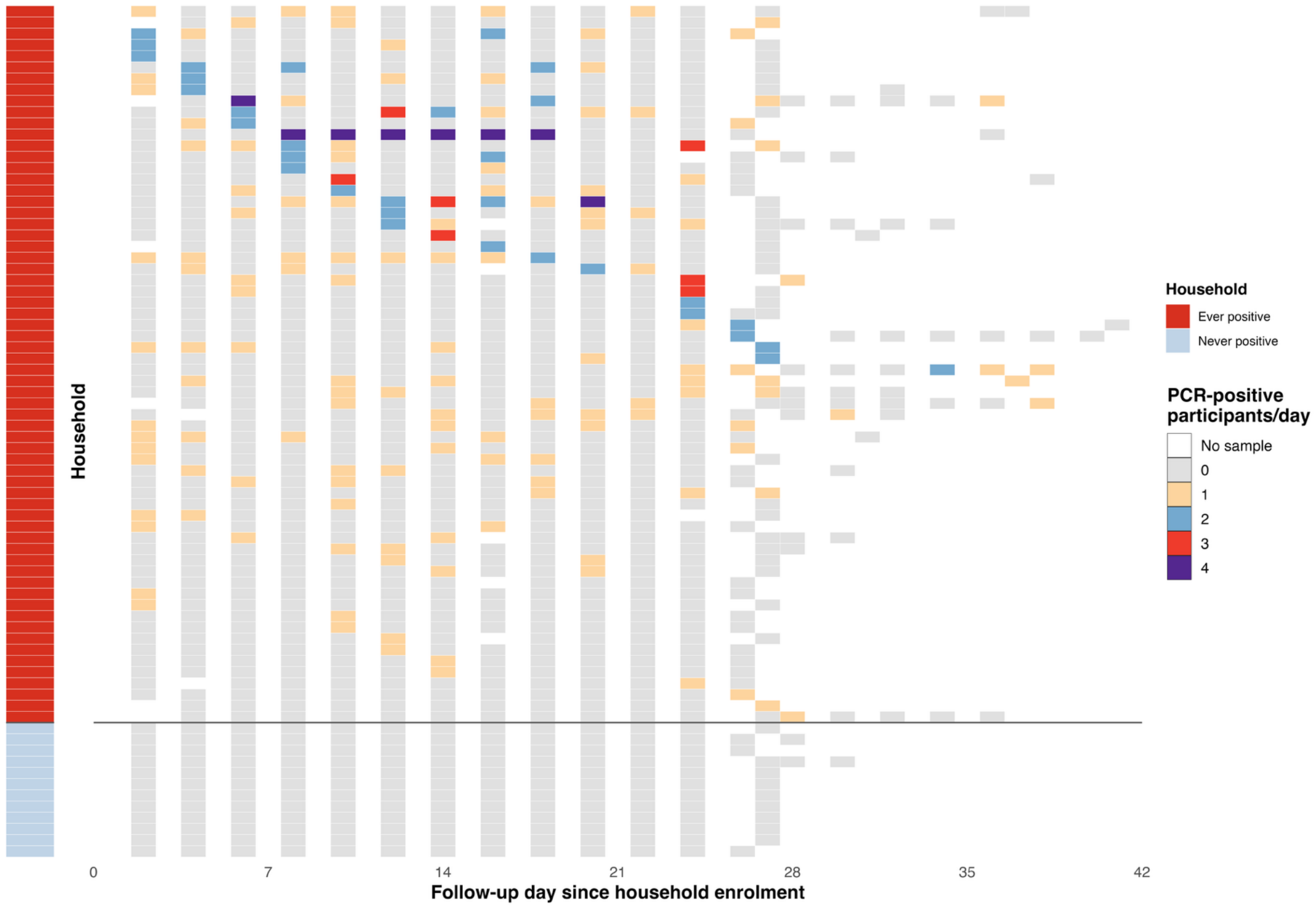
Temporal distribution of PCR-defined enteric non-typhoidal Salmonella detection within households. Heatmap shows the number of PCR-positive participants per household by follow-up day; households are grouped by whether any participant was PCR-positive during follow-up. Within each group, households are ordered chronologically by enrolment date.

Bristol stool types 6–7 (suggestive of diarrhoea) occurred in 3 of 266 PCR-positive stools (1.1%) and 88 of 4148 PCR-negative stools (2.1%). None of the 42 culture-positive stools were Bristol types 6–7, compared with 91 of 4372 culture-negative stools (2.1%). Among sampling visits with symptom data, 98.1% of PCR-positive visits and 92.9% of culture-positive visits had no self-reported diarrhoeal symptoms (Table 2).

**Table 2.** Bristol stool form and self-reported diarrhoeal symptoms by stool PCR and culture result.

| **Measure** | **PCR-positive** | **PCR-negative** | **Culture-positive** | **Culture-negative** |
|---|---|---|---|---|
| **Bristol stool type 6 or 7** | 3/266 (1·1%) | 88/4148 (2·1%) | 0/42 (0%) | 91/4372 (2·1%) |
| **Self-reported diarrhoeal symptoms** | 5/263 (1·9%) | 96/4098 (2·3%) | 3/42 (7·1%) | 98/4321 (2·3%) |

### eNTS incidence, prevalence and duration

Of 199 possible PCR-defined episodes, 166 had an observed onset (125 first and 41 recurrent). Of these, 126 also had an observed offset and contributed 380 episode-days. Mean duration was 3·0 days (95% CI 2·4–3·8) and median duration was 2 days. Incidence of eNTS was 14·76 per 1000 person-days at risk (126/8537; 95% CI 11·49–18·15) and prevalence 4·26% (380/8917; 95% CI 3·00–5·83; Table 3).

**Table 3.** Microbiological detection, environmental contamination, and longitudinal burden of PCR-defined enteric non-typhoidal Salmonella.

| **Measure** | **Result** |
|---|---|
| Stool samples tested | 4,414 |
| Culture-positive stools | 42/4,414 (0·95%) |
| Participants with culture-confirmed NTS | 33/336 (9·8%) |
| Households with culture-confirmed NTS | 24/76 (31·6%) |
| PCR-positive stools | 266/4,414 (6·0%) |
| Participants with PCR-defined eNTS | 158/336 (47·0%) |
| Households with PCR-defined eNTS | 64/76 (84·2%) |
| PCR-positive households with >1 PCR-positive participant | 47/64 (73·4%) |
| Completed PCR-defined eNTS episodes | 126 |
| Mean episode duration | 3·0 days (95% CI 2·4–3·8) |
| Median episode duration | 2·0 days † |
| Incidence | 14·76 per 1000 person-days at risk (95% CI 11·49–18·15) |
| Person-time prevalence | 4·26% (95% CI 3·00–5·83) |
| PCR-positive stools with Bristol type 6–7 | 3/266 (1·1%) |
| Culture-positive stools with Bristol type 6–7 | 0/42 (0%) |
| Households with environmental NTS detected by culture or PCR | 34/76 (44·7%) |

†*We assigned a duration of 2 days to episodes comprising a single positive stool*

### Age-specific incidence

Incidence of eNTS was not higher among children aged <5 years compared with participants aged 5 years or older (incidence rate ratio 0·68, 95% CI 0·36–1·18, Figure 3).

**Figure 3.**
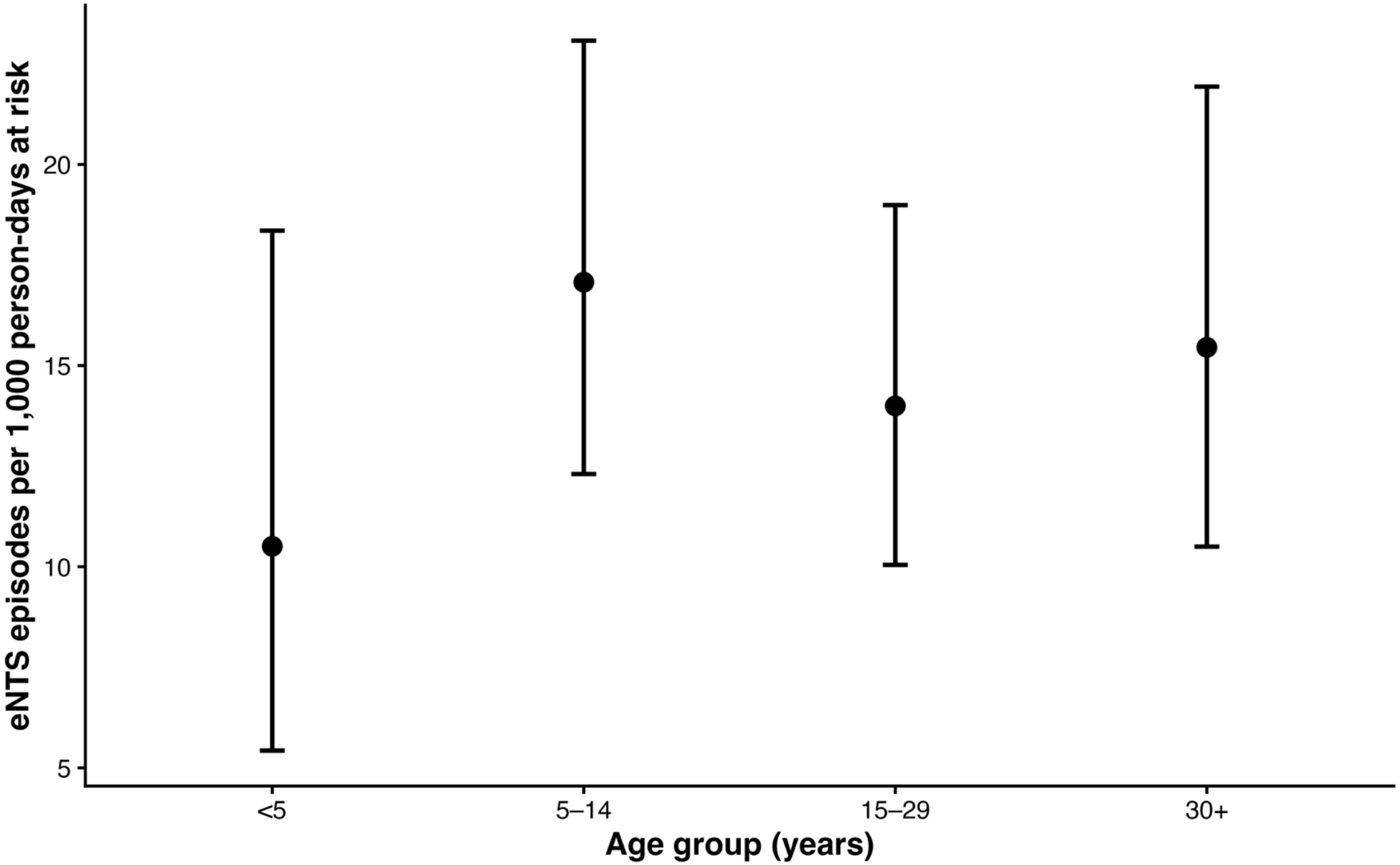
Age-specific incidence of completed PCR-defined eNTS episodes. Incidence is shown per 1,000 evaluable person-days at risk for prespecified age groups. Children aged <5 years did not have higher incidence than participants aged ≥5 years (incidence-rate ratio 0·68, 95% CI 0·36–1·18; p=0·21). Points show age-specific incidence with 95% confidence intervals.

### Latent eNTS dynamics and household dependence

The individual-level HMM predicted 28 acquisitions per 1000 susceptible person-days (95% CrI 21–35) and 449 clearances per 1000 infected person-days (376–526). Mean duration of latent infection was 2·23 days (95% CrI 1·90–2·66).

PCR amplification probability was 84·6% (95% CrI 77·2–89·8) in the latent infected state and 3·6% (2·8–4·6) when susceptible; mean Ct was 26·9 and 37·5, respectively.

Among susceptible participants, each additional latently infected co-resident was associated with 2·39 times the odds of eNTS acquisition the following day (95% CrI 1·72– 3·21). The coupled model included 322 participants in 75 households; one 14-resident household was excluded for computational tractability.

Each additional day leaving the house increased acquisition odds (OR 1·07, 95% CrI 1·00–1·13); baseline environmental contamination was weaker and uncertain (1·17, 0·81–1·70), with residual between-household heterogeneity (1-SD OR 1·49, 1·03–2·01).

Leave-one-household-out diagnostics identified three influential households in the coupled model, including one with Pareto-k >1.

Full posterior estimates and model diagnostics are in the appendix (section 3.12; table S15; figures S10–S13).

### Environmental samples

Among 490 environmental samples, 56 (11·4%) were culture-positive, PCR-positive, or both, affecting 34/76 households (44·7%); un-piped grab water was more often positive than piped water (8/38 [21·1%] vs 8/179 [4·5%]).

### Predictor selection and wealth index

Expert review retained 49 candidate predictors and 27 wealth indicators: PCA of which produced the wealth index. Elastic net selected 12 predictor groups; nine were retained at the target model size across all seven tested α values and three across four of seven (appendix section 3.10; table S11).

### Factors associated with eNTS events

The first-event model included 125 events and 6957 person-days, adjusted for the 12 selected groups plus age, sex, and wealth (Figure 4).

**Figure 4.**
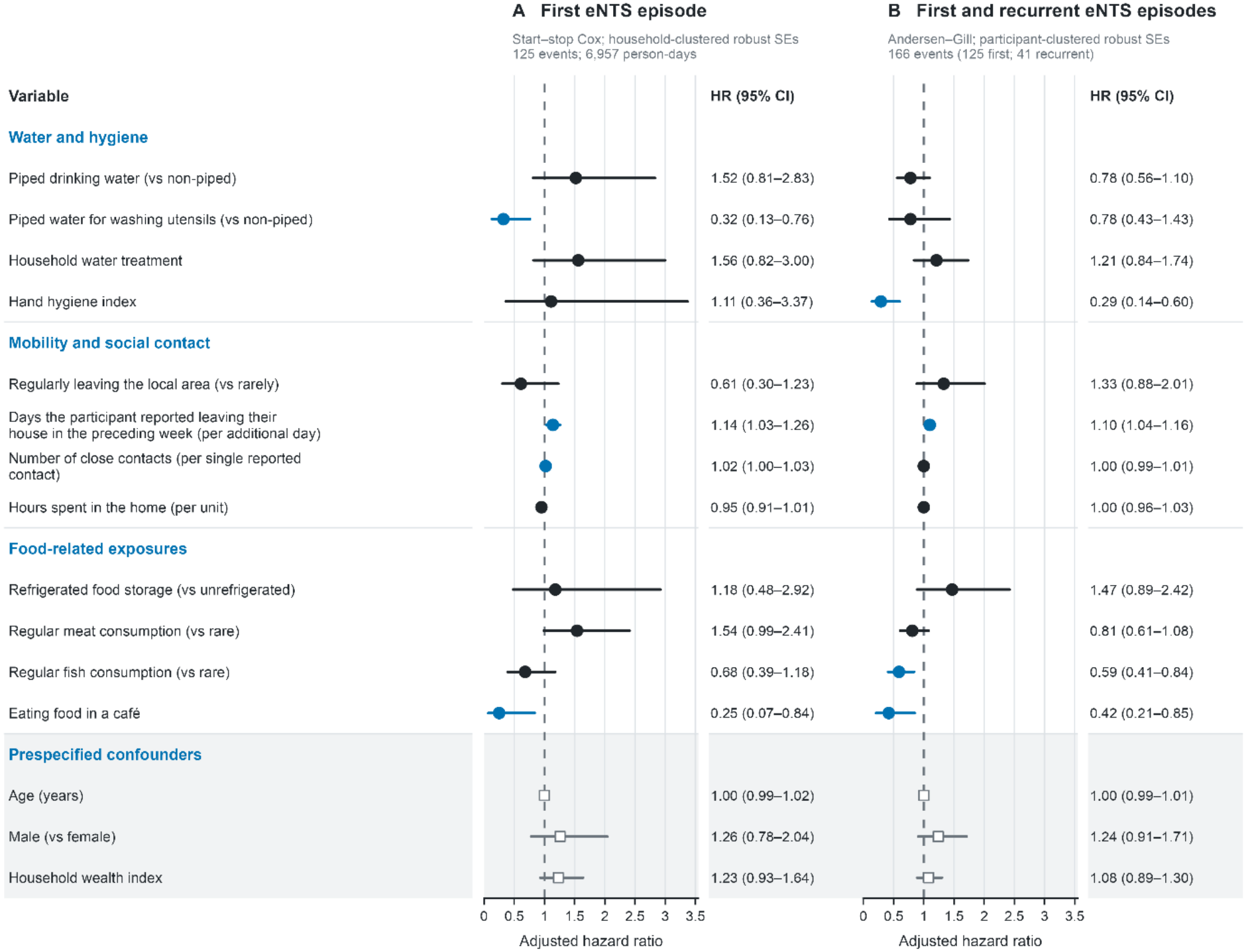
Factors associated with PCR-defined eNTS events. Forest plots show hazard ratios with 95% confidence intervals from (A) the final first-event Cox proportional-hazards model (125 events; 6,957 person-days) and (B) the Andersen–Gill recurrent-event model (166 first and recurrent events). Both models included the 12 elastic-net-selected predictor groups and prespecified adjustment for age, sex, and household wealth

First-event hazard was higher for each additional day participants left the house in the week before enrolment (HR 1·14, 95% CI 1·03–1·26) and for each additional person they reported being within arm’s reach of on the day before enrolment, including household members (HR 1·02, 95% CI 1·00–1·03). Hazard was lower in households that used piped rather than unpiped water to wash utensils (HR 0·32, 95% CI 0·13–0·76).

Recurrent-event analyses supported the mobility association (HR 1·10 per day, 95% CI 1·04–1·16) and identified hand hygiene as protective (0·29, 0·14–0·60). Fish eating and café associations were inverse; full models are shown in appendix tables S12–S13.

### Genomic characterisation

The final dataset comprised 56 genomic observations from 53 isolates. All seven *S.* Typhimurium genomes were stool-derived ST313 and clustered within Malawian bloodstream lineage 2.^14,35^ Six were identical across the callable core genome and one differed by one SNP. The seven isolates from which these genomes derived came from six participants in four households. Three households yielded one genome each and one yielded four, including two detections in the same participant two days apart (Figure 5). The sole *S.* Enteritidis isolate was ST11 and clustered with seven Blantyre environmental isolates from 2019–20 in the local ST11 outlier cluster.^34^ It differed from those isolates by 35–45 recombination-filtered core SNPs and from global epidemic PT4-like reference genomes by at least 459 SNPs (appendix section 3.14, table S19). Of four within-household genomic clusters, three comprised human isolates only and one comprised environmental isolates only. The four-isolate ST313 cluster was the only cluster larger than a pair. Four sequence types occurred in both sources: *S*. Larochelle ST22, *S*. Concord ST694, and *S. enterica* subsp. *salamae* ST3262 and ST3263. The sole within-household human–environment match by sequence type was ST3262, with distinct core-genome MLST profiles.

**Figure 5.**
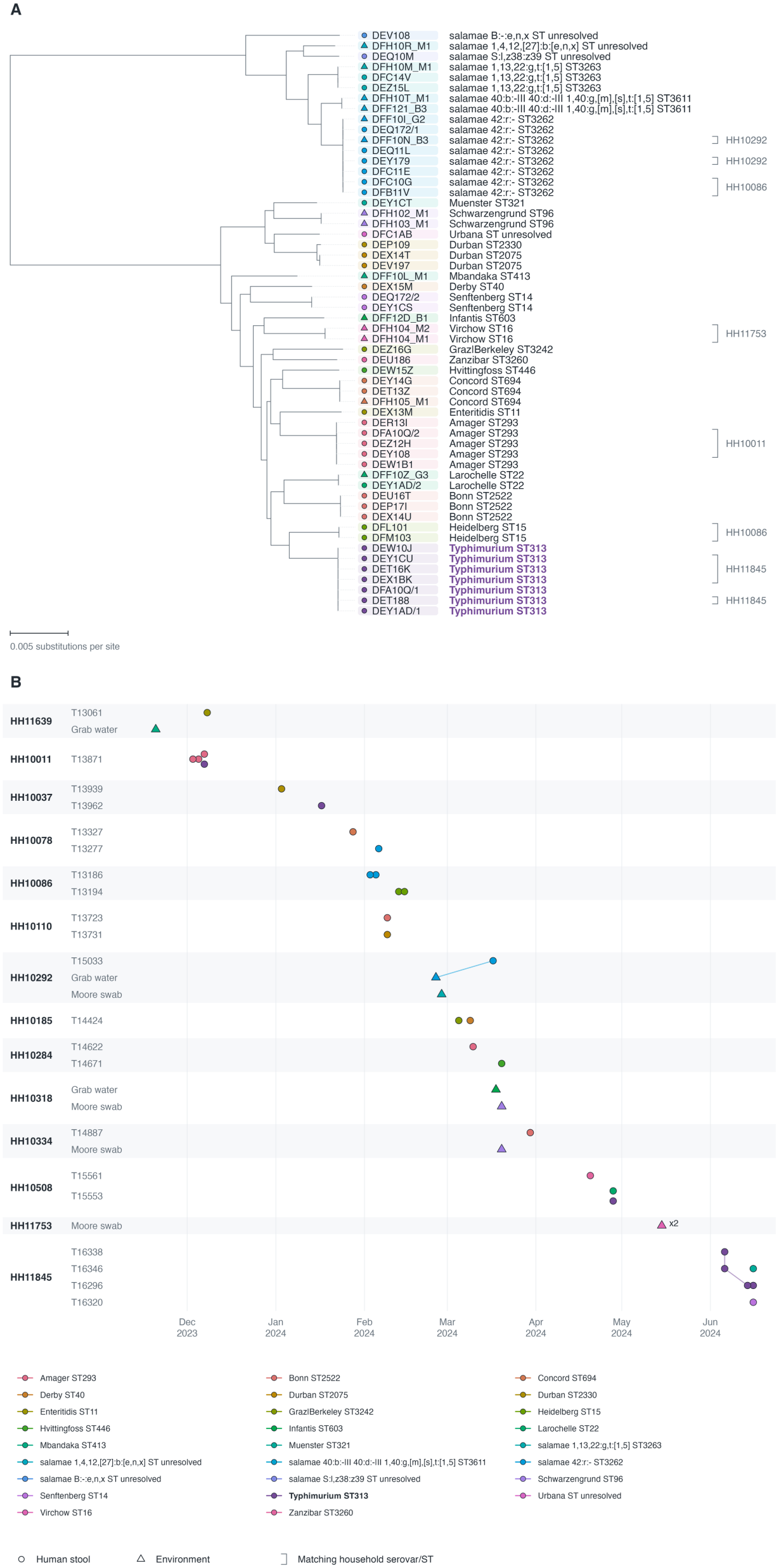
Genomic diversity and household distribution of non-typhoidal Salmonella. (A) Midpoint-rooted phylogeny of 56 genomes from 53 isolates. Branch lengths represent substitutions per site. (B) Household distribution of cultured isolates over time. Colours denote serovar/sequence type; circles indicate human stool and triangles environmental isolates. Brackets and lines link matching serovar/sequence types within households, without implying direct transmission.

### Sensitivity analyses

Across Ct thresholds ≤30 to ≤40, incidence ranged from 8·51 to 18·50 per 1000 person-days and prevalence from 2·37% to 5·50%, while median duration remained 2 days.

The associations with the number of days participants left the house in the week before enrolment and with using piped water to wash utensils remained in the same direction across PCR cycle threshold (Ct) cutoffs. The association with close contact reached statistical significance only at the primary cutoff (Ct ≤37·1) (appendix section 3.13, table S16, figure S14).

Sixteen participants had at least two completed episodes, compared with 19·5 expected under the Poisson model (one-sided simulation p=0·83, appendix section 3.6).

With priors favouring less frequent acquisition and longer infection, mean duration of latent infection was 2·62 days (95% CrI 2·15–3·39, appendix section 3.12.1).

## Discussion

We found frequent, brief, asymptomatic pan-*Salmonella* detection with strong household dependence. PCR-defined eNTS was detected in almost half of participants. Disparate models converged on eNTS durations of only 2–3 days. The hazard of eNTS acquisition increased with the number of days on which participants left the house and, independently, with the number of close contacts they reported. Conversely, use of piped water to wash utensils and better hand hygiene were associated with lower hazards. Each additional latently infected household co-resident increased modelled acquisition odds 2·39-fold. Children aged <5 years had no greater eNTS incidence than participants aged 5 years or older, despite bearing the greatest iNTS disease burden. WGS placed invasive-associated ST313 within this enteric milieu. These findings expose a previously undescribed rapid, quiescent, high-traffic NTS ecology. This pattern is consistent with community seeding and household amplification.

In Kenya, Kering and colleagues detected asymptomatic NTS in 8/241 household contacts of diarrhoeal or iNTS cases and nearby controls. Though the sampling regimens used were less intensive, participants were stool culture positive just once, in keeping with our findings.^25^ Multi-country surveillance studies found similar NTS detection in children with and without diarrhoea.^36,37^ In our cohort, only three of 266 PCR-positive stools were Bristol types 6–7, and none of the culture-positive stools were, showing that viable NTS was shed in the absence of diarrhoeal stool form. Frequent, brief episodes could collectively sustain community exposure, even if people without diarrhoea transmit less per day than symptomatic cases. This provides a plausible route for repeated introduction into households, where we observed higher acquisition odds as the number of infected co-residents increased.

The household emerged as a significant amplification unit, with acquisition rising with household infection burden. Although these time-dependent associations are consistent with household transmission, they cannot distinguish direct person-to-person spread from shared environmental exposures or simultaneous acquisition outside the home. Households are not closed systems – the salmonellae must first be introduced. Leaving the house was associated with acquisition across models, and close contact with first events only. Both findings are consistent with community exposure seeding households.

Our findings converge on a coherent pathway linking domestic water use to eNTS acquisition. In Malawi, pit-latrine seepage contaminates groundwater drawn from boreholes, while households appear to reserve safer water for drinking and use less safe sources for domestic tasks - this practice has previously been associated with typhoid fever in Blantyre.^24,38,39^ These findings implicate infrastructure, behaviour, environmental contamination, and prospective human acquisition.

The absence of excess eNTS among children aged <5 years contrasts sharply with their high burden of invasive disease.^2^ While this study was not powered to establish differential age incidence, the lower point estimate in this age group, robust to Ct threshold sensitivity analyses, is strong evidence of a disconnect between enteric exposure and iNTS incidence. Vaccine-site surveillance should track enteric NTS exposure alongside invasive disease to identify factors associated with progression to iNTS. A recent preprint reporting a human *S*. Typhimurium challenge study supports prospective measurement of faecal anti-lipopolysaccharide IgA and serum anti-O-antigen IgG, given their respective associations with reduced colonisation and systemic disease.^40^

Alternate-day, whole-household sampling captured events that weekly observation would miss, and described individual trajectories of acquisition and loss. Culture, PCR, WGS, symptoms, environmental sampling, and epidemiological data provided complementary evidence, while episode-based and Bayesian approaches interrogated the same process under different assumptions.^41^

The implications of our findings extend beyond *Salmonella*. Asymptomatic gastrointestinal infection or colonisation is common in pathogens as disparate as *Vibrio cholerae*, antimicrobial-resistant *E. coli* ST131, and *Klebsiella pneumoniae*.^42–44^ Their natural histories may differ, with persistent carriage, rapid clearance, and repeated reacquisition contributing in varying proportions. Yet without sufficiently granular longitudinal sampling, these fundamentally different transmission dynamics may be indistinguishable. Epidemiological fidelity, alongside genomic resolution, is essential to understand the population ecology sustaining transmission and identify opportunities to interrupt it.

Genomic characterisation linked community enteric detections to a lineage associated with invasive disease, though we could not estimate lineage-specific incidence because episodes detected by PCR alone could not be typed. Seven stool-derived *S.* Typhimurium ST313 genomes from six participants in four households clustered within Malawian bloodstream lineage 2 and differed by at most one core SNP. The sole *S.* Enteritidis ST11 isolate clustered with recent river-water isolates from Blantyre.^34^ These findings place an invasive-associated lineage in a community cohort where enteric NTS detection was frequent, brief, and largely asymptomatic.

Several limitations constrain interpretation. Foremost, PCR detection is not synonymous with viable gastrointestinal colonisation. Given the insensitivity of culture, PCR-only detections could reflect low-density shedding, non-viable DNA or background amplification. The temporal clustering of detections within households is, however, difficult to explain by sporadic background amplification alone. Estimated clearance tracks loss of detectable *Salmonella* DNA from stool. Intermittent shedding could therefore mimic clearance followed by reacquisition. The contingency inherent in binary Ct thresholds was particularly apparent for incidence, which varied more than twofold. Median episode duration remained two days throughout.

Single-colony sequencing could overlook within-host diversity, while our HMMs, agnostic to *Salmonella* serovar, cannot distinguish clonal transmission from heterologous exposures. Estimates were informed in part by our priors and could be biased if missingness was related to eNTS status. We could not establish directionality between environmental contamination and human faecal shedding, nor did we assess animal contributions to transmission. Self-reported exposures were subject to recall and reporting error, and residual socioeconomic confounding remains possible. Our fieldwork was timed to overlap the rainy season, when iNTS incidence rises in Blantyre.^45^ If eNTS follows a similar seasonal pattern, our incidence and prevalence estimates could exceed the annual averages for Ndirande.

We must study more than just bloodstream infection to understand the epidemiology of NTS in Africa. The lower hazards of eNTS acquisition associated with piped water for washing utensils and with hand hygiene identify practical measures to evaluate within households. Improving access to safe water and sanitation could also reduce exposure in the wider community. Surveillance and vaccine-site preparation should triangulate eNTS exposure, iNTS disease, and susceptibility to invasion. Future vaccine trials could test whether vaccination alters enteric acquisition, clearance, or shedding duration, and whether it reduces household transmission sufficiently to confer indirect protection. Preventing iNTS will ultimately require reducing enteric exposure while protecting those most susceptible to the rare but devastating transition from gastrointestinal exposure to invasive disease.

## Contributors

PJ designed and led the study, analysed and interpreted the data, and wrote the first draft. MAG, NF, TN, and CJ supervised the study. EC, HD, PP, AC, SG, and JR advised on study design or laboratory methods. SM undertook community engagement and fieldwork. RW developed the electronic case report forms. KC, NS, Chifundo Mkwangwanya, TK, Chipiliro Mhango, and YD undertook laboratory work. EC-O assisted PJ with analysis of genomic data. JJ advised on statistical methods and CJ helped develop the Bayesian models. AL provided feedback at study meetings. JEM advised on the study and reviewed the manuscript. PJ, MAG, CJ, and EC-O (genomics) accessed the data. MAG and CJ directly verified the underlying data. PJ and MAG took joint final responsibility for the decision to submit. All authors reviewed and approved the final manuscript.

## Data Availability

Analysis code is publicly available at https://github.com/PeterJohnston296/TiNTS-study-analysis, with the manuscript submission version archived as release v1.0.0. This repository includes the R-based epidemiological analyses, Bayesian hidden Markov models and Stan code, and the bioinformatics pipeline used for the genomic analyses. Pseudonymised individual-level analytic data sufficient to reproduce the R-based analyses are available through controlled access upon reasonable request.
Study standard operating procedures for field and laboratory procedures, together with informed consent and assent forms, participant information sheets in English and Chichewa, and case record forms, are deposited on Zenodo at https://zenodo.org/records/15690901.
Host-depleted isolate whole-genome sequencing reads and final draft assemblies are deposited in the European Nucleotide Archive under Study PRJEB124629; accession details are provided in the appendix.

https://zenodo.org/records/15690901

https://www.ebi.ac.uk/ena/browser/view/PRJEB124629

## Acknowledgements

This work was primarily funded by the Wellcome Trust, via a Fellowship awarded to PJ through the Liverpool Clinical PhD Programme for Health Priorities in the Global South, ( 227519/Z/23/Z).

Additional funding came from a National Institute for Health and Care Research (NIHR) Global Health Research Professorship awarded to MAG (NIHR300039), using UK international development funding from the UK Government to support global health research. The views expressed in this publication are those of the authors and not necessarily those of the NIHR or the UK Government.

## Data sharing

Analysis code is publicly available at https://github.com/PeterJohnston296/TiNTS-study-analysis, with the manuscript submission version archived as release v1.0.0. This repository includes the R-based epidemiological analyses, Bayesian hidden Markov models and Stan code, and the bioinformatics pipeline used for the genomic analyses. Pseudonymised individual-level analytic data sufficient to reproduce the R-based analyses are available through controlled access upon reasonable request.

Study standard operating procedures for field and laboratory procedures, together with informed consent and assent forms, participant information sheets in English and Chichewa, and case record forms, are deposited on Zenodo at https://zenodo.org/records/15690901.

Host-depleted isolate whole-genome sequencing reads and final draft assemblies are deposited in the European Nucleotide Archive under Study PRJEB124629; accession details are provided in the appendix.

## Declaration of AI use

PJ wrote the original manuscript and used ChatGPT (OpenAI) to suggest editorial revisions, principally to meet the journal’s word limit. PJ also used ChatGPT as a coding assistant for analyses undertaken in R and Stan. All code was reviewed and verified. All authors reviewed the final manuscript and take responsibility for its content.

## References

1. Marchello CS, Fiorino F, Pettini E, et al. Incidence of non-typhoidal Salmonella invasive disease: A systematic review and meta-analysis. Journal of Infection 2021; 83(5): 523–32.

2. Stanaway JD, Parisi A, Sarkar K, et al. The global burden of non-typhoidal salmonella invasive disease: a systematic analysis for the Global Burden of Disease Study 2017. The Lancet Infectious Diseases 2019; 19(12): 1312–24.

3. Shi K, You T. Global trends in typhoid and paratyphoid, and invasive non-typhoidal salmonella, and the burden of antimicrobial resistance: a trend analysis study from 1990 to 2021. Frontiers in medicine 2025; 12: 1588507.

4. He Y, Jia Q, Cai K, et al. The global, regional, and national burden of Invasive Non-typhoidal Salmonella (iNTS): An analysis from the Global Burden of Disease Study 1990– 2021. PLOS Neglected Tropical Diseases 2025; 19(4): e0012960.

5. Marchello CS, Birkhold M, Crump JA, et al. Complications and mortality of non-typhoidal salmonella invasive disease: a global systematic review and meta-analysis. The Lancet Infectious Diseases 2022; 22(5): 692–705.

6. Lee J-S, Hwang Y, MacLennan CA, Jit M, Excler J-L, Kim JH. Estimating the economic burden of invasive non-typhoidal Salmonella infections in low-and middle-income countries. BMJ Global Health 2025; 10(11).

7. Hagedoorn NN, Murthy S, Birkhold M, Marchello CS, Crump JA. Prevalence and distribution of non-typhoidal Salmonella enterica serogroups and serovars isolated from normally sterile sites: A global systematic review. Epidemiology and Infection 2024; 152: e4.

8. Hasso-Agopsowicz M, Hwang A, Hollm-Delgado M-G, et al. Identifying WHO global priority endemic pathogens for vaccine research and development (R&D) using multi-criteria decision analysis (MCDA): an objective of the Immunization Agenda 2030. EBioMedicine 2024; 110.

9. Emary K, Bentsi-Enchill AD, Giersing BK, et al. Landscape analysis of invasive non-typhoidal salmonella (iNTS) disease and iNTS vaccine use case and demand: Report of a WHO expert consultation. Vaccine 2025; 55: 127008.

10. World Health Organization. WHO preferred product characteristics for invasive Non-Typhoidal Salmonella vaccines: World Health Organization; 2025.

11. Wilson CN, Chunga A, Masesa C, et al. Incidence of invasive non-typhoidal Salmonella in Blantyre, Malawi between January 2011-December 2019. Wellcome Open Res 2022; 7: 143.

12. Majowicz SE, Musto J, Scallan E, et al. The global burden of nontyphoidal Salmonella gastroenteritis. Clinical infectious diseases 2010; 50(6): 882–9.

13. Okoro CK, Kingsley RA, Connor TR, et al. Intracontinental spread of human invasive Salmonella Typhimurium pathovariants in sub-Saharan Africa. Nature genetics 2012; 44(11): 1215–21.

14. Pulford CV, Perez-Sepulveda BM, Canals R, et al. Stepwise evolution of Salmonella Typhimurium ST313 causing bloodstream infection in Africa. Nature microbiology 2021; 6(3): 327–38.

15. Feasey NA, Hadfield J, Keddy KH, et al. Distinct Salmonella Enteritidis lineages associated with enterocolitis in high-income settings and invasive disease in low-income settings. Nature genetics 2016; 48(10): 1211–7.

16. Feasey NA, Dougan G, Kingsley RA, Heyderman RS, Gordon MA. Invasive non-typhoidal salmonella disease: an emerging and neglected tropical disease in Africa. The Lancet 2012; 379(9835): 2489–99.

17. Chirwa EB, Dale H, Gordon MA, Ashton PM. What is the source of infections causing invasive nontyphoidal Salmonella disease? Open forum infectious diseases 2023; 10(3): ofad086.

18. Carroll LM, Pierneef R, Mathole M, Matle I. Genomic characterization of endemic and ecdemic non-typhoidal Salmonella enterica lineages circulating among animals and animal products in South Africa. Frontiers in microbiology 2021; 12: 748611.

19. Crump JA, Thomas KM, Benschop J, et al. Investigating the meat pathway as a source of human nontyphoidal Salmonella bloodstream infections and diarrhea in East Africa. Clinical Infectious Diseases 2021; 73(7): e1570–e8.

20. Dione MM, Ikumapayi UN, Saha D, et al. Clonal differences between non-typhoidal Salmonella (NTS) recovered from children and animals living in close contact in the Gambia. PLoS neglected tropical diseases 2011; 5(5): e1148.

21. Koolman L, Prakash R, Diness Y, et al. Case-control investigation of invasive Salmonella disease in Malawi reveals no evidence of environmental or animal transmission of invasive strains, and supports human to human transmission. PLoS neglected tropical diseases 2022; 16(12): e0010982.

22. Wheeler NE, Gardner PP, Barquist L. Machine learning identifies signatures of host adaptation in the bacterial pathogen Salmonella enterica. PLoS genetics 2018; 14(5): e1007333.

23. Post AS, Diallo SN, Guiraud I, et al. Supporting evidence for a human reservoir of invasive non-Typhoidal Salmonella from household samples in Burkina Faso. PLoS neglected tropical diseases 2019; 13(10): e0007782.

24. Gauld JS, Olgemoeller F, Nkhata R, et al. Domestic River Water Use and Risk of Typhoid Fever: Results From a Case-control Study in Blantyre, Malawi. Clin Infect Dis 2020; 70(7): 1278–84.

25. Kering K, Njaanake K, Wairimu C, et al. Shedding of nontyphoidal Salmonella by asymptomatic convalescing children under 5 years as a risk factor for invasive disease in Mukuru informal settlement in Nairobi, Kenya. Journal of Clinical Microbiology 2024; 62(11): e00750–24.

26. National Statistical Office (Malawi). 2018 Malawi Population and Housing Census: Main Report. Zomba: National Statistical Office, 2019.

27. Johnston PI, Chizani K, Chirwa E, et al. Transmission dynamics for invasive Non-Typhoidal S almonella serovars (TiNTS): protocol for a household study of transmission and immune response to non-typhoidal Salmonella in Malawi. Wellcome Open Research 2025; 10: 581.

28. Rigby J, Elmerhebi E, Diness Y, et al. Optimized methods for detecting Salmonella Typhi in the environment using validated field sampling, culture and confirmatory molecular approaches. Journal of applied microbiology 2022; 132(2): 1503–17.

29. Chirambo AC, Nyirenda TS, Jambo N, et al. Performance of molecular methods for the detection of Salmonella in human stool specimens. Wellcome open research 2021; 5: 237.

30. Simon N, Friedman JH, Hastie T, Tibshirani R. Regularization paths for Cox’s proportional hazards model via coordinate descent. Journal of statistical software 2011; 39: 1–13.

31. Stan Development Team. Stan Reference Manual. 2.37.0 ed; 2025.

32. Vehtari A, Gelman A, Gabry J. Practical Bayesian model evaluation using leave-one-out cross-validation and WAIC. Statistics and computing 2017; 27(5): 1413–32.

33. Zou H, Hastie T. Regularization and variable selection via the elastic net. Journal of the Royal Statistical Society Series B: Statistical Methodology 2005; 67(2): 301–20.

34. Rigby J, Wilson CN, Zuza A, et al. Diversity of Salmonella enterica isolates from urban river and sewage water in Blantyre, Malawi. PLoS neglected tropical diseases 2025; 19(9): e0012413.

35. Jia C, Zhou H, Cao Q, et al. Distinct genomic trajectory among invasive Salmonella Typhimurium ST313 infections. Nature Communications 2026.

36. Kasumba IN, Powell H, Omore R, et al. Prevalence of Salmonella in Stool During the Vaccine Impact on Diarrhea in Africa (VIDA) Study, 2015–2018. Clinical Infectious Diseases 2023; 76(Supplement_1): S87–S96.

37. Kasumba IN, Pulford CV, Perez-Sepulveda BM, et al. Characteristics of Salmonella recovered from stools of children enrolled in the global enteric multicenter study. Clinical Infectious Diseases 2021; 73(4): 631–41.

38. Hinton RG, Kalin RM, Kanjaye MB, Mleta P, Macleod CJ, Troldborg M. Spatial model of groundwater contamination risks from pit-latrines in a low-income country. Water Research 2024; 267: 122734.

39. Rusca M, Alda-Vidal C, Hordijk M, Kral N. Bathing without water, and other stories of everyday hygiene practices and risk perception in urban low-income areas: The case of Lilongwe, Malawi. Environment and Urbanization 2017; 29(2): 533–50.

40. Smith C, Rydlova A, Varro R, et al. Safety and pathovariant-independent susceptibility in a Salmonella Typhimurium controlled human infection model: a phase 1, randomised, double-blind, dose-escalation study. medRxiv 2026: 2026.07.23.26358774.

41. Perez RL, Chung The H, Vignesvaran K, et al. Transmission dynamics of Escherichia coli sequence type 131 in households—a one health prospective cohort study. Nature Communications 2025; 16(1): 8455.

42. Hegde ST, Khan AI, Perez-Saez J, et al. Clinical surveillance systems obscure the true cholera infection burden in an endemic region. Nature Medicine 2024; 30(3): 888–95.

43. Musicha P, Beale MA, Cocker D, et al. Transmission of extended spectrum β-lactamase-producing Escherichia coli and antimicrobial resistance gene flow across One Health compartments in eastern Africa: a whole-genome sequence analysis from a prospective cohort study. The Lancet Microbe 2026; 7(1).

44. Pearse O, Lester R, Zuza AM, et al. Transmission of extended-spectrum β-lactamase-producing Klebsiella pneumoniae in a Malawian neonatal unit: a clinical and genomic analysis of a prospective cohort study. The Lancet Microbe 2026.

45. Thindwa D, Chipeta MG, Henrion MY, Gordon MA. Distinct climate influences on the risk of typhoid compared to invasive non-typhoid Salmonella disease in Blantyre, Malawi. Scientific reports 2019; 9(1): 20

