## Supplementary appendix for "Frequent asymptomatic carriage and household transmission of non-typhoidal *Salmonella* in urban Malawi: a prospective longitudinal cohort and modelling study"

* Corresponding author: Peter I. Johnston, peter.johnston@liverpool.ac.uk

### Table of Contents

**1: Evidence before this study ... 7**

- *1.1 Overview ... 7*
- *1.2 Search strategy and results ... 8*

**2: Supplementary methods ... 32**

- *2.1 Study design and setting ... 32*
  - 2.1.1 Recruitment and sampling ... 36
- *2.2 Laboratory methods ... 38*
- *2.3 Derivation of the primary PCR Ct threshold ... 39*
- *2.4 Episode construction ... 40*
- *2.5 Incidence, prevalence and duration calculations ... 43*
- *2.6 Poisson sensitivity analysis of recurrent episodes ... 44*
- *2.7 Epidemiological variables ... 44*
  - 2.7.1 Household structure ... 45
  - 2.7.2 Asset ownership ... 45
- *2.8 Principal component analysis of household wealth ... 45*
- *2.9 Selection of candidate epidemiological variables ... 46*
  - 2.9.1 Expert panel assessment ... 46
  - 2.9.2 Elastic net variable selection ... 47
- *2.10 Epidemiological association analyses ... 47*
  - 2.10.1 First-event analysis ... 47
  - 2.10.2 Recurrent-event analysis ... 48
- *2.11 Hidden Markov modelling ... 48*
  - 2.11.1 Model A ... 49
  - 2.11.2 Model B ... 52
  - 2.11.3 Model comparison and validation ... 54
- *2.12 Ct-threshold sensitivity analyses ... 54*

*2.13 Statistical software and methods* ... *54*

*2.14 Whole-genome sequencing and genomic analysis* ... *55*

- 2.14.1 Sequencing dataset and analytic structure ... 55
- 2.14.2 Bioinformatic tools used and versions ... 55
- 2.14.3 Read processing and human-read depletion ... 56
- 2.14.4 Read-based organism identification ... 56
- 2.14.5 Coverage normalisation, assembly and genome-quality assessment ... 57
- 2.14.6 *Salmonella*-specific rescue of mixed libraries ... 57
- 2.14.7 Serovar, sequence type and antimicrobial-resistance annotation ... 58
- 2.14.8 Reconciliation of independently sequenced representations ... **Error! Bookmark not defined.**
- 2.14.9 Final broad phylogeny ... 59
- 2.14.10 Household lineage-sharing analysis ... 59
- 2.14.11 Fine-scale ST313 analysis within TiNTS ... 60
- 2.14.12 ST313 bloodstream-lineage context ... 60
- 2.14.13 Enteritidis ST11 local and clade context ... 61
- 2.14.14 Reproducibility and provenance ... 61

**3: Supplementary results ... 62**

*3.1 Recruitment, follow-up and sampling completeness* ... *62*

*3.2 PCR positivity* ... *63*

*3.3 Derivation of the primary PCR Ct threshold* ... *63*

*3.4 PCR-detected carriage episodes* ... *66*

*3.5 Incidence, prevalence and duration* ... *66*

*3.6 Poisson sensitivity analysis of recurrent episodes* ... *67*

*3.7 Household structure* ... *67*

*3.8 Asset ownership* ... *67*

*3.9 Household wealth* ... *69*

*3.10 Selection of candidate variables* ... *72*

- 3.10.1 Expert panel assessment ... 72
- 3.10.2 Elastic net variable selection ... 75

*3.11 Epidemiological association analyses* ... *76*

- 3.11.1 First-event analysis ... 76
- 3.11.2 Recurrent-event analysis ... 78
- 3.11.3 Univariable / multivariable screening ... 79

- *3.12 Hidden Markov modelling* ... *84*
  - 3.12.1 Model A ... 84
  - 3.12.2 Model B ... 86
  - 3.12.3 Model comparison and validation ... 87
- *3.13 Ct-threshold sensitivity analyses* ... *92*
- *3.14 genomic identification, diversity and lineage context* ... *95*
  - 3.14.1 Organism identification and genome rescue ... 95
  - 3.14.2 Final high-quality genomic set ... 95
  - 3.14.3 Repeated household lineages ... 96
  - 3.14.4 ST313 diversity within TiNTS ... 96
  - 3.14.5 ST313 relationship to Malawian bloodstream isolates ... 97
  - 3.14.6 Enteritidis ST11 local context ... 97

**4: Data, code and SOP availability ... 109**

- *4.1 SOP availability* ... *109*
- *4.2 Analytic code availability* ... *109*
- *4.3 Data availability* ... *109*

**5: Supplementary references ... 110**

### Table of supplementary figures

### Table of supplementary tables

**Table S 1 Search strategy for pre-existing NTS transmission evidence ... 8**

**Table S 2 Line-list of the 156 articles identified through PubMed search, and their salience. ... 12**

**Table S 3 Prior distributions and posterior estimates for Model A ... 49**

**Table S 4 Prior distributions and posterior estimates for Model B ... 49**

**Table S 5 Bioinformatic package versions used in analysis pipeline ... 56**

**Table S 6. QC metrics applied to Salmonella genomes. ... 57**

**Table S 7 Isolates with discordant high quality assemblies ... 58**

**Table S 8 Variables retained from CRFA after expert panel discussion ... 72**

**Table S 9 Variables retained from CRF B after expert panel discussion ... 73**

**Table S 10 Variables retained as indicative of socioeconomic status / wealth after expert panel discussion ... 75**

**Table S 11 Elastic net variable selection outputs ... 76**

**Table S 12 Outputs of first-event eNTS Cox proportional hazards model, using all variables retained from elastic net selection step and the prespecified confounding variables. ... 77**

**Table S 13 Outputs of recurrent-event eNTS Cox proportional hazards (Andersen-Gill) model, using all variables retained from elastic net selection step and the prespecified confounding variables. ... 79**

**Table S 14 Model outputs for the univariable Cox models ... 81**

**Table S 15 The posterior estimates for key parameters generated by model A ... 85**

**Table S 16 Sensitivity of estimated eNTS burden, episode duration, and epidemiologic associations to alternative Ct thresholds. ... 93**

**Table S 17 How genome traversed the workflow ... 95**

**Table S 18 Repeatedley detected serovar/ST combinations ... 96**

**Table S 19 Recombination filtered SNP distances between study S Enteritidis isolates and representative genomes. ... 97**

**Table S 20 TiNTS isolate sequencing libraries, genomic characterisation, and European Nucleotide Archive accessions ... 99**

**Table S 21 Public genomic comparators used in ST313 and S. Enteritidis ST11 contextual analyses ... 106**

### 1: Evidence before this study

#### 1.1 Overview

We searched PubMed from database inception to Aug 26, 2026, without language restrictions, using two strategies. The first identified studies of household *Salmonella* carriage and epidemiology; the second identified longitudinal or repeated-sampling studies relevant to asymptomatic NTS carriage, acquisition, persistence, clearance, recurrence, or shedding. We additionally reviewed reference lists of key studies and relevant reviews. The searches returned 83 and 82 records, respectively; after deduplication, this resulted in 156 unique records. Fourteen records were retained as directly relevant or important contextual evidence, including eight primary studies that most closely addressed the study question.

These studies provided a mounting body of evidence that humans represent an important, or indeed predominant, reservoir of NTS bacteria in iNTS endemic settings. In Kenya, Burkina Faso, and Malawi, NTS was recovered from asymptomatic household contacts of children with invasive disease, and isolates were sometimes indistinguishable or closely related to the corresponding bloodstream isolate; comparable invasive strains were rarely recovered from animals or household environments.[1-3] Similar carriage of invasive-associated NTS was subsequently demonstrated among household contacts in DR Congo.[4] Invasive-associated strains were also recovered from healthy people sampled directly from an endemic community, supporting the idea of silent asymptomatic circulation outside recognised disease.[5]

Follow-up after symptomatic NTS disease showed that shedding could be intermittent and persist for months, but began with symptomatic cases and after treatment.[6] A prospective community cohort estimated incident NTS detection, but sampled participants months apart.[7] A prospective Malawian whole-household study demonstrated *Salmonella* circulation across humans, animals, and the environment, but observed households only three times over approximately six months.[8] Thus, there remained a large, unquantified burden of transmission that no study had sought to characterise directly and in sufficiently granular fashion.

#### 1.2 Search strategy and results

The search strategy is reproduced in Table S 1.

Table S 2 provides a line-list of studies identified through the search, and records their salience with respect to the current study.

***Table S 1 Search strategy for pre-existing NTS transmission evidence***

| | |
|---|---|
| Research in Context — PubMed search audit | |
| Database | PubMed |
| Search date | 26 August 2026 |
| Coverage | Database inception to 26 August 2026 |
| Language restriction | None |
| Search 1 yield | 83 |
| Search 2 yield | 82 |
| Overlap | 9 |
| Unique records | 156 |
| Search 1 | Household Salmonella ecology / human carriage |
| Exact Search 1 query | (<br>Salmonella[Title/Abstract]<br>AND<br>(<br>household*[Title/Abstract]<br>OR "household contact"[Title/Abstract]<br>OR "household contacts"[Title/Abstract]<br>OR famil*[Title/Abstract]<br>)<br>AND<br>(<br>asymptom*[Title/Abstract]<br>OR carri*[Title/Abstract]<br>OR shed*[Title/Abstract]<br>OR stool[Title/Abstract]<br>OR stools[Title/Abstract]<br>OR feces[Title/Abstract]<br>OR fecal[Title/Abstract]<br>OR faecal[Title/Abstract]<br>)<br>AND<br>(<br>"Africa South of the Sahara"[MeSH Terms]<br>OR Africa*[Title/Abstract]<br>OR Malawi[Title/Abstract]<br>OR Kenya[Title/Abstract]<br>OR "Burkina Faso"[Title/Abstract]<br>OR Congo[Title/Abstract]<br>OR Uganda[Title/Abstract] |

| | |
| --- | --- |
| | OR Tanzania[Title/Abstract]<br>OR Zambia[Title/Abstract]<br>OR Mozambique[Title/Abstract]<br>OR Gambia[Title/Abstract]<br>OR Senegal[Title/Abstract]<br>OR Ghana[Title/Abstract]<br>OR Nigeria[Title/Abstract]<br>OR Ethiopia[Title/Abstract]<br>OR Niger[Title/Abstract]<br>)<br>)<br>AND<br>("1900/01/01"[Date - Publication] : "2026/08/26"[Date - Publication]) |
| Search 2 | Asymptomatic NTS natural history / duration / recurrence |

| | |
|---|---|
| Exact Search 2 query | (<br> (<br> "nontyphoidal salmonella"[Title/Abstract]<br> OR "non-typhoidal salmonella"[Title/Abstract]<br> OR "non typhoidal salmonella"[Title/Abstract]<br> OR (<br> Salmonella[Title/Abstract]<br> AND<br> (<br> Typhimurium[Title/Abstract]<br> OR Enteritidis[Title/Abstract]<br> )<br> )<br> )<br> AND<br> (<br> asymptom*[Title/Abstract]<br> OR carri*[Title/Abstract]<br> OR shed*[Title/Abstract]<br> OR stool[Title/Abstract]<br> OR stools[Title/Abstract]<br> OR fecal[Title/Abstract]<br> OR faecal[Title/Abstract]<br> )<br> AND<br> (<br> longitudinal[Title/Abstract]<br> OR prospective[Title/Abstract]<br> OR follow*[Title/Abstract]<br> OR repeat*[Title/Abstract]<br> OR serial[Title/Abstract]<br> OR duration[Title/Abstract]<br> OR persistence[Title/Abstract]<br> OR clearance[Title/Abstract]<br> OR recurrent[Title/Abstract]<br> OR recurrence[Title/Abstract]<br> OR reacqui*[Title/Abstract]<br> )<br> AND<br> (<br> "Africa South of the Sahara"[MeSH Terms]<br> OR Africa*[Title/Abstract]<br> OR Malawi[Title/Abstract]<br> OR Kenya[Title/Abstract]<br> OR "Burkina Faso"[Title/Abstract]<br> OR Congo[Title/Abstract]<br> OR Uganda[Title/Abstract]<br> OR Tanzania[Title/Abstract]<br> OR Zambia[Title/Abstract]<br> OR Mozambique[Title/Abstract]<br> OR Gambia[Title/Abstract]<br> OR Senegal[Title/Abstract]<br> OR Ghana[Title/Abstract]<br> OR Nigeria[Title/Abstract] |

| | |
| --- | --- |
|  | OR Ethiopia[Title/Abstract]<br> OR Niger[Title/Abstract]<br> OR Mali[Title/Abstract]<br> )<br>)<br>AND<br>("1900/01/01"[Date - Publication] : "2026/08/26"[Date - Publication]) |

***Table S 2 Line-list of the 156 articles identified through PubMed search, and their salience.***

| PMID | Citation | DOI | Screening decision | Sampling/recruitment summary | What prior evidence established | Why TiNTS remained different |
| --- | --- | --- | --- | --- | --- | --- |
| 36910696 | Open Forum Infect Dis. 2023 Feb 20;10(3):ofad086. doi: 10.1093/ofid/ofad086. eCollection 2023 Mar. | 10.1093/ofid/ofad086 | Context | Review | Synthesised evidence on sources of iNTS infections. | Not primary evidence. |
| 38167625 | Am J Trop Med Hyg. 2024 Jan 2;110(2):346-355. doi: 10.4269/ajtmh.23-0134. Print 2024 Feb 7. | 10.4269/ajtmh.23-0134 | Not relevant | | | |
| 40696437 | Microbiome. 2025 Jul 22;13(1):168. doi: 10.1186/s40168-025-02125-7. | 10.1186/s40168-025-02125-7 | Not relevant | | | |
| 36582464 | Vet Med Int. 2022 Dec 20;2022:8625636. doi: 10.1155/2022/8625636. eCollection 2022. | 10.1155/2022/8625636 | Not relevant | | | |
| 27454254 | BMC Genomics. 2016 Jul 20;17 Suppl 6(Suppl 6):487. doi: 10.1186/s12864-016-2858-0. | 10.1186/s12864-016-2858-0 | Not relevant | | | |
| 36867920 | Poult Sci. 2023 Apr;102(4):102558. doi: 10.1016/j.psj.2023.102558. Epub 2023 Feb 3. | 10.1016/j.psj.2023.102558 | Not relevant | | | |
| 38881628 | Environ Sci Technol Lett. 2020;7(12):889-895. doi: 10.1021/acs.estlett.0c00610. | 10.1021/acs.estlett.0c00610 | Not relevant | | | |
| 39211934 | One Health. 2024 Jul 11;19:100848. doi: 10.1016/j.onehlt.2024.100848. eCollection 2024 Dec. | 10.1016/j.onehlt.2024.100848 | Not relevant | | | |

| | | | | | | |
|---|---|---|---|---|---|---|
| 41224788 | Nat Commun. 2025 Nov 12;16(1):9703. doi: 10.1038/s41467-025-65266-1. | 10.1038/s41467-025-65266-1 | Relevant | Prospective whole-household sampling at three visits over about 6 months | Demonstrated longitudinal Salmonella circulation across humans, animals, and household environments. | Closest predecessor, but sampling was far too sparse to resolve events lasting days. |
| 40293991 | PLoS One. 2025 Apr 28;20(4):e0321760. doi: 10.1371/journal.pone.0321760. eCollection 2025. | 10.1371/journal.pone.0321760 | Not relevant | | | |
| 34092264 | One Health Outlook. 2021 Jun 7;3(1):10. doi: 10.1186/s42522-021-00042-x. | 10.1186/s42522-021-00042-x | Not relevant | | | |
| 40050801 | BMC Vet Res. 2025 Mar 7;21(1):150. doi: 10.1186/s12917-025-04548-8. | 10.1186/s12917-025-04548-8 | Not relevant | | | |
| 39445835 | J Clin Microbiol. 2024 Nov 13;62(11):e0075024. doi: 10.1128/jcm.00750-24. Epub 2024 Oct 24. | 10.1128/jcm.00750-24 | Relevant | Repeated follow-up after symptomatic culture-positive NTS disease | Showed that convalescent NTS shedding can persist and be intermittent. | Longitudinal but begins after symptomatic disease; not natural incident asymptomatic acquisition. |
| 35211451 | Front Public Health. 2022 Feb 8;9:772892. doi: 10.3389/fpubh.2021.772892. eCollection 2021. | 10.3389/fpubh.2021.772892 | Not relevant | | | |

| | | | | | | |
|---|---|---|---|---|---|---|
| 26213950 | Int J Environ Res Public Health. 2015 Jul 23;12(8):8619-30. doi: 10.3390/ijerph120808619. | 10.3390/ijerph120808619 | Not relevant | | | |
| 36209065 | BMC Microbiol. 2022 Oct 8;22(1):243. doi: 10.1186/s12866-022-02654-3. | 10.1186/s12866-022-02654-3 | Not relevant | | | |
| 36508466 | PLoS Negl Trop Dis. 2022 Dec 12;16(12):e0010982. doi: 10.1371/journal.pntd.0010982. eCollection 2022 Dec. | 10.1371/journal.pntd.0010982 | Relevant | Index and matched-control households; short consecutive-stool window | Close genomic matches between some iNTS cases and healthy household members; little evidence for animal/environmental transmission of invasive strains. | Index-case anchored; not prospective observation of unselected households. |
| 39606745 | Front Cell Infect Microbiol. 2024 Nov 13;14:1468866. doi: 10.3389/fcimb.2024.1468866. eCollection 2024. | 10.3389/fcimb.2024.1468866 | Not relevant | | | |
| 38235427 | Front Microbiol. 2024 Jan 3;14:1277019. doi: 10.3389/fmicb.2023.1277019. eCollection 2023. | 10.3389/fmicb.2023.1277019 | Not relevant | | | |
| 28526020 | BMC Vet Res. 2017 May 19;13(1):134. doi: 10.1186/s12917-017-1055-y. | 10.1186/s12917-017-1055-y | Not relevant | | | |
| 35033077 | BMC Vet Res. 2022 Jan 15;18(1):37. doi: 10.1186/s12917-021-03135-x. | 10.1186/s12917-021-03135-x | Not relevant | | | |

| | | | | | | |
|---|---|---|---|---|---|---|
| 37901802 | Front Microbiol. 2023 Oct 12;14:1241961. doi: 10.3389/fmicb.2023.1241961. eCollection 2023. | 10.3389/fmicb.2023.1241961 | Relevant | Three consecutive stools from household members of children with Salmonella bloodstream infection | Demonstrated intestinal carriage of invasive-associated NTS among household members. | Improved carriage detection but did not resolve acquisition and clearance over weeks. |
| 30642404 | BMC Res Notes. 2019 Jan 14;12(1):22. doi: 10.1186/s13104-019-4068-8. | 10.1186/s13104-019-4068-8 | Not relevant | | | |
| 37903436 | Am J Trop Med Hyg. 2023 Oct 30;109(6):1223-1232. doi: 10.4269/ajtmh.22-0618. Print 2023 Dec 6. | 10.4269/ajtmh.22-0618 | Not relevant | | | |
| 39319013 | Int J Clin Microbiol. 2024;1(2):23-36. doi: 10.14302/issn.2690-4721.ijcm-24-5030. Epub 2024 Apr 24. | 10.14302/issn.2690-4721.ijcm-24-5030 | Not relevant | | | |
| 26933022 | Clin Infect Dis. 2016 Mar 15;62 Suppl 1(Suppl 1):S50-5. doi: 10.1093/cid/civ789. | 10.1093/cid/civ789 | Context | Random-household community stool survey | Estimated community prevalence of Salmonella excretion. | Single cross-sectional observation. |
| 39183741 | Wellcome Open Res. 2024 Aug 21;8:27. doi: 10.12688/wellcomeopenres.18054.2. eCollection 2023. | 10.12688/wellcomeopenres.18054.2 | Not relevant | | | |

| | | | | | | |
|---|---|---|---|---|---|---|
| 38486784 | Heliyon. 2024 Mar 2;10(5):e27271. doi: 10.1016/j.heliyon.2024.e27271. eCollection 2024 Mar 15. | 10.1016/j.heliyon.2024.e27271 | Not relevant | | | |
| 38075852 | Front Microbiol. 2023 Nov 24;14:1282894. doi: 10.3389/fmicb.2023.1282894. eCollection 2023. | 10.3389/fmicb.2023.1282894 | Relevant | Three successive stools from a healthy community over a few days | Healthy carriers harboured invasive-associated NTS genetically similar to bloodstream isolates. | Designed to detect carriage, not follow acquisition, clearance, recurrence, or household clustering over time. |
| 10920518 | Aten Primaria. 2000 May 31;25(9):634-8. doi: 10.1016/s0212-6567(00)78585-4. | 10.1016/s0212-6567(00)78585-4 | Not relevant | | | |
| 38883710 | medRxiv [Preprint]. 2024 Jun 4:2024.06.03.24308409. doi: 10.1101/2024.06.03.24308409. | 10.1101/2024.06.03.24308409 | Not relevant | | | |
| 23478862 | Pediatrics. 2013 Apr;131(4):724-31. doi: 10.1542/peds.2012-2031. Epub 2013 Mar 11. | 10.1542/peds.2012-2031 | Not relevant | | | |
| 35949064 | Phytochem Anal. 2022 Dec;33(8):1177-1189. doi: 10.1002/pca.3167. Epub 2022 Aug 10. | 10.1002/pca.3167 | Not relevant | | | |
| 3262554 | Geogr Med. 1988;18:171-4. | | Not relevant | | | |

| | | | | | | |
|---|---|---|---|---|---|---|
| 41185061 | Microbiome. 2025 Nov 3;13(1):225. doi: 10.1186/s40168-025-02203-w. | 10.1186/s40168-025-02203-w | Not relevant | | | |
| 36945069 | BMC Nutr. 2023 Mar 21;9(1):54. doi: 10.1186/s40795-023-00701-4. | 10.1186/s40795-023-00701-4 | Not relevant | | | |
| 32968683 | AIMS Public Health. 2020 Aug 6;7(3):634-649. doi: 10.3934/publichealth.2020050. eCollection 2020. | 10.3934/publichealth.2020050 | Not relevant | | | |
| 33613909 | Iran J Microbiol. 2020 Dec;12(6):547-555. doi: 10.18502/ijm.v12i6.5029. | 10.18502/ijm.v12i6.5029 | Not relevant | | | |
| 39338989 | Pathogens. 2024 Sep 14;13(9):798. doi: 10.3390/pathogens13090798. | 10.3390/pathogens13090798 | Not relevant | | | |
| 31665779 | Clin Infect Dis. 2019 Oct 30;69(Suppl 6):S422-S434. doi: 10.1093/cid/ciz715. | 10.1093/cid/ciz715 | Not relevant | | | |
| 3833829 | Int J Zoonoses. 1985 Sep;12(3):228-32. | | Not relevant | | | |
| 33525327 | Nutrients. 2021 Jan 28;13(2):392. doi: 10.3390/nu13020392. | 10.3390/nu13020392 | Not relevant | | | |
| 31609964 | PLoS Negl Trop Dis. 2019 Oct 14;13(10):e0007782. doi: 10.1371/journal.pntd.0007782. eCollection 2019 Oct. | 10.1371/journal.pntd.0007782 | Relevant | Household sampling after bloodstream-confirmed index case | Genetically related invasive-associated NTS in asymptomatic household | Index-case dependent and essentially cross- |

| | | | | | | |
|---|---|---|---|---|---|---|
| | | | | | contacts supported a human reservoir. | sectional in time. |
| 40434987 | PLoS One. 2025 May 28;20(5):e0321879. doi: 10.1371/journal.pone.0321879. eCollection 2025. | 10.1371/journal.pone.0321879 | Not relevant | | | |
| 21803770 | J Antimicrob Chemother. 2011 Oct;66(10):2271-6. doi: 10.1093/jac/dkr307. Epub 2011 Jul 29. | 10.1093/jac/dkr307 | Not relevant | | | |
| 39949373 | Biomed Res Int. 2025 Feb 1;2025:1717780. doi: 10.1155/bmri/1717780. eCollection 2025. | 10.1155/bmri/1717780 | Not relevant | | | |
| 24983990 | PLoS One. 2014 Jul 1;9(7):e101456. doi: 10.1371/journal.pone.0101456. eCollection 2014. | 10.1371/journal.pone.0101456 | Not relevant | | | |
| 6833745 | J Hyg (Lond). 1983 Apr;90(2):199-205. doi: 10.1017/s0022172400028862. | 10.1017/s0022172400028862 | Not relevant | | | |
| 28968393 | PLoS Negl Trop Dis. 2017 Oct 2;11(10):e0005974. doi: 10.1371/journal.pntd.0005974. eCollection 2017 Oct. | 10.1371/journal.pntd.0005974 | Not relevant | | | |
| 41281954 | Wellcome Open Res. 2025 Oct 16;10:581. doi: 10.12688/wellcomeopenres.24663.1. eCollection 2025. | 10.12688/wellcomeopenres.24663.1 | Not relevant | | | |
| 20734698 | Tanzan J Health Res. 2009 Oct;11(4):189-95. doi: | 10.4314/thrb.v11i4.50174 | Not relevant | | | |

| | | | |
|---|---|---|---|
| | 10.4314/thrb.v11i4.50174. | | |
| 21812720 | Avian Pathol. 2011 Aug;40(4):405-9. doi: 10.1080/03079457.2011.588940. | 10.1080/03079457.2011.588940 | Not relevant |
| 28674145 | BMJ Open. 2017 Jul 2;7(6):e016283. doi: 10.1136/bmjopen-2017-016283. | 10.1136/bmjopen-2017-016283 | Not relevant |
| 28784420 | Acta Trop. 2017 Dec;176:144-149. doi: 10.1016/j.actatropica.2017.08.003. Epub 2017 Aug 4. | 10.1016/j.actatropica.2017.08.003 | Not relevant |
| 19273688 | Antimicrob Agents Chemother. 2009 May;53(5):1808-16. doi: 10.1128/AAC.00451-08. Epub 2009 Mar 9. | 10.1128/AAC.00451-08 | Not relevant |
| 34844207 | Am J Trop Med Hyg. 2021 Nov 29;106(2):513-522. doi: 10.4269/ajtmh.21-0550. | 10.4269/ajtmh.21-0550 | Not relevant |
| 29621296 | PLoS One. 2018 Apr 5;13(4):e0194715. doi: 10.1371/journal.pone.0194715. eCollection 2018. | 10.1371/journal.pone.0194715 | Not relevant |
| 29051705 | Environ Health Insights. 2017 Oct 9;11:1178630217735539. doi: 10.1177/1178630217735539. eCollection 2017. | 10.1177/1178630217735539 | Not relevant |

| | | | | | | |
|---|---|---|---|---|---|---|
| 30767004 | Clin Infect Dis. 2019 Feb 15;68(Suppl 1):S10-S15. doi: 10.1093/cid/ciy898. | 10.1093/cid/ciy898 | Not relevant | | | |
| 9142811 | Clin Infect Dis. 1997 May;24(5):998-1000. doi: 10.1093/clinids/24.5.998. | 10.1093/clinids/24.5.998 | Not relevant | | | |
| 41781871 | BMC Microbiol. 2026 Mar 4;26(1):333. doi: 10.1186/s12866-026-04895-y. | 10.1186/s12866-026-04895-y | Not relevant | | | |
| 20233775 | J Antimicrob Chemother. 2010 May;65(5):859-65. doi: 10.1093/jac/dkq068. Epub 2010 Mar 16. | 10.1093/jac/dkq068 | Context | Monthly stools in adopted children and adoptive families | Demonstrated intrafamilial Salmonella transmission with longitudinal family sampling. | Outside an iNTS-endemic African community; carrier children already identified. |
| 24127653 | J Appl Microbiol. 2014 Feb;116(2):447-63. doi: 10.1111/jam.12368. Epub 2013 Nov 5. | 10.1111/jam.12368 | Not relevant | | | |
| 34381554 | Pan Afr Med J. 2021 Apr 29;38:410. doi: 10.11604/pamj.2021.38.410.24687. eCollection 2021. | 10.11604/pamj.2021.38.410.24687 | Not relevant | | | |
| 32552753 | BMC Infect Dis. 2020 Jun 17;20(1):422. doi: 10.1186/s12879-020-05134-z. | 10.1186/s12879-020-05134-z | Not relevant | | | |
| 31236117 | J Environ Public Health. 2019 May 20;2019:5298247. doi: 10.1155/2019/5298247. | 10.1155/2019/5298247 | Not relevant | | | |

| | | | |
|---|---|---|---|
| | eCollection 2019. | | |
| 18210770 | Ann Ig. 2007 Sep-Oct;19(5):395-403. | | Not relevant |
| 9403500 | Microbiol Immunol. 1997;41(10):773-8. doi: 10.1111/j.1348-0421.1997.tb01925.x. | 10.1111/j.1348-0421.1997.tb01925.x | Not relevant |
| 21655353 | PLoS Negl Trop Dis. 2011;5(5):e1148. doi: 10.1371/journal.pntd.0001148. Epub 2011 May 31. | 10.1371/journal.pntd.0001148 | Not relevant |
| 21700557 | Sante. 2011 Jan-Mar;21(1):47-55. doi: 10.1684/san.2011.0238. | 10.1684/san.2011.0238 | Not relevant |
| 843867 | Br Med J. 1977 Mar 12;1(6062):676-9. doi: 10.1136/bmj.1.6062.676. | 10.1136/bmj.1.6062.676 | Not relevant |
| 7487197 | Ann Soc Belg Med Trop. 1995 Jun;75(2):105-14. | | Not relevant |
| 18711992 | Ethiop Med J. 2008 Jan;46(1):71-7. | | Not relevant |
| 22041102 | BMC Res Notes. 2011 Oct 31;4:472. doi: 10.1186/1756-0500-4-472. | 10.1186/1756-0500-4-472 | Not relevant |
| 16117367 | J Health Popul Nutr. 2005 Jun;23(2):150-5. | | Not relevant |

| | | | | | | |
|---|---|---|---|---|---|---|
| 6131221 | Lancet. 1983 Mar 5;1(8323):516-8. doi: 10.1016/s0140-6736(83)92202-x. | 10.1016/s0140-6736(83)92202-x | Not relevant | | | |
| 3240566 | Bull Soc Pathol Exot Filiales. 1988;81(5):806-10. | | Not relevant | | | |
| 23776811 | Int J Appl Basic Med Res. 2012 Jan;2(1):58-62. doi: 10.4103/2229-516X.96811. | 10.4103/2229-516X.96811 | Not relevant | | | |
| 28783751 | PLoS Negl Trop Dis. 2017 Aug 4;11(8):e0005795. doi: 10.1371/journal.pntd.0005795. eCollection 2017 Aug. | 10.1371/journal.pntd.0005795 | Not relevant | | | |
| 3731363 | Bull Soc Pathol Exot Filiales. 1986;79(2):165-71. | | Not relevant | | | |
| 14693473 | Sante. 2003 Jul-Sep;13(3):143-7. | | Not relevant | | | |
| 12892051 | Am J Trop Med Hyg. 2003 Jun;68(6):671-7. | | Not relevant | | | |
| 24388927 | J Environ Manage. 2014 Jan 15;133:258-67. doi: 10.1016/j.jenvman.2013.12.003. Epub 2014 Jan 1. | 10.1016/j.jenvman.2013.12.003 | Not relevant | | | |
| 37274526 | Open Forum Infect Dis. 2023 Jun 2;10(Suppl 1):S32-S37. doi: 10.1093/ofid/ofad020. eCollection 2023 May. | 10.1093/ofid/ofad020 | Context | Review | Authoritative synthesis of iNTS epidemiology and reservoir evidence. | Not primary evidence. |
| 40361223 | Antimicrob Resist Infect Control. 2025 May 13;14(1):46. doi: 10.1186/s13756-025-01561-2. | 10.1186/s13756-025-01561-2 | Not relevant | | | |

| | | | |
|---|---|---|---|
| 38827503 | mLife. 2024 Mar 29;3(1):156-160. doi: 10.1002/mlf2.12117. eCollection 2024 Mar. | 10.1002/mlf2.12117 | Not relevant |
| 15510940 | Trop Doct. 2004 Oct;34(4):198-200. doi: 10.1177/004947550403400404. | 10.1177/004947550403400404 | Not relevant |
| 23152205 | Cochrane Database Syst Rev. 2012 Nov 14;11(11):CD001167. doi: 10.1002/14651858.CD001167.pub2. | 10.1002/14651858.CD001167.pub2 | Not relevant |
| 36131275 | BMC Pediatr. 2022 Sep 21;22(1):557. doi: 10.1186/s12887-022-03614-6. | 10.1186/s12887-022-03614-6 | Not relevant |
| 34880840 | Front Microbiol. 2021 Nov 22;12:764787. doi: 10.3389/fmicb.2021.764787. eCollection 2021. | 10.3389/fmicb.2021.764787 | Not relevant |
| 31710971 | Int J Food Microbiol. 2020 Feb 16;315:108382. doi: 10.1016/j.ijfoodmicro.2019.108382. Epub 2019 Oct 31. | 10.1016/j.ijfoodmicro.2019.108382 | Not relevant |
| 28992919 | Prev Vet Med. 2017 Oct 1;146:143-149. doi: 10.1016/j.prevetmed.2017.08.006. Epub 2017 Aug 12. | 10.1016/j.prevetmed.2017.08.006 | Not relevant |
| 24727511 | J Infect Dev Ctries. 2014 Apr 15;8(4):454-60. doi: 10.3855/jidc.3695. | 10.3855/jidc.3695 | Not relevant |
| 33979845 | Z Gastroenterol. 2021 May;59(5):423-437. doi: 10.1055/a-1404-3344. Epub 2021 May 12. | 10.1055/a-1404-3344 | Not relevant |

| | | | |
|---|---|---|---|
| 38922636 | Expert Rev Anti Infect Ther. 2024 Sep;22(9):761-774. doi: 10.1080/14787210.2024.2368989. Epub 2024 Jun 26. | 10.1080/14787210.2024.2368989 | Not relevant |
| 36067238 | PLoS Negl Trop Dis. 2022 Sep 6;16(9):e0010740. doi: 10.1371/journal.pntd.0010740. eCollection 2022 Sep. | 10.1371/journal.pntd.0010740 | Not relevant |
| 31695452 | Infect Drug Resist. 2019 Oct 24;12:3327-3342. doi: 10.2147/IDR.S217421. eCollection 2019. | 10.2147/IDR.S217421 | Not relevant |
| 38222969 | Int J Microbiol. 2024 Jan 5;2024:5213895. doi: 10.1155/2024/5213895. eCollection 2024. | 10.1155/2024/5213895 | Not relevant |
| 31313525 | Zoonoses Public Health. 2019 Nov;66(7):701-728. doi: 10.1111/zph.12631. Epub 2019 Jul 16. | 10.1111/zph.12631 | Not relevant |
| 29980208 | BMC Vet Res. 2018 Jul 6;14(1):217. doi: 10.1186/s12917-018-1539-4. | 10.1186/s12917-018-1539-4 | Not relevant |
| 24404174 | PLoS One. 2014 Jan 3;9(1):e84566. doi: 10.1371/journal.pone.0084566. eCollection 2014. | 10.1371/journal.pone.0084566 | Not relevant |
| 39565761 | PLoS Negl Trop Dis. 2024 Nov 20;18(11):e0012646. doi: 10.1371/journal.pntd.0012646. eCollection 2024 Nov. | 10.1371/journal.pntd.0012646 | Not relevant |
| 30181247 | mBio. 2018 Sep 4;9(5):e01056-18. doi: 10.1128/mBio.01056-18. | 10.1128/mBio.01056-18 | Not relevant |

| | | | | | | |
|---|---|---|---|---|---|---|
| 16585646 | J Med Microbiol. 2006 May;55(Pt 5):585-591. doi: 10.1099/jmm.0.46375-0. | 10.1099/jmm.0.46375-0 | Relevant | Household investigation after paediatric NTS disease | Related NTS among cases and household contacts supported anthroponotic transmission. | Index-case dependent; did not observe incident asymptomatic acquisition. |
| 366775 | S Afr Med J. 1978 Sep 9;54(11):432-3. | | Not relevant | | | |
| 29187195 | BMC Vet Res. 2017 Nov 29;13(1):365. doi: 10.1186/s12917-017-1291-1. | 10.1186/s12917-017-1291-1 | Not relevant | | | |
| 37736061 | Microbiol Insights. 2023 Sep 19;16:11786361231196527. doi: 10.1177/11786361231196527. eCollection 2023. | 10.1177/11786361231196527 | Not relevant | | | |
| 27247074 | Onderstepoort J Vet Res. 2016 May 26;83(1):a1109. doi: 10.4102/ojvr.v83i1.1109. | 10.4102/ojvr.v83i1.1109 | Not relevant | | | |
| 34589548 | Biomed Res Int. 2021 Sep 18;2021:6177741. doi: 10.1155/2021/6177741. eCollection 2021. | 10.1155/2021/6177741 | Not relevant | | | |
| 40825838 | Sci Rep. 2025 Aug 18;15(1):30252. doi: 10.1038/s41598-025-16297-7. | 10.1038/s41598-025-16297-7 | Not relevant | | | |
| 42475138 | Microb Genom. 2026 Jul;12(7):001788. doi: 10.1099/mgen.0.001788. | 10.1099/mgen.0.001788 | Not relevant | | | |

| | | | |
|---|---|---|---|
| 42118749 | PLoS One. 2026 May 12;21(5):e0349142. doi: 10.1371/journal.pone.0349142. eCollection 2026. | 10.1371/journal.pone.0349142 | Not relevant |
| 35228194 | Pak J Pharm Sci. 2022 Jan;35(1(Supplementary)):323-333. | | Not relevant |
| 31314752 | PLoS Negl Trop Dis. 2019 Jul 17;13(7):e0007539. doi: 10.1371/journal.pntd.0007539. eCollection 2019 Jul. | 10.1371/journal.pntd.0007539 | Not relevant |
| 10669594 | J Mol Biol. 2000 Feb 18;296(2):361-72. doi: 10.1006/jmbi.1999.3434. | 10.1006/jmbi.1999.3434 | Not relevant |
| 22112729 | J Infect Dev Ctries. 2011 Nov 15;5(11):765-75. doi: 10.3855/jidc.1512. | 10.3855/jidc.1512 | Not relevant |
| 17400409 | Vet Microbiol. 2007 Jul 20;123(1-3):122-32. doi: 10.1016/j.vetmic.2007.03.001. Epub 2007 Mar 7. | 10.1016/j.vetmic.2007.03.001 | Not relevant |
| 34749304 | Am J Trop Med Hyg. 2021 Nov 8;106(2):504-512. doi: 10.4269/ajtmh.21-0762. | 10.4269/ajtmh.21-0762 | Not relevant |
| 36084819 | J Ethnopharmacol. 2023 Jan 10;300:115687. doi: 10.1016/j.jep.2022.115687. Epub 2022 Sep 6. | 10.1016/j.jep.2022.115687 | Not relevant |
| 32787420 | J S Afr Vet Assoc. 2020 Jul 21;91(0):e1-e7. doi: 10.4102/jsava.v91i0.1994. | 10.4102/jsava.v91i0.1994 | Not relevant |

| | | | | | | |
|---|---|---|---|---|---|---|
| 23351272 | BMC Complement Altern Med. 2013 Jan 28;13:21. doi: 10.1186/1472-6882-13-21. | 10.1186/1472-6882-13-21 | Not relevant | | | |
| 10964273 | Trop Med Int Health. 2000 Jul;5(7):503-6. doi: 10.1046/j.1365-3156.2000.00587.x. | 10.1046/j.1365-3156.2000.00587.x | Not relevant | | | |
| 25758855 | Trans R Soc Trop Med Hyg. 2015 May;109(5):334-9. doi: 10.1093/trstmh/trv020. Epub 2015 Mar 10. | 10.1093/trstmh/trv020 | Not relevant | | | |
| 32084128 | PLoS Negl Trop Dis. 2020 Feb 21;14(2):e0007875. doi: 10.1371/journal.pntd.0007875. eCollection 2020 Feb. | 10.1371/journal.pntd.0007875 | Context | Cross-sectional community carriage survey | Showed NTS intestinal carriage in an endemic community. | No longitudinal natural history. |
| 29084588 | Genome Med. 2017 Oct 31;9(1):92. doi: 10.1186/s13073-017-0480-7. | 10.1186/s13073-017-0480-7 | Not relevant | | | |
| 29680695 | Int J Food Microbiol. 2018 Jul 20;277:41-49. doi: 10.1016/j.ijfoodmicro.2018.04.025. Epub 2018 Apr 14. | 10.1016/j.ijfoodmicro.2018.04.025 | Not relevant | | | |
| 32614856 | PLoS Negl Trop Dis. 2020 Jul 2;14(7):e0008377. doi: 10.1371/journal.pntd.0008377. eCollection 2020 Jul. | 10.1371/journal.pntd.0008377 | Context | Paired blood and stool around clinical iNTS | High genetic similarity between paired blood and stool NTS isolates. | Clinical disease study; no community or household natural history. |
| 24916869 | J Infect Dev Ctries. 2014 Jun 11;8(6):712-9. doi: 10.3855/jidc.4185. | 10.3855/jidc.4185 | Not relevant | | | |

| | | | | | | |
|---|---|---|---|---|---|---|
| 41286621 | BMC Microbiol. 2025 Nov 24;25(1):784. doi: 10.1186/s12866-025-04515-1. | 10.1186/s12866-025-04515-1 | Relevant | Routine stools at baseline, 6 months, and 12 months; additional diarrhoeal sampling | Prospectively estimated community NTS incidence. | Sampling separated by months and participants were children rather than whole households. |
| 29449781 | Trop Med Health. 2018 Feb 12;46:4. doi: 10.1186/s41182-018-0086-9. eCollection 2018. | 10.1186/s41182-018-0086-9 | Not relevant | | | |
| 36706937 | J Ethnopharmacol. 2023 May 10;307:116209. doi: 10.1016/j.jep.2023.116209. Epub 2023 Jan 24. | 10.1016/j.jep.2023.116209 | Not relevant | | | |
| 42076703 | Vet Sci. 2026 Mar 29;13(4):331. doi: 10.3390/vetsci13040331. | 10.3390/vetsci13040331 | Not relevant | | | |
| 20824974 | J Health Popul Nutr. 2010 Aug;28(4):318-26. doi: 10.3329/jhpn.v28i4.6037. | 10.3329/jhpn.v28i4.6037 | Not relevant | | | |
| 23279856 | Epidemiol Infect. 2013 Sep;141(9):1920-7. doi: 10.1017/S0950268812002427. Epub 2013 Jan 2. | 10.1017/S0950268812002427 | Not relevant | | | |
| 23057283 | East Afr Med J. 2010 May;87(5):205-10. | | Not relevant | | | |

| | | | |
|---|---|---|---|
| 22318974 | Clin Infect Dis. 2012 Apr;54(7):955-63. doi: 10.1093/cid/cir1032. Epub 2012 Feb 7. | 10.1093/cid/cir1032 | Not relevant |
| 12808778 | Cent Afr J Med. 2001 Nov-Dec;47(11-12):254-7. doi: 10.4314/cajm.v47i11.8626. | 10.4314/cajm.v47i11.8626 | Not relevant |
| 40636486 | Front Microbiol. 2025 Jun 25;16:1628784. doi: 10.3389/fmicb.2025.1628784. eCollection 2025. | 10.3389/fmicb.2025.1628784 | Not relevant |
| 25918572 | Pan Afr Med J. 2014 Nov 27;19:332. doi: 10.11604/pamj.2014.19.332.5159. eCollection 2014. | 10.11604/pamj.2014.19.332.5159 | Not relevant |
| 28144154 | Infect Drug Resist. 2017 Jan 13;10:19-25. doi: 10.2147/IDR.S123646. eCollection 2017. | 10.2147/IDR.S123646 | Not relevant |
| 7493522 | Dakar Med. 1994;39(1):51-5. | | Not relevant |
| 42075247 | Microorganisms. 2026 Apr 9;14(4):850. doi: 10.3390/microorganisms14040850. | 10.3390/microorganisms14040850 | Not relevant |
| 9733379 | J Infect. 1998 Jul;37(1):48-53. doi: 10.1016/s0163-4453(98)90561-8. | 10.1016/s0163-4453(98)90561-8 | Not relevant |
| 26829358 | Acta Trop. 2016 Jun;158:6-12. doi: 10.1016/j.actatropica.2016.01.027. Epub 2016 Jan 29. | 10.1016/j.actatropica.2016.01.027 | Not relevant |

| | | | |
|---|---|---|---|
| 19375408 | Acta Trop. 2009 Aug;111(2):144-9. doi: 10.1016/j.actatropica.2009.04.004. Epub 2009 Apr 16. | 10.1016/j.actatropica.2009.04.004 | Not relevant |
| 1475805 | Trans R Soc Trop Med Hyg. 1992 Sep-Oct;86(5):470-1. doi: 10.1016/0035-9203(92)90070-s. | 10.1016/0035-9203(92)90070-s | Not relevant |
| 21807909 | Infect Immun. 2011 Oct;79(10):4240-9. doi: 10.1128/IAI.05484-11. Epub 2011 Aug 1. | 10.1128/IAI.05484-11 | Not relevant |
| 19738333 | J Infect Dev Ctries. 2008 Apr 1;2(2):106-11. | | Not relevant |
| 23957414 | J Food Sci. 2013 Aug;78(8):M1242-8. doi: 10.1111/1750-3841.12217. | 10.1111/1750-3841.12217 | Not relevant |
| 26313150 | PLoS One. 2015 Aug 27;10(8):e0136153. doi: 10.1371/journal.pone.0136153. eCollection 2015. | 10.1371/journal.pone.0136153 | Not relevant |
| 22766136 | Mali Med. 2011;26(1):7-11. | | Not relevant |
| 15695029 | Med Mal Infect. 2005 Jan;35(1):23-7. doi: 10.1016/j.medmal.2004.09.002. | 10.1016/j.medmal.2004.09.002 | Not relevant |
| 8991236 | East Afr Med J. 1996 Sep;73(9):575-8. | | Not relevant |

| | | | |
|---|---|---|---|
| 22572673 | Clin Infect Dis. 2012 Jun;54 Suppl 5:S480-7. doi: 10.1093/cid/cis052. | 10.1093/cid/cis052 | Not relevant |
| 10472582 | Med Trop (Mars). 1999;59(1):46-50. | | Not relevant |
| 2984176 | J Bacteriol. 1985 Apr;162(1):307-16. doi: 10.1128/jb.162.1.307-316.1985. | 10.1128/jb.162.1.307-316.1985 | Not relevant |

### 2: Supplementary methods

#### 2.1 Study design and setting

TiNTS was designed to capture enteric non-typhoidal *Salmonella* (eNTS) as it occurred in a study cohort recruited from the community. This was a prospective, longitudinal, household-cohort study. All residents of eligible households were invited to participate, with eligible households requiring at least one child and a minimum of four residents. Household environmental samples and participant- and household-level characteristics were obtained at enrolment. Thereafter, at least 13 further visits were conducted on alternate days, resulting in at least 28 days of observation . Figure S 1 provides a visual representation of how study procedures were organised.

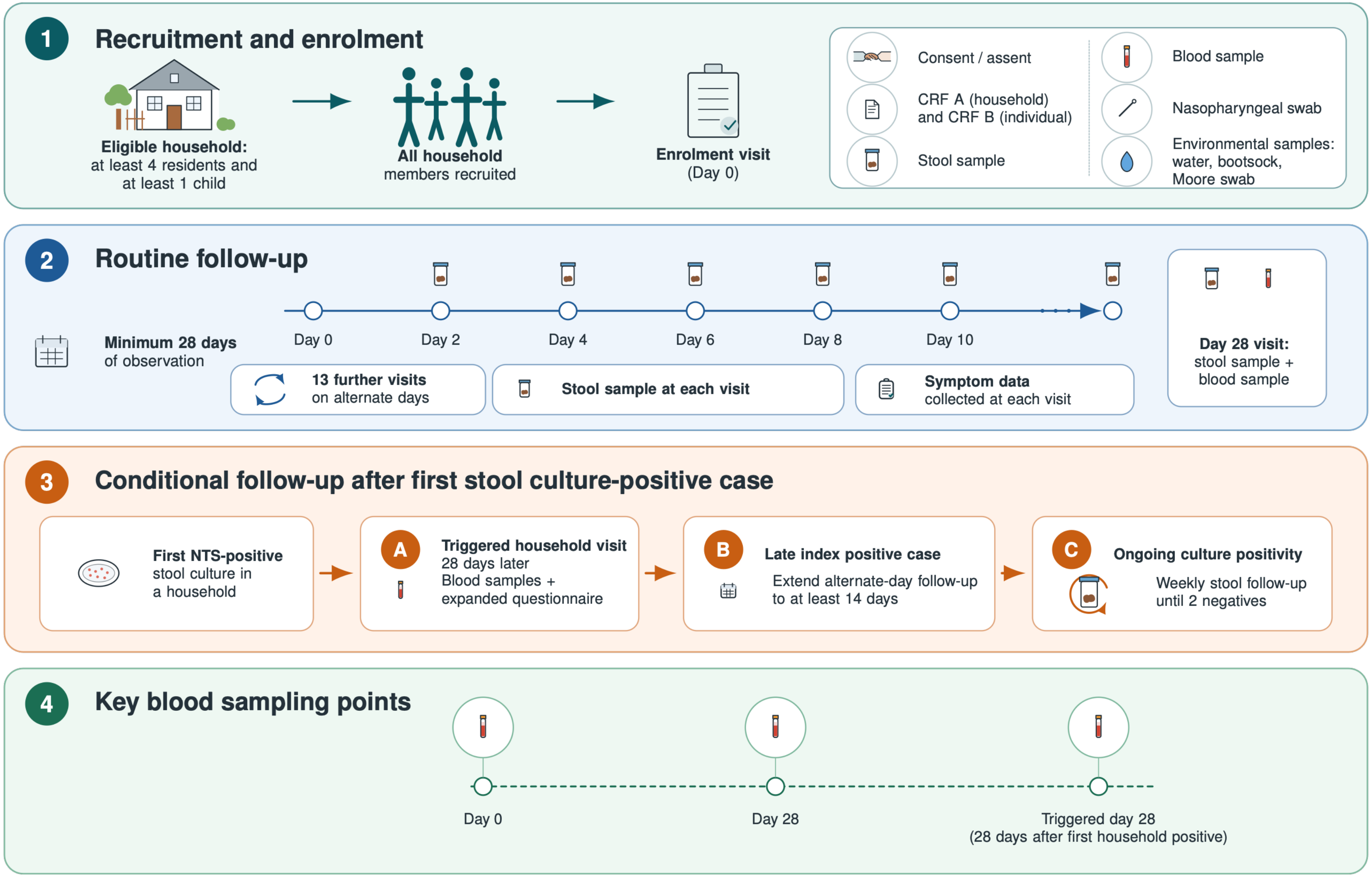

***Figure S 1 Schematic overview of study visits, samples collected, and how contingent additional visits were triggered conditionally***

The study took place in Malawi between November 2023 and July 2024. TiNTS recruited households in Ndirande, within Blantyre City, Malawi. Ndirande is an informal settlement, with high population density and limited water, sanitation and hygiene (WASH) infrastructure. The population of Ndirande was recorded as 97,839 in the most recent (2018) national census. Field activities were coordinated through the Malawi Liverpool Wellcome Clinical Research Programme (MLW) and its outpost at Ndirande Health Centre. Laboratory procedures were undertaken at Kamuzu University of Health Sciences.

The study area was defined using enumeration areas (EAs) from the 2018 Malawi census, encompassing Ndirande Makata and Matope wards. Households were recruited from an eastern portion of Ndirande corresponding to EA boundaries and accessible from Ndirande Health Centre. A 100-metre buffer was generated around the course of the Nasolo River. Randomly generated coordinates were generated within and without this buffer zone, such that half of the coordinates lay within this river-proximal buffer zone, and half were dispersed within the remainder of the study polygon. See Figure S 2.

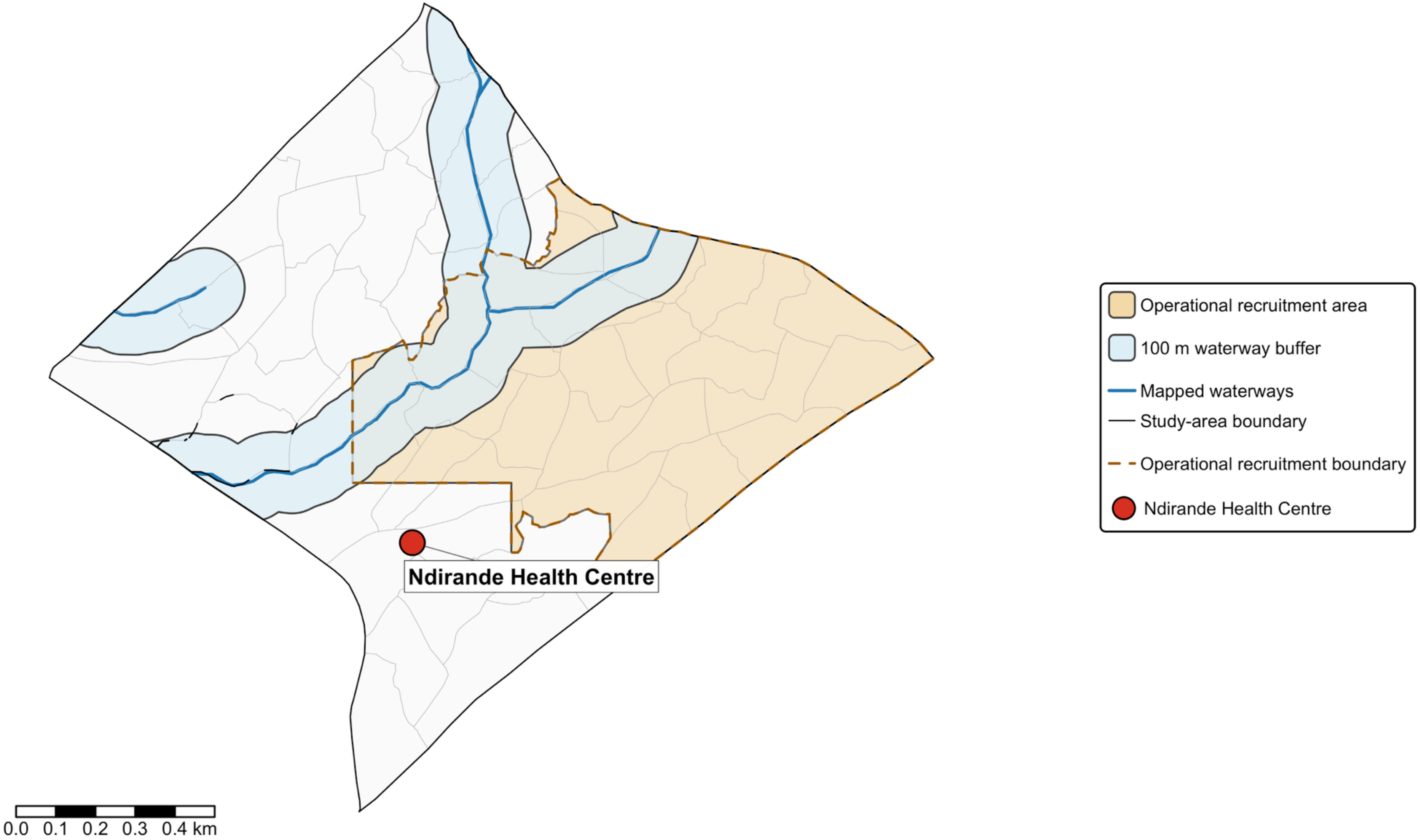

***Figure S 2 Operational recruitment area in eastern Ndirande.***

TiNTS was conducted in accordance with the principles of Good Clinical Practice and the Declaration of Helsinki. Ethical approval was obtained from the College of Medicine Research Ethics Committee in Malawi (reference P.06/23-0093; approved 30 August 2023) and from the University of Liverpool Central University Research Ethics Committee D (reference 12765; approved 20 October 2023; expiry October 2028). Sponsorship was provided by the University of Liverpool (Sponsor reference UoL001870).

##### 2.1.1 Recruitment and sampling

Households were considered eligible if at least four residents lived permanently at the abode, at least four of whom were present at the time of recruitment, and where at least one resident was a child. A further requirement was that the household did not intend to relocate within three months of enrolment, which might have interrupted follow-up. All members of the household were eligible to become participants, regardless of their age. Households were excluded if no household member or representative was able to provide informed consent, if household members were unable to communicate in Chichewa or English, or if appropriate parental or guardian consent could not be obtained for minors.

The field team entered each recruitment coordinate into a handheld GPS device and travelled to the indicated location. Once there, a bottle was spun. The field team moved in the direction indicated and sought to recruit the first household in that direction. If the household was ineligible or declined to participate, the team returned to the original coordinates and repeated the process until a household was successfully enrolled.

Written informed consent was obtained from all adult participants. For children under 18 years of age, written informed consent was obtained from a parent or guardian, and age-appropriate assent was sought from children aged 7–17 years.

Where infants were very young (≤one month) or where study nurses (registered with the Nurses and Midwives council of Malawi) deemed a participant to be unwell, the study protocol required the field team to discuss recruitment with the Principal Investigator, a medical doctor registered with the Medical Council of Malawi. In actuality, this situation did not arise.

At the baseline enrolment visit, household and individual data were collected electronically using Case Record Form A (CRF A) and Case Record Form B (CRF B), respectively. Following enrolment, households were visited on alternate days for routine follow-up. At each visit, stool samples were collected from all participants present, and symptom data were recorded using CRF C. Where stool could not be obtained, particularly in young children, rectal swabs could be offered for children under five years with appropriate parental consent. This alternate-day schedule was maintained for a minimum of 28 days in all households.

Three bootsock samples were collected from the floor of households. Three grab-water samples were collected in one-litre receptacles. Where possible, the study team were encouraged to collect samples from disparate household water sources. Where households lived within the defined 100-metre river buffer, the field team placed a Moore swab at the location that members of the household described as their usual access point; this was retrieved 48 hours later at the first follow-up visit.

To capture potential transmission dynamics, provision was made to extend follow-up of households which experienced a first instance of stool culture positivity and where fewer than 14 days of routine follow-up remained. Follow-up took the form of continued alternate-day stool sampling of all participants in the household, ensuring 14 days of observation from the date that the positive stool culture had been obtained. Further provision was made to quantify the maximal duration of culture-confirmed stool shedding: any participant who had been stool culture-positive, without two consecutive negative stool culture samples demonstrated within routine follow-up, was followed at weekly intervals until two consecutive negative stool samples were obtained.

All specimens were collected using standardised procedures approved by the clinical research unit at MLW. Specimens were labelled at the point of collection with barcoded laboratory IDs, which were scanned electronically into the relevant CRF, thereby creating a linked record with household and participant identification numbers. Once collected, samples were placed in a cool box containing ice packs and transported to the laboratory without delay. The CRFs, participant documents, and complete field and laboratory SOP collection are available at https://doi.org/10.5281/zenodo.15690901.

#### 2.2 Laboratory methods

Samples were processed on the day of receipt wherever possible; where this was not feasible, they were stored at 2–8°C and processed within 24 hours. Clinical specimens, including stool and rectal swabs, were inoculated into 10 mL selenite selective enrichment broth and incubated at 37°C for approximately 18 hours.

After incubation, inoculated selenite was streaked onto xylose lysine deoxycholate (XLD) agar. After further overnight incubation at 37°C, plates were examined for colonies morphologically consistent with *Salmonella* (pink-red colonies with or without black centres). Depending on the intensity of growth found on the plate, a second XLD subculture step was sometimes performed so that individual colonies could be identified.

Presumptive salmonellae were tested using the Oxoid™ Salmonella Test Kit (DR1108A; Thermo Fisher Scientific), a latex agglutination test for presumptive identification of *Salmonella* spp. in selective and enrichment cultures through detection of predominantly flagellar antigens. Isolates that tested positive were presumed to be culture-positive for NTS. Single colonies of any positive isolate were subcultured onto MacConkey agar to obtain pure growth. Single-colony isolates and corresponding plate sweeps were stored in bead-based Microbank storage tubes at −80°C.

The key difference in processing environmental samples was that they underwent pre-enrichment in BPW overnight at 37°C. Water samples underwent ultrafiltration through a 0.45 µm sterile filter, drawn by a vacuum pump. The filter was then inoculated in 10 mL BPW. Bootsocks and Moore swabs were both enriched in the Whirl-Pak bags in which they had been placed upon collection, through the addition of 100 mL BPW broth. Bags were gently massaged before incubation. After incubation, and for all environmental sample types, 1 mL of broth was pipetted from the surface and inoculated into 9 mL of selenite enrichment broth. Selenite was incubated at 37°C for approximately 18 hours, following which further microbiological procedures were identical to those already described.

qPCR testing was conducted in batches of approximately 96 samples after conclusion of the field study. DNA was robotically extracted from frozen enrichment broths using the

KingFisher platform (Thermo Fisher Scientific) and a magnetic bead-based protocol, and quantified using Qubit. Due to the potential for faecal residues to inhibit PCR reactions, three wash steps were performed.

The tetrathionate reductase (*ttr*) gene is a target that is conserved at genus level and has shown excellent inclusion and exclusion of *Salmonella* in PCR reactions. The *ttr* PCR assay had been locally optimised for identifying NTS from stool collected from Malawian children. The positive control was DNA extracted from the *Salmonella* Typhimurium lineage 2 ST313 strain D23580. Nuclease-free water was used as the negative control.

PCR reactions were performed using Platinum™ Quantitative PCR SuperMix-UDG (Fisher Scientific, 10543283). Five µL of extracted DNA or control material was added according to a predefined plate map. Amplification was performed on the Applied Biosystems 7500 Real-Time PCR System (Thermo Fisher Scientific). Cycling conditions comprised 2 minutes at 50°C, 2 minutes at 95°C, followed by 45 cycles of 95°C for 15 seconds and 60°C for 30 seconds. Fluorescence was measured in the FAM channel. Runs were accepted if the positive control amplified and the negative control did not. Samples with no amplification were considered negative. Samples with a clear sigmoid amplification curve were classified using the study-specific Ct threshold.

Although the *ttr* PCR assay had been optimised for detection of *Salmonella* from stool samples, the same validation had not been performed for environmental samples. Due to insufficient numbers of concordant culture-positive and PCR-amplified environmental samples, no Ct-value cutoff could be derived from reference genomic data. Any amplification occurring with a sigmoidal shape was therefore considered positive. A composite indicator of baseline environmental contamination was defined as PCR- or culture-determined positivity.

Detailed protocols for all laboratory procedures can be accessed at https://doi.org/10.5281/zenodo.15690901

#### 2.3 Derivation of the primary PCR Ct threshold

The Ct calibration used culture-positive stool isolates confirmed as *Salmonella* by whole-genome sequencing and successfully linked to the corresponding stool-enrichment PCR result. Culture-positive isolates without an interpretable genomic result were treated as unresolved rather than as negative observations. PCR reactions that did not amplify were not assigned an artificial numerical Ct.

The primary calibration asked how high Ct could plausibly extend among genuine-positive samples. A Normal model was fitted directly to Ct. Inspection of the Normal Q–Q plot showed departure from Normality in the upper tail, so two additional right-skewed distributions were used as sensitivity analyses: a log-normal model and a Gamma model.

For each model, the 90% posterior upper bound for the Ct encompassing 97.5% of the confirmed-positive distribution was calculated. The operational threshold was defined by the largest of these three model-specific estimates. The selected threshold therefore had to encompass at least 97.5% of the modelled genuine-positive Ct distribution with at least 90% posterior support under all three distributional assumptions.

The log-normal model was the most conservative, giving a 90% posterior upper bound of Ct 37.076. The Normal and Gamma estimates were lower. Ct 37.1 was therefore used as the operational threshold.

Because the positive-reference calibration deliberately favoured retention of genuine-positive signals, a separate analysis examined agreement with stool culture across alternative Ct thresholds. PPA was defined as the proportion of culture-positive stools classified PCR-positive, and NPA as the proportion of culture-negative stools classified PCR-negative. Neither quantity was interpreted as diagnostic sensitivity or specificity because stool culture was not considered a perfect reference standard. Leave-one-out analysis was used to assess whether the upper-tail inference was determined by a single confirmed-positive observation.

#### 2.4 Episode construction

A sequence of intermittently positive and negative PCR tests from an individual participant's observation period might belong to one contiguous colonisation period or multiple distinct events. Even with the most specific tests available to determine the relatedness of discrete organisms recovered from a given individual at two or more time points, clearance followed by reinfection cannot truly be distinguished without continuous observation.

An eNTS episode was defined where, for an individual participant, two or more consecutive PCR tests were negative, followed by at least one PCR-positive test. An eNTS episode ended where two or more consecutive negative PCR tests occurred after a positive PCR test. Consequently, a single negative PCR test occurring within a sequence of positive results did not end an episode. This definition is outlined visually in Figure S 3.

Where PCR tests were positive at the beginning of follow-up and thus not bounded by two consecutive negative tests, a participant could not be considered at risk of an eNTS episode, and the follow-up period represented by these tests was excluded from the Cox models. Where PCR positivity occurred at the end of follow-up, such that the episode start criteria were met but clearance was not observed, the event was counted by Cox models but was right censored. Right-censored eNTS events did not count towards overall estimates of episode duration and were excluded from estimates of incidence and prevalence, but constituted events included in survival models.

Because any binary Ct threshold necessarily involves a trade-off between retaining weak genuine signals and admitting more uncertain amplifications, the principal epidemiological analyses were additionally repeated across a range of alternative Ct thresholds.

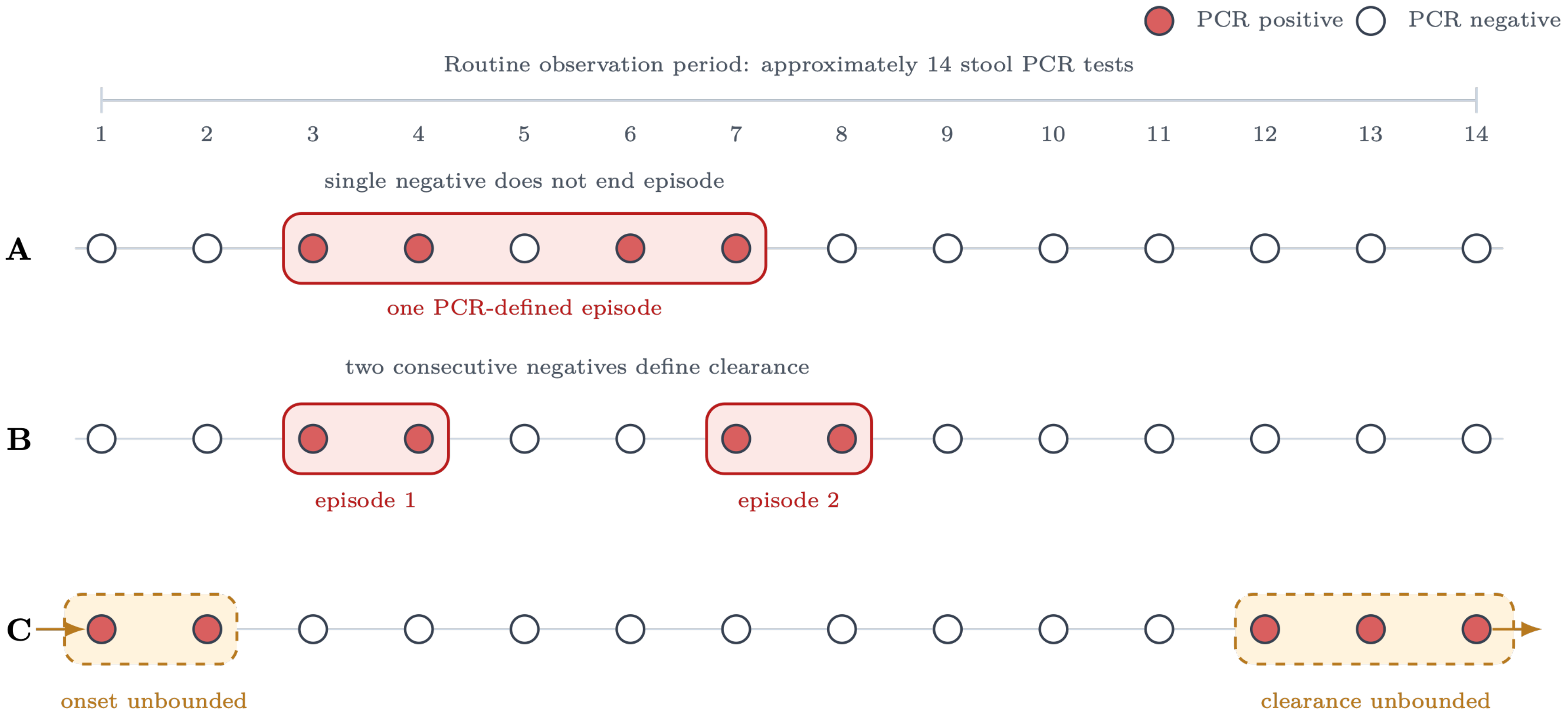

***Figure S 3 Person-time calculations. Schematic representation of eNTS episode definition.***

*A) A string of consecutive positive tests is interrupted by one negative, and thus assigned to one episode. (B) two consecutive negative tests interrupt a string of positive tests, thereby defining two distinct episodes. (C) PCR positivity cannot be defined as an episode because onset (left) and offset (right) are not bounded by two or more consecutive negative tests; the observation time represented by such instances is removed from survival analyses*

Participants were observed from the date of their first PCR-tested stool sample to the date of their final PCR-tested stool sample. Time during left-unbounded positivity was excluded because the participant could not be considered at risk of a new acquisition. Episode-derived periods during which an eNTS episode was already taking place, together with episode-boundary periods during which another episode could not occur, were excluded from the incidence risk-time denominator.

For first-event survival analysis, participants contributed time at risk from the start of their evaluable observation period until the first observed eNTS onset or censoring at the final PCR test. For recurrent-event analysis, participants re-entered the risk set after the preceding episode ended, defined by two consecutive negative PCR tests. Right-censored episodes remained events in survival analyses but did not contribute to duration, incidence, or prevalence calculations.

#### 2.5 Incidence, prevalence and duration calculations

Because PCR testing occurred on alternate days, episode duration based only on the dates of positive tests would systematically shorten the inferred event. We therefore placed onset midway between the preceding negative and first positive observations by defining onset as 24 h before the first positive PCR test (usually 24 h after the preceding negative test), and defined offset as 24 h after the final positive PCR test. Only completed episodes contributed to duration estimates.

Incidence was calculated as the number of completed first and recurrent eNTS episodes divided by total evaluable person-time at risk. Prevalence was calculated as completed episode-days divided by evaluable person-time including time spent within completed episodes, while excluding boundary periods in which a completed episode could not plausibly have occurred or been confidently classified. Right-censored episodes were excluded from incidence, prevalence, and duration estimates. Household-clustered bootstrap resampling was used to derive 95% confidence intervals.

Age-specific incidence was calculated using the same episode and risk-time definitions for prespecified age bands (<5, 5–14, 15–29, and ≥30 years).

#### 2.6 Poisson sensitivity analysis of recurrent episodes

We examined whether recurrent PCR-defined eNTS episodes were more concentrated within individuals than expected if episodes represented distinct acquisitions. We used the same completed episodes and evaluable person-time as the primary incidence analysis, without redefining episodes or risk periods. We fitted an intercept-only Poisson model to each participant’s number of completed episodes, with individual time at risk included as an offset.

We compared the observed numbers of participants with 0, 1, 2, and ≥3 episodes with those expected from the fitted model. Because recrudescence or intermittent shedding would be expected to produce excess recurrence within the same individuals, we used one-sided simulations to test whether there were more participants with ≥2 episodes, or more recurrent episodes after the first, than expected. We also assessed overall model fit by simulation. This analysis was intended to identify a population-level pattern compatible with excess recrudescence; it cannot distinguish reinfection from recrudescence for individual episodes.

#### 2.7 Epidemiological variables

Baseline characteristics relating to individual households were collated from CRF A and characteristics relating to individual participants were collated from CRF B. CRF A included eligibility, household composition and structure, WASH, water sources, sanitation, hand hygiene, food preparation and storage, animal ownership, flooding, standing water, river contact, and socioeconomic variables. CRF B included demographics, schooling, employment, household membership, mobility, social contacts, sleeping proximity, market attendance, eating practices, dietary patterns, symptoms, medical history, HIV and tuberculosis status, medication use, antibiotic exposure, and health-seeking behaviour.

Binary variables were coded 0 (absence of factor) and 1 (presence of factor). Categorical variables were dummy coded with the most frequently represented response item set as the reference. Continuous variables were standardised using z-scores based on the cohort-wide mean and standard deviation. Behaviours such as alcohol use, bar attendance, and smoking were only ascertained where participants were aged ≥18 years;

school attendance was only ascertained among children. A variable eligibility flag was assigned whereby age-related variables applied only when relevant.

Age, sex, and wealth index were considered core potential confounders and retained in all model variants, regardless of variable-selection procedures.

For interpretability, all predictor variables were transformed back into natural units in the final Cox models. To improve model stability, sparse data categories were collapsed.

##### 2.7.1 Household structure

Household size was defined from the number of permanent residents reported at enrolment. Households were classified as two-generation when they comprised parents or equivalent adults and children, and three-generation when grandparents or equivalent older adults were also resident. All household members were invited to participate, although the number enrolled could be lower than the reported household size when residents were repeatedly absent during recruitment.

##### 2.7.2 Asset ownership

Household assets surveyed at baseline included ownership of a phone, bed, chair or upholstered furniture, television, radio, tape recorder, iron, refrigerator, bicycle, and car. The wider socioeconomic indicator set considered for the wealth index also included household income and salary receipt, highest education within the household, the surface on which the household head slept, housing tenure, number of rooms, wall and floor materials, fuel, lighting and electricity, household composition, and food-insecurity frequency.

#### 2.8 Principal component analysis of household wealth

Household-level assets and wealth indicators were surveyed at baseline. Following expert review, household-level variables which the panel considered to be indicators of SES, but not deemed to be on a causal pathway to eNTS acquisition, were carried forward to construct the wealth index.

Binary variables were encoded 0/1, where 0 represented the absence of the wealth-associated indicator and 1 represented presence. Categorical variables were ordered from presumed least to most association with SES and assigned ordinal values. As an example, the question “What does the head of the household sleep on?” contained the response categories “floor”; “cloth/sack on floor”; “mattress on floor”; and “bed and mattress”. The applied ordinal ranking was therefore floor (1), cloth/sack on floor (2), mattress on floor (3), and bed and mattress (4).

The only continuous variable used in the score was monthly household income. The kwacha value was normalised against historic US dollar exchange rates corresponding to the individualised per-household date of data collection and subsequently divided by household size to give monthly per-capita income. This value was then standardised for the cohort mean and standard deviation using a z-score.

Transformed variables were subjected to principal component analysis (PCA). The weighting of each variable on the first principal component determined the contribution it made to the wealth index. Finally, the weighted wealth index was calculated for each household based on the values that its unique combination of indicator variables contributed, and this wealth index was applied to all members of the household to be carried forward as an individual participant-level covariate in Cox models. Higher numeric values of the wealth index indicated greater relative household wealth/SES within the cohort.

#### 2.9 Selection of candidate epidemiological variables

##### 2.9.1 Expert panel assessment

A structured expert-review meeting was convened on 12 February 2025. The panel comprised Professor Melita Gordon, Dr Priyanka Patel, Dr Esmeda Chirwa, Ms Agness Lakudzala, Dr James Meiring, and the author, bringing complementary clinical, epidemiological, laboratory, and field expertise in NTS and enteric infections in Malawi.

The panel reviewed the 132 variables in CRF A and 276 variables in CRF B to: (1) identify groups of collinear variables that could be coalesced into single constructs; (2) identify household- and individual-level indicators of SES; (3) identify variables with no perceived relevance to eNTS hazard; and (4) identify key confounders that should be retained irrespective of subsequent data-driven selection. Variables judged biologically plausible candidate predictors were retained for elastic-net selection; SES indicators were set aside for construction of the wealth index.

##### 2.9.2 Elastic net variable selection

After expert review, 49 candidate variables entered elastic-net penalised Cox regression. Age, sex, and wealth index were retained as prespecified confounders rather than subjected to selection. Binary, categorical, continuous, and age-restricted variables were prepared as described above.

The number of grouped predictor variables was prespecified at 12; with approximately 150 first eNTS events, this maintained an approximate >10:1 event-to-predictor-group ratio. Ten-fold cross-validation was used, with members of the same household kept within the same fold so that household members were never divided between training and validation sets.

Elastic net combines L1 (LASSO) and L2 (ridge) penalties. We evaluated seven alpha values from 0.05 to 1 and 500 lambda values, using the concordance statistic to assess discrimination. An alpha of 0.15 and lambda of 3.05 were selected. Keeping these parameters fixed, selection was repeated across bootstrap household resamples to assess the stability with which predictor groups were retained. The 12 selected groups were taken forward into the final Cox models.

#### 2.10 Epidemiological association analyses

##### 2.10.1 First-event analysis

We fitted a Cox proportional hazards model with start-stop survival intervals for first observed-onset eNTS episodes. Each participant entered at the start of evaluable risk time and was censored at the onset of the first eNTS episode or at the final PCR test. The model contained the 12 predictor groups retained by elastic net together with the prespecified confounders age, sex, and household wealth index. Variables were returned to natural units for interpretation and sparse categories were collapsed where required for stable estimation.

As a screening step separate from the final elastic-net-selected model, every variable retained by the expert panel was also fitted in univariable and multivariable first-event

Cox models to check that the data-driven procedure had not discarded a variable with a large association in simpler analyses.

##### 2.10.2 Recurrent-event analysis

We fitted an Andersen-Gill recurrent-event Cox proportional hazards model to first and recurrent observed-onset eNTS episodes. Following an episode, a participant re-entered the risk set after two consecutive negative PCR tests defined the end of that episode. The model used the same 12 elastic-net-selected predictor groups and three prespecified confounders as the first-event model, with hazards calculated across the participant's combined evaluable follow-up.

#### 2.11 Hidden Markov modelling

We implemented two Bayesian hidden Markov models (HMMs) in which eNTS colonisation was treated as an unobserved latent state that generated the observed PCR data. Each participant occupied one of two latent states on each day: susceptible (S; not colonised) or infected (I; colonised). Although stool sampling was scheduled on alternate days, latent-state transitions occurred daily so that acquisition and clearance parameters remained interpretable as per-day probabilities.

PCR amplification and, when amplification occurred, the observed Ct value contributed evidence about the latent state through the observation model. The models allowed PCR amplification to occur in either latent state, with state-specific amplification probabilities $\phi I$ and $\phi S$. Conditional on amplification, Ct values were modelled with state-specific Normal distributions. We did not truncate Ct values at 37.1 in the HMMs; all amplifications up to the platform ceiling of 45 were retained so that weak or sporadic signals could inform the probability of latent infection rather than being deterministically discarded.

On days without a PCR observation, the latent process continued but the emission contribution was set to one (zero on the log-likelihood scale), so missing PCR observations did not favour either latent state. The likelihood was evaluated with the forward algorithm and participant-level posterior latent-state probabilities were obtained after fitting by forward-backward smoothing.

Priors and posterior estimates are given in Table S 3 and Table S 4. Convergence was assessed using R-hat, effective sample size, divergent transitions, traceplots, and approximate leave-one-out cross-validation.

***Table S 3 Prior distributions and posterior estimates for Model A***

| Parameter / quantity | Primary prior | Posterior estimate | 95% CrI |
| --- | --- | --- | --- |
| **Daily acquisition probability (pSI)** | Normal(logit(0.04), 0.8) | 2.8% | 2.1–3.5% |
| **Daily clearance probability (pIS)** | Normal(logit(0.30), 0.7) | 44.9% | 37.6–52.6% |
| **Implied mean duration** | Derived | 2.23 days | 1.90–2.66 |
| **Initial latent infection probability (πI)** | Normal(logit(0.063), 0.4) | 4.7% | 2.8–7.3% |
| **Amplification probability if infected (ϕI)** | Normal(logit(0.85), 0.25) | 84.6% | 77.2–89.8% |
| **Amplification probability if susceptible (ϕS)** | Normal(logit(0.03), 0.8) | 3.6% | 2.8–4.6% |
| **Mean Ct if infected (μI)** | Normal(28, 2) | 26.9 | 25.6–28.1 |
| **Mean Ct if susceptible (μS)** | Normal(38.5, 2); μS ≥ μI + 1.5 | 37.5 | 36.5–38.2 |
| **SD Ct if infected (σI)** | Normal(4, 0.7), constrained [1,6] | 4.85 | 4.17–5.53 |
| **SD Ct if susceptible (σS)** | Normal(3, 0.7), constrained [1,6] | 2.73 | 2.23–3.45 |

***Table S 4 Prior distributions and posterior estimates for Model B***

| Parameter | Prior | Posterior effect | 95% CrI |
| --- | --- | --- | --- |
| **Household infection pressure βhh** | Normal(0, 0.3) | OR 2.39 per additional infected household member | 1.72–3.21 |
| **Baseline environmental contamination βenv** | Normal(0, 0.7) | OR 1.17, contaminated vs non-contaminated | 0.81–1.70 |
| **Community mobility βcomm** | Normal(0, 0.5) | OR 1.56, 7 days vs 0 days outside household | 1.03–2.40 |
| **Community mobility, derived per day** | Derived from βcomm | OR 1.07 per additional day | 1.00–1.13 |
| **Household random-effect SD σu** | Normal(0, 0.4) | OR 1.49 per 1 SD increase in household random effect | 1.03–2.01 |

##### 2.11.1 Model A

Model A inferred each participant's latent infection trajectory independently and included no covariates or individual-to-individual force of infection. For participant $i$ on day *t*, the acquisition and clearance transitions were $\Pr(Z_{i,t} = I \mid Z_{i,t-1} = S) = p_{SI}$ and $\Pr(Z_{i,t} = S \mid Z_{i,t-1} = I) = p_{IS}$ , modelled on the logit scale. A common initial probability $\pi_I$ represented the probability of latent infection at the first time step and was subsequently updated for each participant through forward-backward smoothing.

The observation model estimated the probability of PCR amplification in the infected and susceptible states and separate Ct distributions for amplified observations in each state. Model A therefore estimated daily acquisition, daily clearance, initial latent infection probability, state-specific amplification probabilities, and state-specific Ct means and standard deviations. The state-specific Ct distributions required informative priors to achieve satisfactory convergence and separation of the latent states; attempts with weakly informative or non-informative Ct priors did not converge satisfactorily. A prior-sensitivity model deliberately favoured lower acquisition and longer infection duration to test whether the high-frequency, short-duration inference was being imposed by the priors. A schematic representation of model A is reproduced in Figure S 4

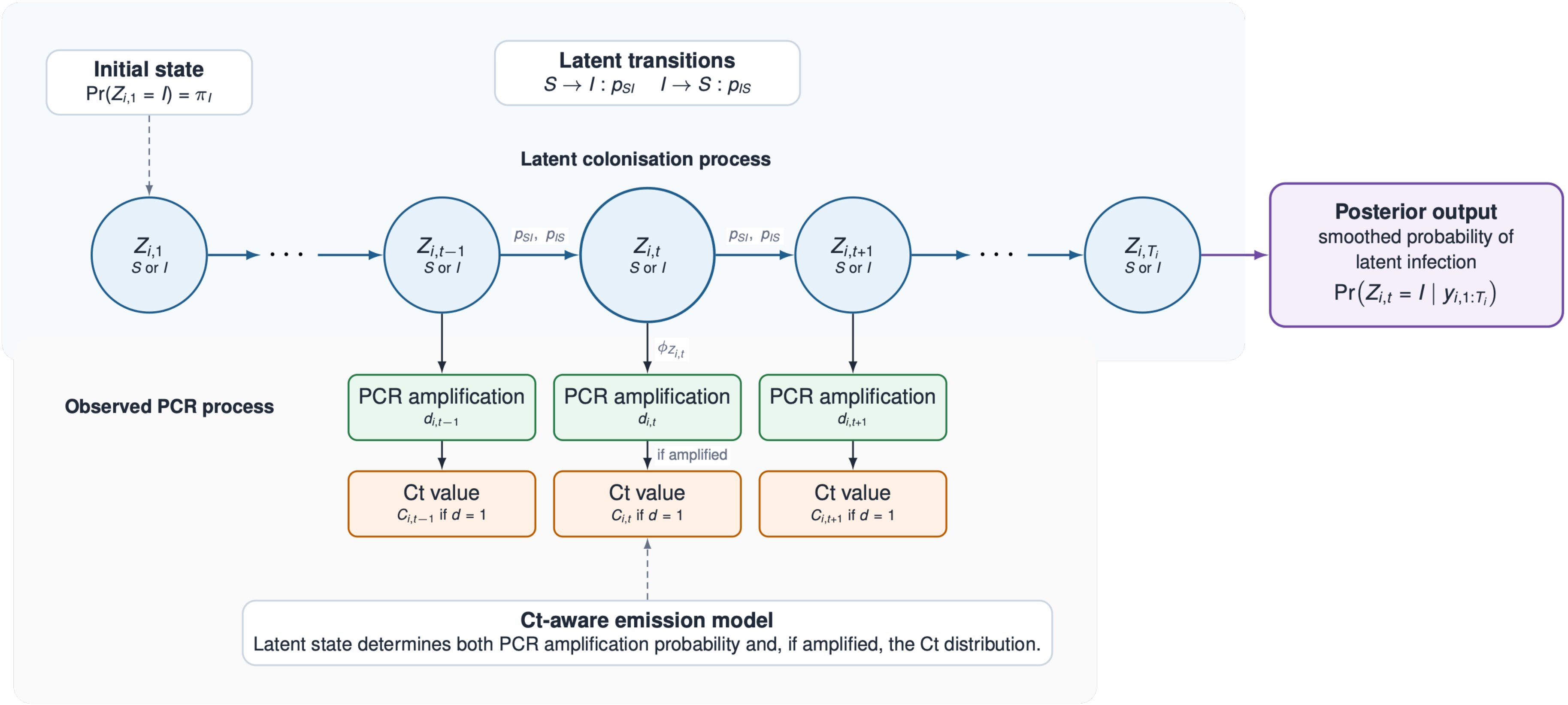

***Figure S 4 Schematic representation of Model A.***

##### 2.11.2 Model B

Model B extended Model A by modelling each household as a joint latent infection process. For a household of M participants, there were $2^{\mathrm{M}}$ possible latent infection configurations at each time step. The forward algorithm marginalised over these configurations, evaluating transitions from every possible previous household state to every possible current state. One household containing 14 participants was excluded because the $2^{14}$-state joint process was computationally prohibitive; all other households were retained.

Coupling entered through the acquisition transition. For a susceptible member $m$ of household $h$ on day $t$:

$$\mathrm{logit}\left(p_{SI,h,m,t}\right) = \alpha_{SI} + \beta_{hh} I_{h,t-1} + \beta_{env} X_h + \beta_{comm} D_{h,m} + u_h$$

where $\alpha_{SI}$ was the baseline acquisition log-odds, $I_{h,t-1}$ was the number of latently infected co-residents in the previous day’s household configuration, $X_h$ indicated baseline environmental contamination, $D_{h,m}$ represented baseline community mobility, and $u_h$ was a household-level random intercept, $u_h \sim \mathrm{Normal}(0, \sigma_u)$. Community mobility was the reported number of days the participant left the household in the preceding week, centred and divided by seven; $\exp(\beta_{comm})$ therefore compared leaving the household every day with never leaving. Clearance was assumed constant across participants and households. Core transition and observation priors were shared with Model A; additional Model B priors are given in Table S 4**.** A schematic representation of model B is reproduced in Figure S 5

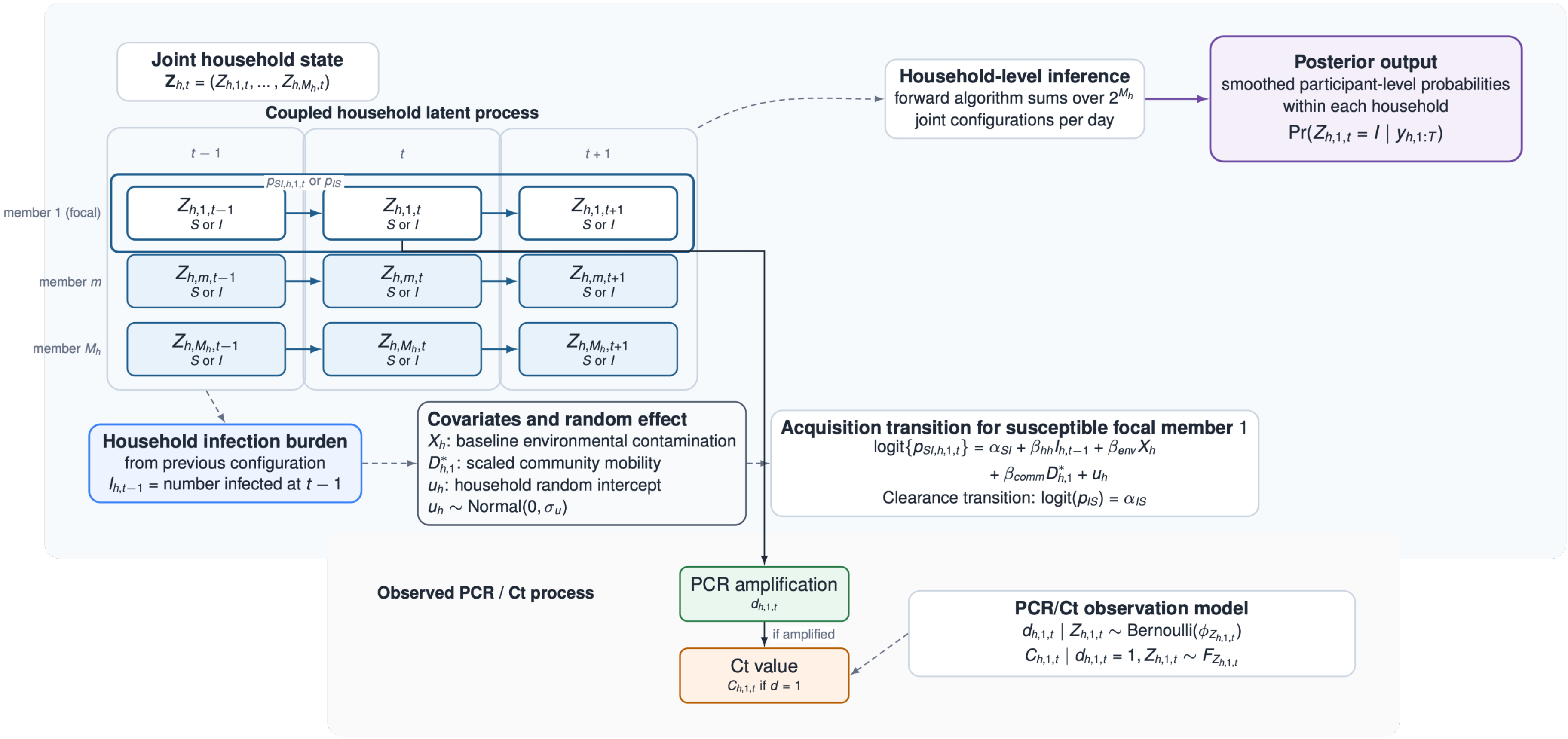

***Figure S 5 Schematic representation of Model B***

##### 2.11.3 Model comparison and validation

We assessed the two HMMs rather than treating one as a nested candidate chosen by a single model-comparison statistic. Four Hamiltonian Monte Carlo chains were fitted. We examined R-hat values, effective sample sizes, divergent transitions, and traceplots. Approximate leave-one-out cross-validation was calculated at participant level for Model A and at household level for Model B, because the latent trajectories of household members are coupled in Model B; Pareto-k diagnostics were used to identify influential observational units.

Model A behaviour was also assessed visually by plotting each participant's observed PCR/Ct sequence against the smoothed posterior probability of latent infection. Repeated low-Ct amplifications were expected to produce sustained increases in posterior infection probability, whereas isolated high-Ct amplifications should contribute less evidence for the infected state. Because leave-one-out units differed between Model A and Model B, the thesis did not use their LOO outputs as a direct head-to-head information-criterion comparison.

#### 2.12 Ct-threshold sensitivity analyses

We assessed sensitivity to the PCR positivity definition by repeating episode construction, burden estimation, and association analyses across Ct thresholds from ≤30 to ≤40, in one-cycle increments, with Ct ≤37·1 retained as the primary threshold. At each threshold, we reconstructed episodes using the same rules as in the primary analysis and recalculated PCR positivity, episode frequency, duration, incidence, and prevalence. We then refitted the corresponding association models using otherwise identical datasets, covariates, model specifications, and censoring rules. We compared estimates across thresholds to assess whether the magnitude or direction of the main epidemiological findings depended materially on the chosen Ct cut-off.

#### 2.13 Statistical software and methods

The PCA model was fitted in R (v4.3.3)[9] using the psych package (v2.5.6)[10]. Elastic-net penalised Cox regression for variable selection was implemented using glmnet (v4.1.0).[11] All Cox models, first and recurrent event, were fitted using survival (v3.8.3).[12]

Bayesian models were fitted in R (v4.3.3) using Stan version 2.37.0 through the cmdstanr interface, version 0.9.0.9000.[13-15] Four MCMC chains were used. The R package posterior (version 1.6.1) was used to extract and summarise posterior draws; loo (version 2.8.0) was used to calculate approximate leave-one-out cross-validation; and traceplots were generated using bayesplot (version 1.14.0).[14,16,17]

Spatial processing was conducted in R (version 4.3.3) using sf (version 1.0.15), tmap (version 3.4-0), and osmdata (version 0.2.2).[18-20]

#### 2.14 Whole-genome sequencing and genomic analysis

##### 2.14.1 Sequencing dataset and analytic structure

We sequenced 111 libraries corresponding to 85 study isolate identifiers. Of these, 59 were represented by a single library and 26 by two, one from each of two sequencing batches.

The first batch (MLW) underwent automated DNA extraction using the KingFisher Flex platform and was shipped at ambient temperature on a microtitre plate. Following repeated difficulties with subsequent shipments, we manually extracted DNA from single-colony isolates using the Lucigen MasterPure platform. For practical reasons, these isolates (CGRdeep) were sequenced alongside metagenomic samples, yielding a mean nominal sequencing depth of approximately 1300×, assuming a 5 Mb genome.

We analysed each library independently. Libraries sharing an isolate identifier did not necessarily yield the same lineage, potentially reflecting mixed culture, differential colony recovery or co-carriage. We therefore compared assemblies sharing an identifier before deciding which to retain (section 2.14.8). Each retained assembly constituted a genomic observation.

##### 2.14.2 Bioinformatic tools used and versions

The bioinformatic package versions used in the pipeline are given in Table S 5

***Table S 5 Bioinformatic package versions used in analysis pipeline***

| Tool | Version |
| --- | --- |
| **fastp** | 1.3.6 |
| **Bowtie2** | 2.5.5 |
| **SAMtools** | 1.24 |
| **HTSlib** | 1.24 |
| **Kraken2** | 2.17.1 |
| **Rasusa** | 5.1.0 |
| **SPAdes** | 4.3.0 |
| **MAFFT** | 7.526 |
| **mlst** | 2.35.0 |
| **NCBI BLAST+** | 2.17.0+ |
| **IQ-TREE** | 3.1.3 |
| **QUAST** | 5.3.0 |
| **SISTR** | 1.1.3 |
| **AMRFinderPlus** | 4.2.7 |
| **SNP-sites** | 2.5.1 |
| **Gubbins** | 3.4.3 |
| **Biopython** | 1.88 |
| **Python, rescue environment** | 3.11.16 |
| **KrakenTools** | commit 3199bea2b4768b2bb435f04483f5af3d8e51d4ae |
| **Prokka** | 1.15.6 from pinned Docker image |
| **Panaroo** | 1.8.0 from pinned Docker image |
| **Snippy** | 4.6.0 from pinned Docker image |
| **CheckM** | 1.2.5 |
| **Snp-dits** | 1.2.0 |

##### 2.14.3 Read processing and human-read depletion

We quality-filtered and adapter-trimmed paired reads with fastp.[21] We aligned reads against the human T2T-CHM13v2.0 reference genome, GCF_009914755.1, using Bowtie2 in very sensitive mode and retained a pair only when both reads remained unmapped.[22] We classified the complete host-depleted library before any coverage normalisation.

##### 2.14.4 Read-based organism identification

We classified host-depleted reads with Kraken2[23] against the Standard-16 database snapshot dated 26 February 2026, SHA256 `953f4b9d7e6a203493014d6a0081b2aa49d5d70305713a5c6bb3ee818679c2ac`.

We summarised genus-level assignments for every library, identified the leading and second-ranked genera, and retained near-tied assignments as ambiguous rather than forcing an organism identity.

We defined the *Salmonella* clade as NCBI taxon 590 and its descendants.

##### 2.14.5 Coverage normalisation, assembly and genome-quality assessment

We randomly subsampled libraries exceeding the target coverage to 120× with Rasusa using seed 42; lower-depth libraries were retained unchanged.[24] We assembled paired reads with SPAdes.[25]

We assessed assembly contiguity and length with QUAST,[26] using a minimum contig length of 500 bp, and estimated completeness and contamination with CheckM. [27]

A similar analysis has been conducted on NTS isolates retrieved from Blantyre waterways, and we adopted their QC metrics for this pipeline (Table S 6).[28]

***Table S 6. QC metrics applied to Salmonella genomes.***

| Metric | Final threshold |
| --- | --- |
| **CheckM completeness** | ≥90% |
| **CheckM contamination** | ≤20% |
| **Contigs ≥500 bp** | ≤500 |
| **N50** | ≥20 kb |
| **Assembly length** | 4·0–5·8 Mb inclusive |

##### 2.14.6 *Salmonella*-specific rescue of mixed libraries

Several libraries contained substantial *Salmonella* sequence but yielded mixed assemblies owing to the abundance of other bacterial species. We therefore implemented a separate rescue workflow that preserved the original outputs.

We considered for first-tier rescue any library that did not already provide a final high-quality genome and had either:

- passed the original *Salmonella* screening gate but failed assembly QC; or
- contained ≥20% but <70% *Salmonella*-clade reads.

We generated per-read Kraken2 classifications and extracted paired reads assigned to taxon 590 or its descendants with KrakenTools. We estimated recoverable depth against a 4·8-Mb target genome and required an estimated depth of at least 30×. Extracted reads exceeding 120× were randomly normalised to 120× with seed 42; lower-depth rescued datasets were retained unchanged.

We repeated SPAdes assembly and the identical QUAST and CheckM assessment. Thus rescue altered the composition of the input reads but not the criteria defining a high-quality genome. We retained compressed per-read Kraken classifications for audit and removed large uncompressed intermediate read files only after successful validation of the normalised paired reads.

##### 2.14.7 Serovar, sequence type and antimicrobial-resistance annotation

We assigned *Salmonella* subspecies, serovar or antigenic profile, and cgMLST type with SISTR.[29] We assigned conventional sequence types with MLST[30] using the Achtman *Salmonella* scheme. We identified antimicrobial-resistance determinants with AMRFinderPlus.[31]

Typing from a mixed original assembly remained provisional where that assembly failed final QC. Where rescue succeeded, typing from the clean rescued assembly superseded the original mixed-assembly call.

##### 2.14.8 Selection of assemblies from paired libraries

Where two high-quality libraries shared a nominal biological-isolate identifier, we first compared subspecies, serovar or antigenic profile, SISTR cgMLST, and Achtman MLST.

We retained both genomic observations when they represented clearly discordant lineages. We compared concordant or incompletely typed pairs by mapping both read sets to the same provisional reference with Snippy and calculating common-core SNP distances with SNP-sites.[32] A distance of $\leq 2$ core SNPs was prespecified solely as a technical-representation reconciliation rule and was never used as a biological transmission threshold.

Three pairs differed by zero, zero and two core SNPs, respectively. For each, we retained the higher-quality assembly. A further three pairs represented distinct lineages, and we retained both assemblies from each pair (Table S 7).

***Table S 7 Isolates with discordant high quality assemblies***

| Nominal isolate | Genomic observation 1 | Genomic observation 2 |
| --- | --- | --- |
| **DEQ172** | subsp. *salamae* ST3262 | Senftenberg ST14 |
| **DEY1AD** | Typhimurium ST313 | Larochelle ST22 |
| **DFA10Q** | Typhimurium ST313 | Amager ST293 |

We interpreted these as multiple high-quality lineages linked to one nominal isolate. The data could not distinguish true co-carriage, mixed culture, differential colony selection, or another laboratory-provenance mechanism.

##### 2.14.9 Final broad phylogeny

We annotated all retained genomes with Prokka using default annotation settings.[33] We constructed a reference-free pangenome with Panaroo [34] using moderate cleaning, removal of invalid genes, gene refinding disabled, a 95% family-identity threshold, a 100% core threshold, and MAFFT alignment.

We extracted variable positions with SNP-sites and calculated the species-wide SNP-distance matrix with `snp-dists`. We inferred the broad maximum-likelihood tree from the full Panaroo core-gene alignment with IQ-TREE,[35] allowing ModelFinder to select the substitution model. We assessed support with 1000 ultrafast-bootstrap and 1000 SH-like approximate likelihood-ratio replicates, using 12 threads and seed 42.

This tree provided phylogenetic context across diverse serovars and subspecies of S. enterica. Given this diversity, we confined recombination masking with Gubbins to comparisons within individual sequence types (sections 2.14.12 and 2.14.13). We did not use species-wide branch lengths or SNP distances to infer recent transmission.

##### 2.14.10 Household lineage-sharing analysis

We defined a repeated household lineage as the same SISTR serovar or antigenic profile and assigned Achtman MLST ST recovered at least twice in one household. We described:

- same-participant recurrence;
- recurrence among different household participants;
- human–environment lineage matches; and
- environmental recurrence.

Sharing a serovar and sequence type does not distinguish direct transmission from exposure to a common source or independent acquisition of a circulating lineage. Connecting lines in the household timelines therefore denote recurrence of a serovar/ST combination and imply neither transmission nor its direction.

##### 2.14.11 Fine-scale ST313 analysis within TiNTS

We analysed the seven high-quality TiNTS Typhimurium ST313 genomes against the D23580 chromosome, FN424405.1, length 4,879,400 bp and SHA256 `b3f76499e9f311dcaf36cc7f02332910357e6bb89e9f3e3e27c22b8950848302`.

We independently mapped the seven *Salmonella*-specific 120× read sets to D23580 with Snippy, created a common reference-coordinate alignment with `snippy-core`, removed the reference sequence, and retained sites callable as A, C, G, or T in every study genome. We calculated raw pairwise core-SNP distances with SNP-sites and `snp-dists`.

The seven-genome alignment contained only one polymorphic core site, precluding identification of clusters of substitutions attributable to recombination. We therefore report unmasked core-SNP distances. We verified the single variant at D23580 position 142,041 directly in the mapped reads. DET188 carried C→A with 133/133 alternate reads in the Snippy call and 121/121 in an independent mpileup; the remaining six genomes retained the reference C allele at high depth.

##### 2.14.12 ST313 bloodstream-lineage context

To contextualise TiNTS ST313 without exceeding local computational resources, we selected a small comparator panel before examining genomic proximity. From the public compilation of Malawian bloodstream ST313 genomes (Pulford and colleagues and Jia and colleagues)[36,37], we selected:

- three L1 temporal anchors;
- ten L2 bloodstream isolates from 2018, prioritising distinct published cluster labels; and
- all nine available Malawian L3 bloodstream isolates.

This yielded 22 prespecified bloodstream comparators and 29 genomes after adding the seven TiNTS isolates.

We mapped all comparator reads to D23580, constructed a common 29-genome alignment, detected and masked recombination with Gubbins 3.4.3, calculated recombination-filtered SNP distances, and inferred an ascertainment-bias-corrected maximum-likelihood tree with IQ-TREE 3.1.3, 1000 ultrafast-bootstrap and 1000 SH-aLRT replicates, and seed 42.

##### 2.14.13 Enteritidis ST11 local and clade context

The final high-quality dataset contained one Enteritidis ST11 genome, DEX13M. We mapped DEX13M and its comparators against the P125109 chromosome AM933172.1, length 4,685,848 bp and SHA256 `6c477551f383ed350533905ea00799ad49572c891df63dd53a0eaeaa603e48ec`.

The final contextual dataset comprised:

- DEX13M from TiNTS human stool in 2024;
- seven ST11 isolates recovered from environmental waters in Blantyre in 2019–20 by Rigby and colleagues;[28] and
- five established clade anchors: two Global Epidemic, two Central/Eastern African, and one West African representative.

Each Rigby biological isolate had two technical Illumina runs from one sequencing library. We independently validated all 14 run pairs by ENA byte count, MD5 and gzip integrity, then concatenated R1 with R1 and R2 with R2 for each biological isolate, producing seven biological-isolate read pairs.

We mapped all 13 genomes to P125109, created a common callable-core alignment, detected and masked recombination with Gubbins, calculated filtered core-SNP distances, and inferred an ascertainment-bias-corrected IQ-TREE phylogeny with 1000 ultrafast-bootstrap and 1000 SH-aLRT replicates.

P125109 and A1636 represented the Global Epidemic population; CP255 and D7795 represented the Central/Eastern African population. The seven local environmental genomes and their accession metadata came from the Blantyre environmental-surveillance study.[28]

##### 2.14.14 Reproducibility and provenance

All workflows used scripted, fail-fast execution; explicit input, output and row-count checks; software and database pinning; SHA256 manifests; and separate output roots for rescue and lineage-specific analyses. Docker images for Snippy, Prokka and Panaroo were pinned by digest. The final high-quality-genome manifest had SHA256:

```
1895c147121f8af03d13cea35048accc3740eb5140a48cfc6ce86725af81074c
```

The final broad tree contained all 56 expected tips and no unexpected tips. The 56-genome core alignment contained 3,099,379 columns and the SNP alignment 216,374 variable positions.

The complete pipeline, configuration files, environment specifications, R scripts, accession manifests and provenance records will be released through GitHub and archived as a versioned Zenodo release.

### 3: Supplementary results

#### 3.1 Recruitment, follow-up and sampling completeness

A total of 131 households were screened, of which 76 (58.0%) were enrolled between 13 November 2023 and 27 May 2024.. A total of 336 participants were enrolled from the 76 households.

In total, 4,414 stool samples were collected. Of these, 4,387 were collected within the scheduled period of follow-up, with the remainder collected at follow-up serology visits. The expected number of scheduled stool-collection visits was 5,087, giving completeness of 4,387/5,087 (86.2%). The median number of stools collected per participant was 13. Participants contributed 9,393 person-days of follow-up within the protocol-defined observation window. Median follow-up duration per participant was 27 days (IQR 26–28).

Across 336 participants, 9,850 person-days of alternate-day stool sampling were observed in the episode-analysis dataset.

Model A included all 336 participants. Model B was fitted to 322 participants residing in 75 households after exclusion of the 14-participant household. The first-event Cox model contained 125 observed-onset first episodes and 6,957 person-days. The recurrent-event model contained 166 eNTS episodes: 125 first events and 41 recurrent events.

#### 3.2 PCR positivity

266/4,414 (6.0%) DNA extracts from selenite inoculated with human stool were PCR-positive. At participant level, 158/336 (47.0%) participants had at least one PCR-positive sample during follow-up. At household level, 64/76 households (84.2%) had at least one PCR-positive sample among any household resident during follow-up. Among these PCR-positive households, 47/64 (73.4%) had multiple PCR-positive participants, while 17/64 (26.6%) had a single PCR-positive participant.

Among the 158 PCR-positive participants, 99 (62.7%) had a single PCR-positive stool and 59 (37.3%) had more than one. Of those with repeated positivity, 34 participants had two positive stools, 15 had three, three had four, one had five, five had six, and one participant had seven PCR-positive stools during follow-up.

42/4,414 (0.95%) stool samples were positive by culture. These were obtained from 33 participants from 24 unique households. Culture-confirmed NTS presence was therefore detected in 9.8% of participants and 31.6% of households.

#### 3.3 Derivation of the primary PCR Ct threshold

Twenty-nine culture-positive stool isolates confirmed as *Salmonella* by whole-genome sequencing and successfully linked to the corresponding stool-enrichment PCR result had a finite Ct value. Confirmed-positive Ct values ranged from 14.6 to 34.6, with a mean of 23.1 (SD 4.8) and median of 22.1. A diagrammatic representation of the Ct calibration is given in Figure S 6.

The log-normal model was the most conservative distributional assumption, giving a 90% posterior upper bound of Ct 37.076. The Normal and Gamma estimates were lower. Ct 37.1 was therefore used as the operational threshold. At this threshold, posterior support for encompassing at least 97.5% of the confirmed-positive Ct distribution was 98.6% under the Normal model, 90.1% under the log-normal model, and 94.5% under the Gamma model.

At Ct 37.1, PPA was 72.5% and NPA was 94.6%. Neither quantity should be interpreted as diagnostic sensitivity or specificity because stool culture was not considered a perfect reference standard. Leave-one-out analysis showed that the upper-tail inference was not determined by a single confirmed-positive observation.

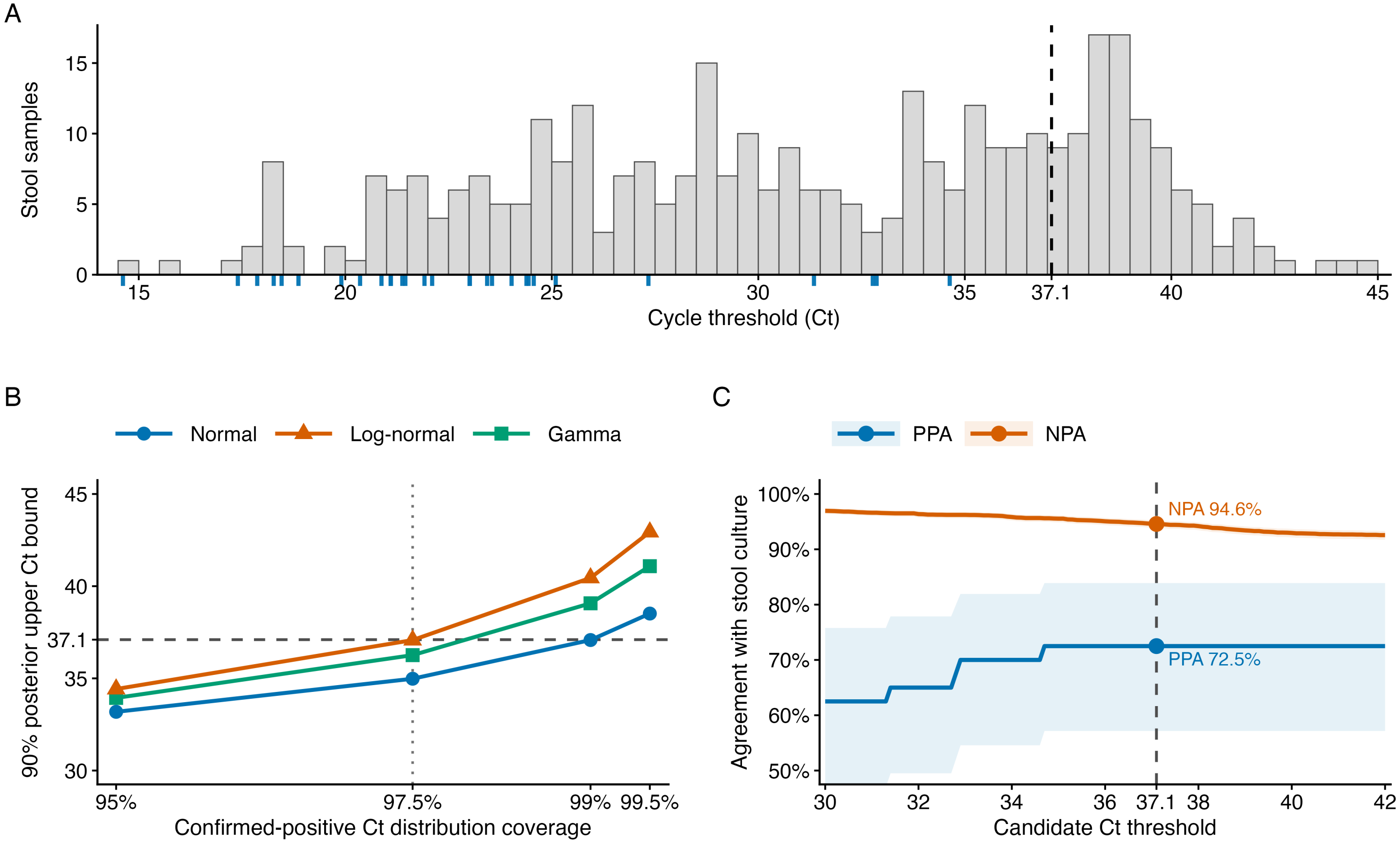

***Figure S 6 Calibration of the stool PCR Ct threshold and agreement with stool culture***

***Panel A*** *shows the observed stool-PCR Ct distribution and the culture-positive, WGS-confirmed* Salmonella *samples used for calibration.* ***Panel B*** *shows 90% posterior upper Ct bounds under Normal, log-normal and Gamma assumptions.* ***Panel C*** *shows positive and negative percent agreement with stool culture across candidate Ct thresholds; these are agreement measures rather than estimates of diagnostic sensitivity or specificity*

#### 3.4 PCR-detected carriage episodes

Across 336 participants, 9,850 person-days of alternate-day stool sampling were observed. The 266 positive PCR tests formed 199 possible episodes of PCR positivity. Of these, 166 had an onset bounded by two consecutive negative PCR tests and were therefore included in survival models. 126 also had an offset bounded by two observed PCR-negative tests occurring during follow-up and were therefore fully observed eNTS episodes. The other 40 onset-observed episodes were right censored. The 126 fully observed eNTS episodes occurred in 109 participants, while the 166 onset-observed episodes comprised 125 first events and 41 recurrent events.

The 126 fully observed eNTS episodes comprised a total of 380 person-days. Mean episode duration was 3 days (95% CI 2.4–3.8); median episode duration was 2 days (95% CI 2.0–2.0).

#### 3.5 Incidence, prevalence and duration

1,313 person-days of follow-up were excluded because they encompassed periods in which participants were not at risk of an incident eNTS episode. These comprised periods in which an eNTS episode, as defined, was already taking place, as well as episode-boundary periods during which a further episode could not occur. This resulted in 8,537 person-days at risk. Incidence was therefore 126/8,537, or 14.76 eNTS episodes per 1,000 person-days at risk (95% CI 11.49–18.15). This is equivalent to 41.3 eNTS episodes per 100 participants over a 28-day follow-up period (95% CI 32.2–50.8).

8,917 evaluable person-days were available for prevalence calculations, comprising time at risk and time spent within eNTS episodes, but excluding episode-boundary periods. Prevalence was therefore 380 days within 8,917, or 4.26% (95% CI 3.00–5.83%).

Age-specific estimates did not show statistically evident differences in eNTS incidence, with a trend towards fewer eNTS episodes occurring in children <5 years compared with older age groups (incidence-rate ratio 0.68, 95% CI 0.36–1.18, $p=0.21$).

#### 3.6 Poisson sensitivity analysis of recurrent episodes

The analysis reproduced the primary incidence estimate of 126 completed episodes during 8537 person-days at risk (14·76 per 1000 person-days). The observed distribution was 225 participants with no completed episode, 93 with one, 15 with two, and one with ≥3 episodes, compared with Poisson expectations of 230·6, 84·0, 16·7, and 2·7, respectively.

There was no evidence of excess within-person recurrence. Sixteen participants had ≥2 completed episodes compared with 19·5 expected under the fitted model (one-sided simulation $p=0·83$); 17 recurrent episodes occurred after the first compared with 22·6 expected ($p=0·88$). The homogeneous Poisson model did not describe the overall event-count distribution well (simulation-based goodness-of-fit $p<0·001$), consistent with heterogeneity in acquisition risk. Importantly, this departure was not attributable to an excess of recurrent episodes. These findings provide no population-level evidence that frequent recrudescence or intermittent shedding explains the observed recurrent episodes.

#### 3.7 Household structure

The median household size was 6 residents (interquartile range 5–7), with a range from 4 to 14 individuals. The mean household size was 6.0 (SD 1.9). 63/76 (82.9%) households comprised two generations (parents or equivalent and children), while 13/76 (17.1%) contained three generations (grandparents or equivalent, parents or equivalent, and children).

#### 3.8 Asset ownership

A summary of the assets owned by households is presented in Figure S 7

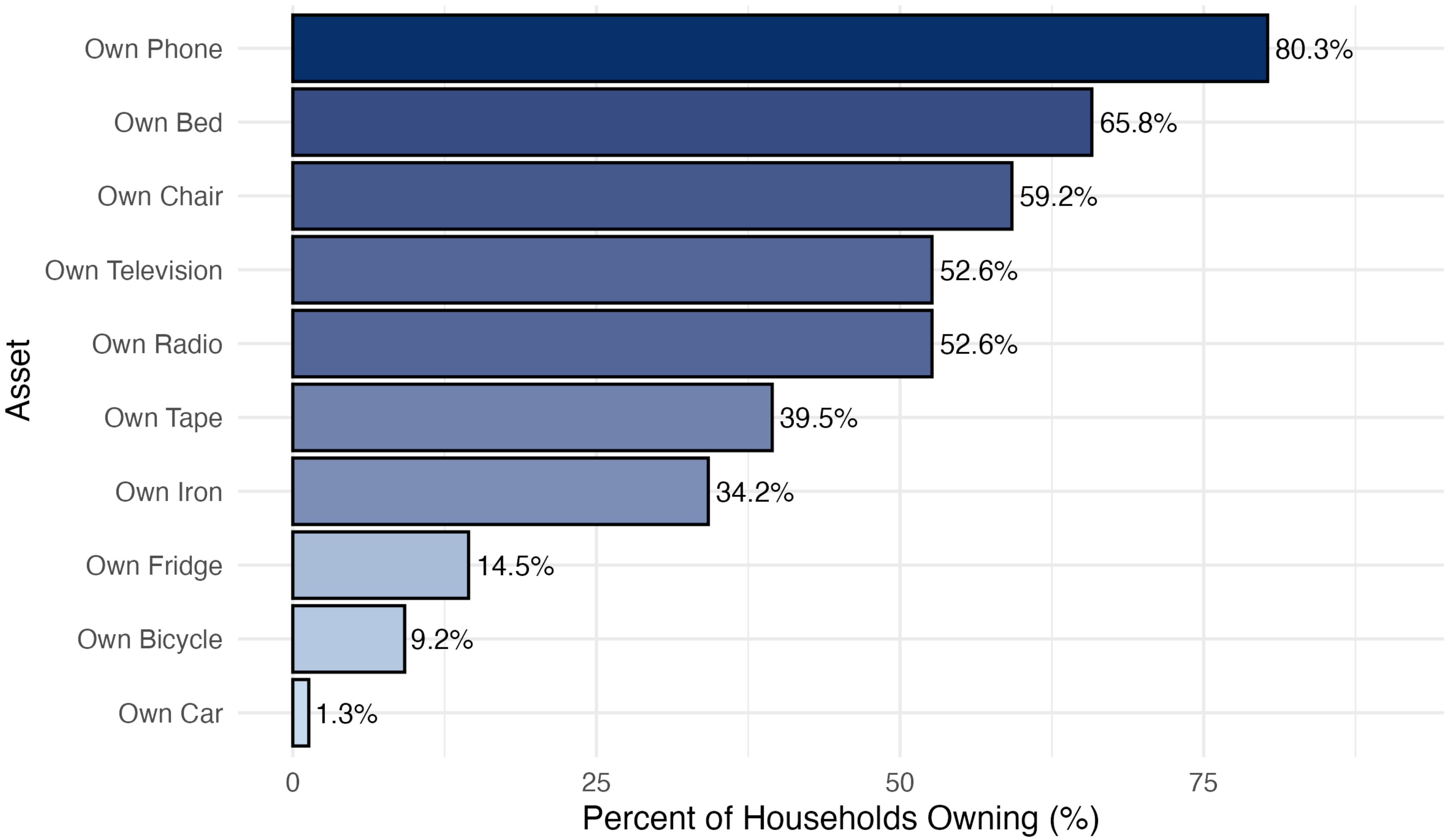

***Figure S 7 Proportion of households reporting ownership of at least one of the listed assets***

#### 3.9 Household wealth

The first principal component (PC1) captured 26.5% of the within-cohort variation, compared with 10.3% for PC2 and 9.0% for PC3, with eigenvalues of 4.24, 1.65 and 1.44, respectively. 15/16 variables loading on PC1 were positively distributed, i.e. in alignment with a priori assumptions about directionality and ordering.

The factors that contributed to the wealth index and their relative contributions are shown in Figure S 8.

Figure S 9 shows a scree plot comparing eigen values between real and simulated responses for potential wealth index variables.

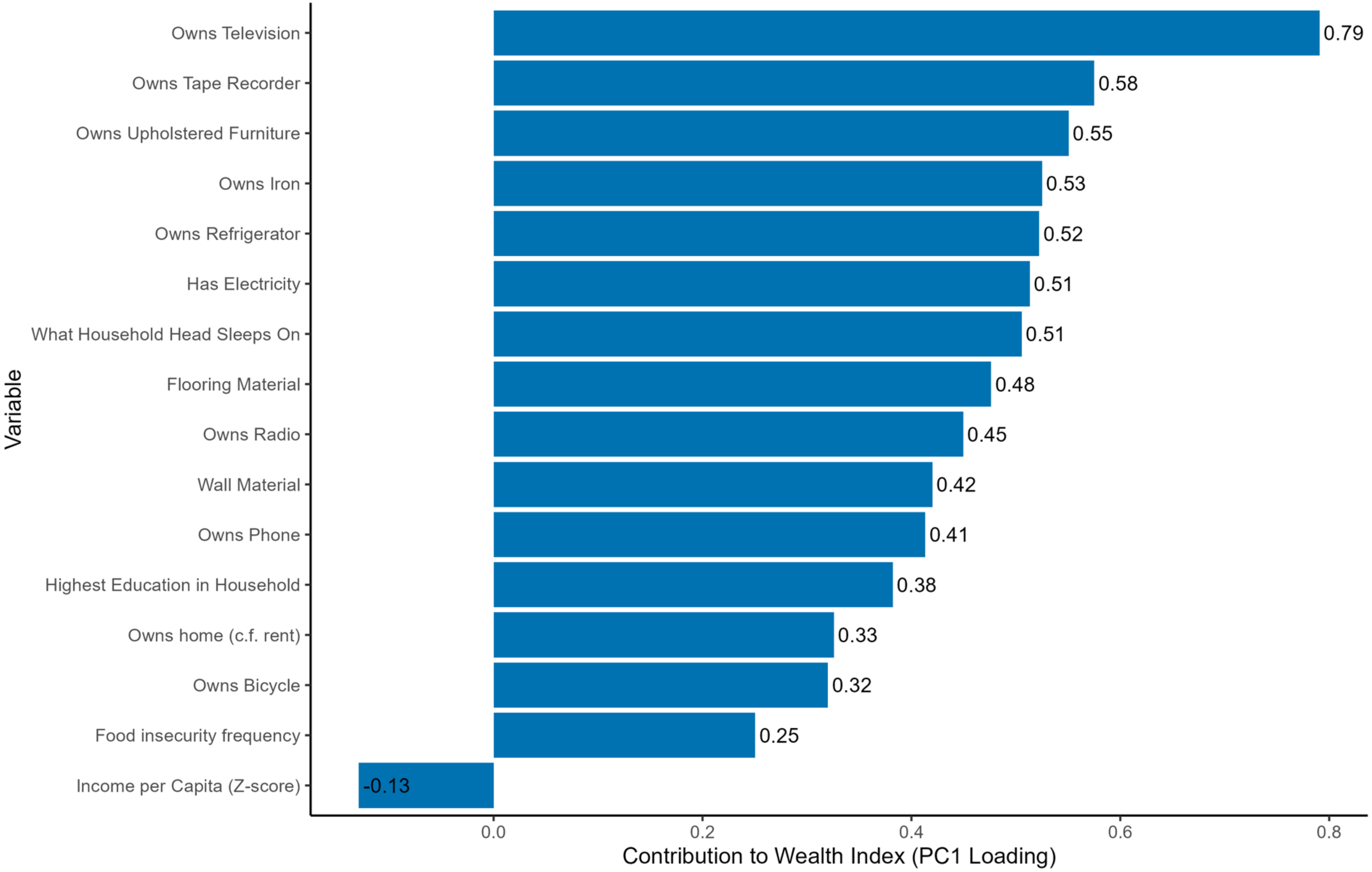

***Figure S 8 Loadings of household level SES indicators onto the first principal component, and forming the household-level wealth index***

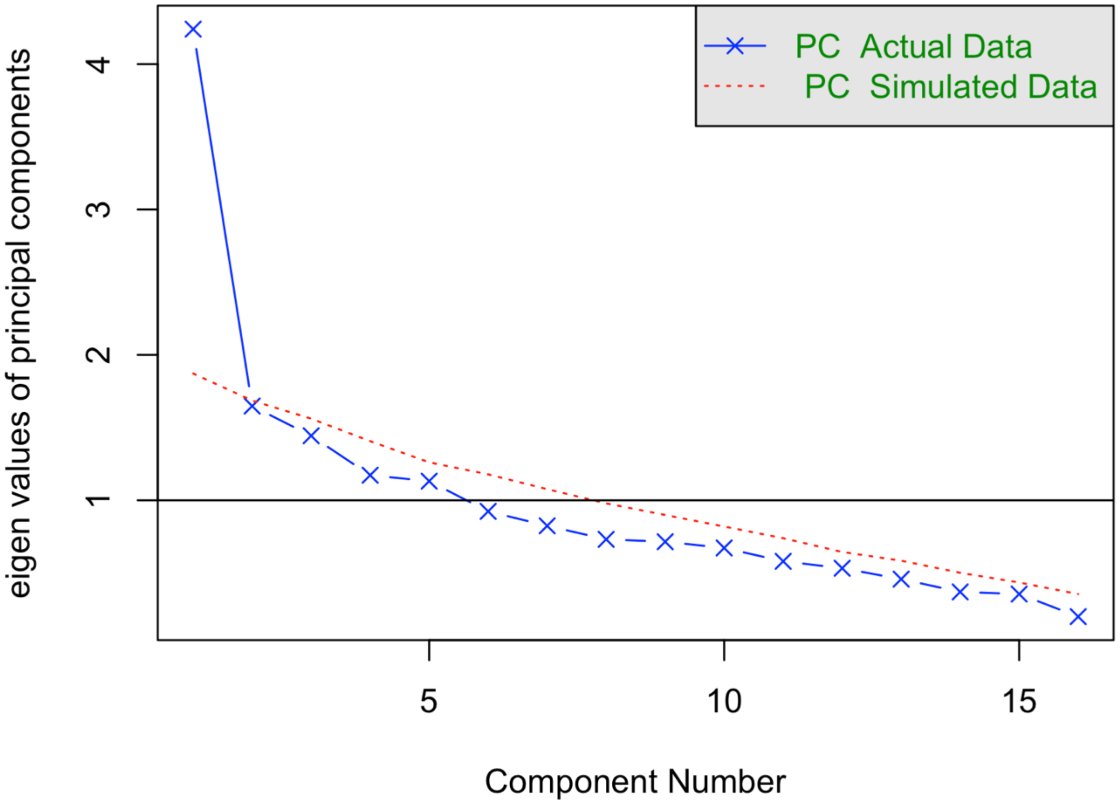

***Figure S 9 Scree plot comparing eigenvalues between real and simulated responses for the same predictor variables used to construct the wealth index.***

.

#### 3.10 Selection of candidate variables

##### 3.10.1 Expert panel assessment

The panel agreed to retain 20 household-level variables from CRF A and 29 individual-level variables from CRF B as candidate predictors. Thus, 49 candidate variables entered the elastic-net Cox variable-selection model. Twenty-seven household-level variables were designated household-level SES indicators and therefore entered the PCA analysis to construct the wealth index. The retained household, individual and socioeconomic-status variables are listed in Table S 8, Table S 9, and Table S 10, respectively.

***Table S 8 Variables retained from CRFA after expert panel discussion***

| Domain | Variable name | Variable or construct | Coding / observed values |
| --- | --- | --- | --- |
| **Linkage** | hhid | Household identifier | Character ID |
| **Household composition** | hh_visitors | Visitors sleeping in the household during the preceding month | Yes / No |
| **Socioeconomic and housing** | hh_floor | Household floor finish | Cement; sand/soil; tile |
| **Sanitation** | hh_type | Type of household toilet | Flush/pour-flush to septic tank; pit latrine with slab and cover; pit latrine with slab only; pit latrine with soil/wood floor; public toilet |
| **Water source** | hh_sourceofwater | Main household source of drinking water | Piped into dwelling; piped outside dwelling; public tap/standpipe; tube well/borehole; unprotected well/spring |
| **Water treatment** | hh_watertreated | Household drinking water ever treated | Yes / No |
| **Water source** | hh_washing | Main water source used for washing utensils | Piped into dwelling; piped outside dwelling; public tap/standpipe; tube well/borehole; unprotected well/spring; river water |
| **Water source** | hh_bathing | Main household water source used for bathing | Bottled water; piped into dwelling; piped outside dwelling; public tap/standpipe; tube well/borehole; unprotected well/spring |

| | | | |
| --- | --- | --- | --- |
| **Hand hygiene** | before_eatn | Household members wash their hands before eating | Yes / No |
| **Hand hygiene** | before_prepfood | Household members wash their hands before preparing food | Yes / No |
| **Hand hygiene** | after_toilet | Household members wash their hands after using the toilet | Yes / No |
| **Hand hygiene** | lookn_dirty | Household members wash their hands when they look dirty | Yes / No |
| **Environmental exposure** | hh_rainwater | Standing water present around the household | Yes / No |
| **Environmental exposure** | hh_flood | Area around the household floods at any time | Yes / No |
| **Environmental exposure** | hh_riverwater | Household members ever come into contact with river water | Yes / No |
| **Food hygiene** | eat_straight | Fruit or vegetables eaten directly after purchase from the market | Yes / No |
| **Food hygiene** | peel_skin | Fruit or vegetables peeled before eating | Yes / No |
| **Food sharing** | normally_eat | Usual household eating arrangement | Shared plates; separate plates |
| **Food storage** | perishable_food | Usual storage of perishable food | Refrigerator; dark cupboard; container; left on surfaces; eaten on the same day |
| **Animal exposure** | keep_animals | Household keeps animals | Yes / No |

***Table S 9 Variables retained from CRF B after expert panel discussion***

| Domain | Variable name | Variable or construct | Coding / observed values |
| --- | --- | --- | --- |
| **Linkage** | hhid | Household identifier | Character ID |
| **Linkage** | pid | Participant identifier | Character ID |
| **Education / child activity** | attend_school | Participant currently attends school | Yes / No |
| **Socioeconomic / education** | readnwrite | Participant able to read and write in English or Chichewa | Yes / No |
| **Mobility** | dys_leav_day | Number of days | 0–7 days |

| | | | |
| --- | --- | --- | --- |
| | | participant left the house during the preceding week | |
| **Mobility** | dys_leav_evn | Number of times participant left the house in the evening during the preceding week | 0–7 times |
| **Mobility** | leav_ndirnd | Frequency with which the participant leaves Ndirande | Every day; at least once a week; at least once a month; at least once a year; never |
| **Mobility / transport** | use_public_tpt | Frequency with which the participant uses public transport | Every day; at least once a week; at least once a month; at least once a year; never |
| **Time at home** | hrs_spentnhouse | Hours spent inside the house from midnight to midnight on the previous day | >20 hours; 14–19 hours; 9–13 hours; 5–8 hours; <5 hours |
| **Contact** | cls_contactnum | Number of close contacts from midnight to midnight on the previous day | Numeric count |
| **Household contact** | sleep_next | Number of people the participant slept next to on the previous night | Numeric count |
| **Social mixing** | attend_worship | Participant attends a place of worship | Yes / No |
| **Social mixing** | goto_market | Participant ever goes to the market | Yes / No |
| **Social mixing** | attend_bar | Participant ever attends a bar or disco | Yes / No |
| **Food exposure** | eat_atcafe | Participant ever eats at a café or restaurant | Yes / No |
| **Social mixing** | visit_friend | Participant visits friends | Yes / No |
| **Diet** | eat_meat | Participant eats meat | Yes / No |
| **Diet** | eat_meatfreq | Frequency with which participant eats meat | Every day; at least once a week; at least once a month; at least once a year |
| **Diet** | eat_fish | Participant eats fish | Yes / No |
| **Diet** | eat_fishfreq | Frequency with which participant eats fish | Every day; at least once a week; at least once a month |
| **Adult behaviour** | smoke | Participant smokes tobacco | Yes / No |
| **Adult behaviour** | drink_alcohol | Participant drinks alcohol | Yes / No |
| **Clinical / immunological** | hiv_status | Participant HIV status | Reactive; non-reactive; unknown |
| **Medication** | cotrim | Participant takes co-trimoxazole preventive therapy | Yes / No |
| **Medication** | take_medication | Participant takes any | Yes / No |

| | | | |
|---|---|---|---|
| | | medication | |
| **Antibiotic exposure** | take_antib | Participant took antibiotics | Yes / No |
| **Antibiotic exposure** | antib4wks | Participant took antibiotics during the preceding 4 weeks | Yes / No |
| **Demographic** | age_yr | Age (years) | Numeric |
| **Demographic** | sex | Sex | Numeric coding: 1 / 2 |

***Table S 10 Variables retained as indicative of socioeconomic status / wealth after expert panel discussion***

| Variable name | Retained | Wealth indicator | Variable class | Number of unique values |
|---|---|---|---|---|
| **hh_totalnum** | No | Yes | Numeric | 9 |
| **hh_totalnum_find** | No | Yes | Numeric | 5 |
| **pple_receivsalary** | No | Yes | Numeric | 10 |
| **pple_salarymon** | No | Yes | Numeric | 24 |
| **highest_education** | No | Yes | Character | 5 |
| **hh_sleepon** | No | Yes | Character | 8 |
| **hh_owntape** | No | Yes | Character | 2 |
| **hh_ownchair** | No | Yes | Character | 2 |
| **hh_owniron** | No | Yes | Character | 2 |
| **own_ret** | No | Yes | Character | 2 |
| **hh_ownacar** | No | Yes | Character | 2 |
| **hh_ownaradio** | No | Yes | Character | 2 |
| **hh_ownphone** | No | Yes | Character | 2 |
| **hh_owntelevision** | No | Yes | Character | 2 |
| **hh_ownbicycle** | No | Yes | Character | 2 |
| **hh_ownfefregerator** | No | Yes | Character | 2 |
| **hh_month** | No | Yes | Character | 3 |
| **hh_insurance** | No | Yes | Character | 1 |
| **hh_rooms** | No | Yes | Numeric | 4 |
| **hh_walls** | No | Yes | Character | 3 |
| **hh_roof** | No | Yes | Character | 1 |
| **hh_floor** | Yes | Yes | Character | 3 |
| **public_toilet** | No | Yes | Character | 1 |
| **hh_members** | No | Yes | Character | 2 |
| **hh_fuel** | No | Yes | Character | 4 |
| **hh_lights** | No | Yes | Character | 2 |
| **hh_electricity** | No | Yes | Character | 2 |

##### 3.10.2 Elastic net variable selection

The 12 variables selected by elastic-net Cox regression, and the number of models in which these were selected in the bootstrapped sensitivity analysis, are reported in Table

S 11**.** Nine of 12 predictor-variable groupings were selected in 100% of model iterations; the remaining three were selected in 57%.

***Table S 11 Elastic net variable selection outputs***

| **Final Cox model term** | **Percentage of bootstrap model iterations selected** |
| --- | --- |
| **Close contacts in preceding day** | 100% |
| **Days left house in preceding week** | 100% |
| **Eats at a café** | 100% |
| **Frequency of fish consumption** | 100% |
| **Self-reported hours spent inside the house** | 100% |
| **Meat consumption frequency** | 100% |
| **Food storage method** | 100% |
| **Water source used to wash utensils** | 100% |
| **Drinking water source** | 100% |
| **Hand hygiene index** | 57% |
| **Frequency of leaving Ndirande** | 57% |
| **Household water treatment** | 57% |

#### 3.11 Epidemiological association analyses

##### 3.11.1 First-event analysis

125 eNTS episodes with observed onset contributed to the first eNTS event Cox proportional hazards model and a total of 6,957 person-days contributed to the analysis.

Washing utensils in piped water as opposed to unpiped water was associated with reduced first eNTS event hazard (HR 0.32, 95% CI 0.13–0.76, $p=0.010$). Eating food in a café (ever versus never) was associated with decreased eNTS first-event hazard (HR 0.25, 95% CI 0.07–0.84, $p=0.025$). For each additional day that participants reported having left the house in the preceding week, eNTS hazards rose by 1.14 (95% CI 1.03–1.26, $p=0.011$). For each additional close contact that participants reported having experienced in the preceding 24 hours, eNTS first-episode hazards rose by 1.02 (95% CI 1.00–1.03, $p=0.019$).

Full hazard ratio estimates are reproduced in Table S 12.

***Table S 12 Outputs of first-event eNTS Cox proportional hazards model, using all variables retained from elastic net selection step and the prespecified confounding variables.***

| Exposure domain | Variable | Hazard ratio (95% CI) | p-value |
| --- | --- | --- | --- |
| **Water / WASH** | Piped drinking water (vs non-piped) | 1.52 (0.81–2.83) | 0.19 |
| **Water / WASH** | Piped water for washing utensils (vs non-piped) | 0.32 (0.13–0.76) | 0.010 |
| **Water / WASH** | Household water treatment | 1.56 (0.82–3.00) | 0.18 |
| **Water / WASH** | Hand hygiene index | 1.11 (0.36–3.37) | 0.86 |
| **Food-related exposures** | Refrigerated food storage (vs unrefrigerated) | 1.18 (0.48–2.92) | 0.71 |
| **Food-related exposures** | Regular meat consumption (vs rare) | 1.54 (0.99–2.41) | 0.055 |
| **Food-related exposures** | Regular fish consumption (vs rare) | 0.68 (0.39–1.18) | 0.17 |
| **Food-related exposures** | Eating food in a cafe | 0.25 (0.07–0.84) | 0.025 |
| **Mobility and social contact** | Regularly leaving the local area (vs rarely) | 0.61 (0.30–1.23) | 0.17 |
| **Mobility and social contact** | Days the participant reported leaving their house in the preceding week (per additional day) | 1.14 (1.03–1.26) | 0.011 |
| **Mobility and social contact** | Number of close contacts (per single reported contact) | 1.02 (1.00–1.03) | 0.019 |
| **Mobility and social contact** | Hours spent in the home (per unit) | 0.95 (0.91–1.01) | 0.082 |
| **Pre-specified confounders** | Age (years) | 1.00 (0.99–1.02) | 0.65 |
| **Pre-specified confounders** | Male (vs female) | 1.26 (0.78–2.04) | 0.35 |
| **Pre-specified confounders** | Household wealth index | 1.23 (0.93–1.64) | 0.15 |

##### 3.11.2 Recurrent-event analysis

166 eNTS episodes contributed to the recurrent-event Andersen-Gill Cox proportional hazards model. 125 were first events and 41 were recurrent events.

As with the first-event model, eNTS hazard rose with each additional day that participants reported having left their house in the preceding week (HR per day 1.10, 95% CI 1.04–1.16, $p<0.001$). Eating at a café (ever versus never) was associated with reduced eNTS hazard (HR 0.42, 95% CI 0.21–0.85, $p=0.015$). A composite measure of hand hygiene showed a decreased association with eNTS hazard (HR 0.29, 95% CI 0.14–0.60, $p<0.001$). Consuming fish regularly, as opposed to rarely, was associated with decreased eNTS hazard (HR 0.59, 95% CI 0.41–0.84, $p=0.0039$).

Full model outputs for the recurrent event analysis are reproduced in Table S 13.

***Table S 13 Outputs of recurrent-event eNTS Cox proportional hazards (Andersen-Gill) model, using all variables retained from elastic net selection step and the prespecified confounding variables.***

| Exposure domain | Variable | Hazard ratio (95% CI) | p-value |
| --- | --- | --- | --- |
| **Water / WASH** | Piped drinking water (vs non-piped) | 0.78 (0.56–1.10) | 0.16 |
| **Water / WASH** | Piped water for washing utensils (vs non-piped) | 0.78 (0.43–1.43) | 0.43 |
| **Water / WASH** | Household water treatment | 1.21 (0.84–1.74) | 0.30 |
| **Water / WASH** | Hand hygiene index | 0.29 (0.14–0.60) | <0.001 |
| **Food-related exposures** | Refrigerated food storage (vs unrefrigerated) | 1.47 (0.89–2.42) | 0.14 |
| **Food-related exposures** | Regular meat consumption (vs rare) | 0.81 (0.61–1.08) | 0.16 |
| **Food-related exposures** | Regular fish consumption (vs rare) | 0.59 (0.41–0.84) | 0.0039 |
| **Food-related exposures** | Eating food in a cafe | 0.42 (0.21–0.85) | 0.015 |
| **Mobility and social contact** | Regularly leaving the local area (vs rarely) | 1.33 (0.88–2.01) | 0.18 |
| **Mobility and social contact** | Days the participant reported leaving their house in the preceding week (per additional day) | 1.10 (1.04–1.16) | <0.001 |
| **Mobility and social contact** | Number of close contacts (per single reported contact) | 1.00 (0.99–1.01) | 0.58 |
| **Mobility and social contact** | Hours spent in the home (per unit) | 1.00 (0.96–1.03) | 0.86 |
| **Pre-specified confounders** | Age (years) | 1.00 (0.99–1.01) | 0.63 |
| **Pre-specified confounders** | Male (vs female) | 1.24 (0.91–1.71) | 0.17 |
| **Pre-specified confounders** | Household wealth index | 1.08 (0.89–1.30) | 0.44 |

##### 3.11.3 Univariable / multivariable screening

Variables associated with modification of eNTS hazard identified through univariable analyses mapped broadly to those retained by elastic-net variable selection. A related set of variables were associated with eNTS hazard in the multivariable screening model;

however, due to the number of variables included, this model produced huge hazard-ratio estimates with wide confidence intervals, indicating overfitting.

The outputs from the univariable models are reproduced in Table S 14. For the sake of brevity, the grossly overfitted multivariable outputs are not reproduced ehre but are available on request from the corresponding author.

***Table S 14 Model outputs for the univariable Cox models***

| Domain | Predictor | Label | HR (95% CI) | p value |
| --- | --- | --- | --- | --- |
| **Water** | water_piped_inside | Piped drinking water inside dwelling | 0.98 (0.43–2.23) | 0.96 |
| **Water** | water_piped_outside | Piped drinking water outside dwelling | 0.98 (0.48–1.99) | 0.95 |
| **Water** | water_borehole | Borehole drinking water | 5.00 (2.19–11.42) | <0.01 |
| **Water** | water_unprotected | Unprotected drinking water source | 2.43 (1.35–4.35) | <0.01 |
| **Utensils** | utensil_piped_inside | Piped water inside dwelling for washing utensils | 1.49 (0.59–3.72) | 0.40 |
| **Utensils** | utensil_piped_outside | Piped water outside dwelling for washing utensils | 0.29 (0.11–0.77) | 0.01 |
| **Utensils** | utensil_river | River water for washing utensils | 2.48 (1.08–5.71) | 0.03 |
| **Utensils** | utensil_borehole | Borehole water for washing utensils | 2.51 (1.05–6.01) | 0.04 |
| **Utensils** | utensil_unprotected | Unprotected water source for washing utensils | 1.01 (0.44–2.28) | 0.99 |
| **Bathing** | bathe_bottled | Bottled water for bathing | 0.57 (0.18–1.81) | 0.34 |
| **Bathing** | bathe_piped_inside | Piped water inside dwelling for bathing | 0.75 (0.30–1.86) | 0.54 |
| **Bathing** | bathe_piped_outside | Piped water outside dwelling for bathing | 0.61 (0.26–1.41) | 0.24 |
| **Bathing** | bathe_borehole | Borehole water for bathing | 0.80 (0.22–3.00) | 0.74 |
| **Bathing** | bathe_unprotected | Unprotected water source for bathing | 1.83 (0.90–3.72) | 0.10 |
| **Food storage** | food_container | Perishable food stored in a container | 1.78 (0.95–3.32) | 0.07 |
| **Food storage** | food_refrigerator | Perishable food stored in a refrigerator | 0.80 (0.35–1.81) | 0.59 |
| **Food storage** | food_cupboard | Perishable food stored in a cupboard | 0.34 (0.21–0.55) | <0.01 |
| **Food storage** | food_surfaces | Perishable food left on surfaces | 0.93 (0.38–2.29) | 0.87 |
| **Transport** | tpt_year | Public transport used yearly | 1.24 (0.68–2.26) | 0.49 |
| **Transport** | tpt_month | Public transport used monthly | 1.28 (0.77–2.12) | 0.35 |
| **Transport** | tpt_week | Public transport used weekly | 0.83 (0.45–1.50) | 0.53 |
| **Transport** | tpt_daily | Public transport used daily | 0.61 (0.16–2.29) | 0.47 |
| **Leaving Ndirande** | ndir_year | Leaves Ndirande yearly | 0.95 (0.56–1.61) | 0.84 |
| **Leaving Ndirande** | ndir_month | Leaves Ndirande monthly | 1.35 (0.83–2.21) | 0.23 |

| | | | | |
|---|---|---|---|---|
| **Leaving Ndirande** | ndir_week | Leaves Ndirande weekly | 0.59 (0.29–1.17) | 0.13 |
| **Leaving Ndirande** | ndir_daily | Leaves Ndirande daily | 0.57 (0.20–1.60) | 0.29 |
| **Meat consumption** | meat_month | Meat consumed monthly | 1.17 (0.72–1.89) | 0.53 |
| **Meat consumption** | meat_year | Meat consumed yearly | 0.42 (0.11–1.57) | 0.20 |
| **Meat consumption** | meat_daily | Meat consumed daily | 1.95 (0.82–4.64) | 0.13 |
| **Meat consumption** | meat_never | Meat never consumed | 0.65 (0.08–5.27) | 0.68 |
| **Fish consumption** | fish_month | Fish consumed monthly | 0.67 (0.13–3.59) | 0.64 |
| **Fish consumption** | fish_daily | Fish consumed daily | 0.64 (0.36–1.13) | 0.12 |
| **Fish consumption** | fish_never | Fish never consumed | Not estimable | — |
| **Other** | is_adult | Adult participant | 1.16 (0.64–2.09) | 0.62 |
| **Other** | is_child | Child participant | 0.86 (0.48–1.55) | 0.62 |
| **Other** | days_out_day_z | Days leaving the house during daytime, per SD | 1.63 (1.22–2.18) | <0.01 |
| **Other** | days_out_eve_z | Days leaving the house during the evening, per SD | 1.19 (0.94–1.50) | 0.15 |
| **Other** | cls_contactnum_z | Number of close contacts, per SD | 1.36 (1.13–1.65) | <0.01 |
| **Other** | sleep_next_z | People sleeping next to participant, per SD | 0.98 (0.79–1.20) | 0.81 |
| **Other** | attend_worship | Attends a place of worship | 0.91 (0.35–2.35) | 0.84 |
| **Other** | goto_market | Goes to the market | 1.26 (0.81–1.95) | 0.31 |
| **Other** | eat_atcafe | Eats at a café | 0.31 (0.09–1.04) | 0.06 |
| **Other** | attend_bar | Attends a bar | 0.82 (0.34–1.99) | 0.66 |
| **Adults only** | smoke_adult | Adult participant smokes | 0.70 (0.15–3.25) | 0.65 |
| **Adults only** | drink_alcohol_adult | Adult participant drinks alcohol | 0.81 (0.32–2.04) | 0.65 |
| **Children only** | attend_school_child | Child participant attends school | 0.71 (0.34–1.45) | 0.34 |
| **Other** | hiv_reactive | Reactive HIV status | 0.95 (0.26–3.51) | 0.94 |
| **Other** | hiv_unknown | Unknown HIV status | 1.19 (0.62–2.28) | 0.60 |
| **Other** | toilet_type_binary | Improved toilet type | 1.39 (0.72–2.70) | 0.33 |
| **Water** | water_treated | Household drinking water treated | 1.66 (0.83–3.33) | 0.15 |

| | | | | |
|---|---|---|---|---|
| **Other** | hand_index_z | Handwashing index, per SD | 1.28 (0.99–1.66) | 0.06 |
| **Other** | veg_handling_index_z | Fruit and vegetable handling index, per SD | 1.06 (0.83–1.34) | 0.65 |
| **Other** | standing_rainwater | Standing water around the household | 1.32 (0.72–2.43) | 0.37 |
| **Other** | flood_last_year | Household area flooded during preceding year | 2.20 (0.90–5.40) | 0.08 |
| **Other** | shared_plates | Household members share plates | 0.80 (0.48–1.32) | 0.38 |
| **Other** | river_water_contact | Contact with river water | 1.38 (0.75–2.53) | 0.30 |
| **Other** | hard_floor | Household has a hard floor | 0.70 (0.32–1.52) | 0.37 |
| **Other** | keep_animals | Household keeps animals | 0.74 (0.33–1.68) | 0.48 |
| **Other** | hh_visitors | Visitors slept in household during preceding month | 0.57 (0.28–1.17) | 0.13 |
| **Other** | river_distance_z | Distance from household to river, per SD | 0.81 (0.62–1.06) | 0.12 |
| **Other** | hours_in_house_z | Hours spent in house, per SD | 0.78 (0.60–1.03) | 0.08 |

#### 3.12 Hidden Markov modelling

##### 3.12.1 Model A

Model A estimated that latent eNTS colonisation was frequent and of short duration. The median posterior per-day probability of acquisition was 2.8% (95% CrI 2.1–3.5%). The median posterior per-day probability of clearing latent infection was 44.9% (95% CrI 37.6–52.6%). This corresponds to a mean latent eNTS colonisation duration of 2.23 days (95% CrI 1.90–2.66 days). The estimated probability of latent infection at enrolment was 4.7% (95% CrI 2.8–7.3%). Full model estimates are reproduced in Table S 15.

***Table S 15 The posterior estimates for key parameters generated by model A***

| Quantity | Posterior estimate | 95% CrI |
| --- | --- | --- |
| Daily acquisition probability | 2.8% | 2.1–3.5% |
| Daily clearance probability | 44.9% | 37.6–52.6% |
| Implied mean duration | 2.23 days | 1.90–2.66 |
| Baseline latent infection probability | 4.7% | 2.8–7.3% |
| Amplification probability if infected | 84.6% | 77.2–89.8% |
| Amplification probability if susceptible | 3.6% | 2.8–4.6% |
| Specificity-like quantity, $\mathbf{1 - \boldsymbol{\phi}_S}$ | 96.4% | 95.4–97.2% |
| Mean Ct if infected | 26.9 | 25.6–28.1 |
| Mean Ct if susceptible | 37.5 | 36.5–38.2 |
| SD Ct if infected | 4.85 | 4.17–5.53 |
| SD Ct if susceptible | 2.73 | 2.23–3.45 |

In the latent infected state the probability of PCR amplification was 84.6% (95% CrI 77.2–89.8%). In the latent susceptible state the probability of PCR amplification was 3.6% (95% CrI 2.8–4.6%), corresponding to a “specificity-like” quantity of 96.4% (95% CrI 95.4–97.2%).

Under the informative Ct priors, the fitted model maintained wide separation of the two latent states by Ct value. In the latent infected state, Model A estimated the mean Ct value to be 26.9 (95% CrI 25.6–28.1). In the latent susceptible state, the mean Ct value was estimated at 37.5 (95% CrI 36.5–38.2). The Ct distribution was broader in the latent infected state (SD 4.85 cycles, 95% CrI 4.17–5.53) than in the latent susceptible state (SD 2.73 cycles, 95% CrI 2.23–3.45).

Diagnostic tests of Model A were satisfactory: R-hat values were extremely close to one, effective sample sizes were high, and no transitions were divergent. Subject-level LOO diagnostics were stable, with the maximum Pareto-k value across the cohort being 0.25. See Figure S 10 and Figure S 12 for redictive plots and traceplots for model A, respectively.

In the prior-sensitivity model, the daily acquisition probability was 2.77% (95% CrI 2.09–3.58), and the daily clearance probability was 38.2% (95% CrI 29.5–46.6), corresponding to a mean latent infection duration of 2.62 days (95% CrI 2.15–3.39), despite a prior that approximately specified a duration of 5.9 days. These estimates support the robustness of the acquisition and clearance estimates to alternative prior assumptions. The same inference should not be extended to the state-specific Ct distributions, for which informative priors were required for convergence and posterior estimates remained relatively close to their prior centres.

##### 3.12.2 Model B

Model B was fitted to 322 participants residing in 75 households. Within-household infection pressure was the strongest predictor of acquisition. Each additional latently infected household member at the previous time step increased the posterior odds of acquisition for a susceptible household member 2.39-fold (95% CrI 1.72–3.21). (Figure S 11)

Taking as reference a household that was not environmentally contaminated, with average mobility for the cohort, the daily probability of acquisition was 2.1% (95% CrI 1.5–2.8%) when no household members were infected in the previous latent household configuration. This increased to 4.9% (95% CrI 3.2–6.8%) with one infected household member, 10.8% (95% CrI 5.8–18.1%) with two infected household members, and 22.5% (95% CrI 9.7–41.1%) with three infected household members.

Self-reported baseline community mobility was positively associated with acquisition. Comparing participants who reported leaving the household every day in the week before enrolment with those who reported never leaving the household, the posterior median odds ratio was 1.56 (95% CrI 1.03–2.40). Expressed per additional day leaving the household, this corresponded to an odds ratio of 1.07 (95% CrI 1.00–1.13).

Baseline household environmental contamination was estimated to have a weaker and more uncertain association with latent infection acquisition. The posterior median odds ratio for participants in a contaminated household was 1.17 compared with a non-contaminated household (95% CrI 0.81–1.70).

A one-standard-deviation increase in household random effect increased the posterior odds of acquisition to 1.49 (95% CrI 1.03–2.01), indicating that household-level factors not measured by the model continued to influence acquisition risk after adjusting for covariates.

##### 3.12.3 Model comparison and validation

Model B diagnostics were satisfactory in relation to MCMC performance. R-hat values for key parameters were approximately 1.00, effective sample sizes were adequate, and there were no divergent transitions or maximum tree-depth warnings.

Approximate leave-one-household-out cross-validation was more sensitive to individual households. Of 75 households, 50 had Pareto-k values ≤0.5 and 22 had values between 0.5 and 0.7, indicating reliable or acceptable approximation for most households. Two households had Pareto-k values between 0.7 and 1.0 and one household had a value >1.0, indicating that these households were influential and that the PSIS-LOO approximation may be unreliable for them. Figure S 13 shows traceplots for model B parameters.

For Model A, diagnostic tests were satisfactory: R-hat values were extremely close to one, effective sample sizes were high, and no transitions were divergent. Subject-level LOO diagnostics were stable, with maximum Pareto-k 0.25. Smoothed posterior infection probability appeared consistent with observed PCR data: repeated low-Ct PCR amplifications produced sustained increases in posterior latent infection probability, while sporadic high-Ct amplifications resulted in minimal changes.

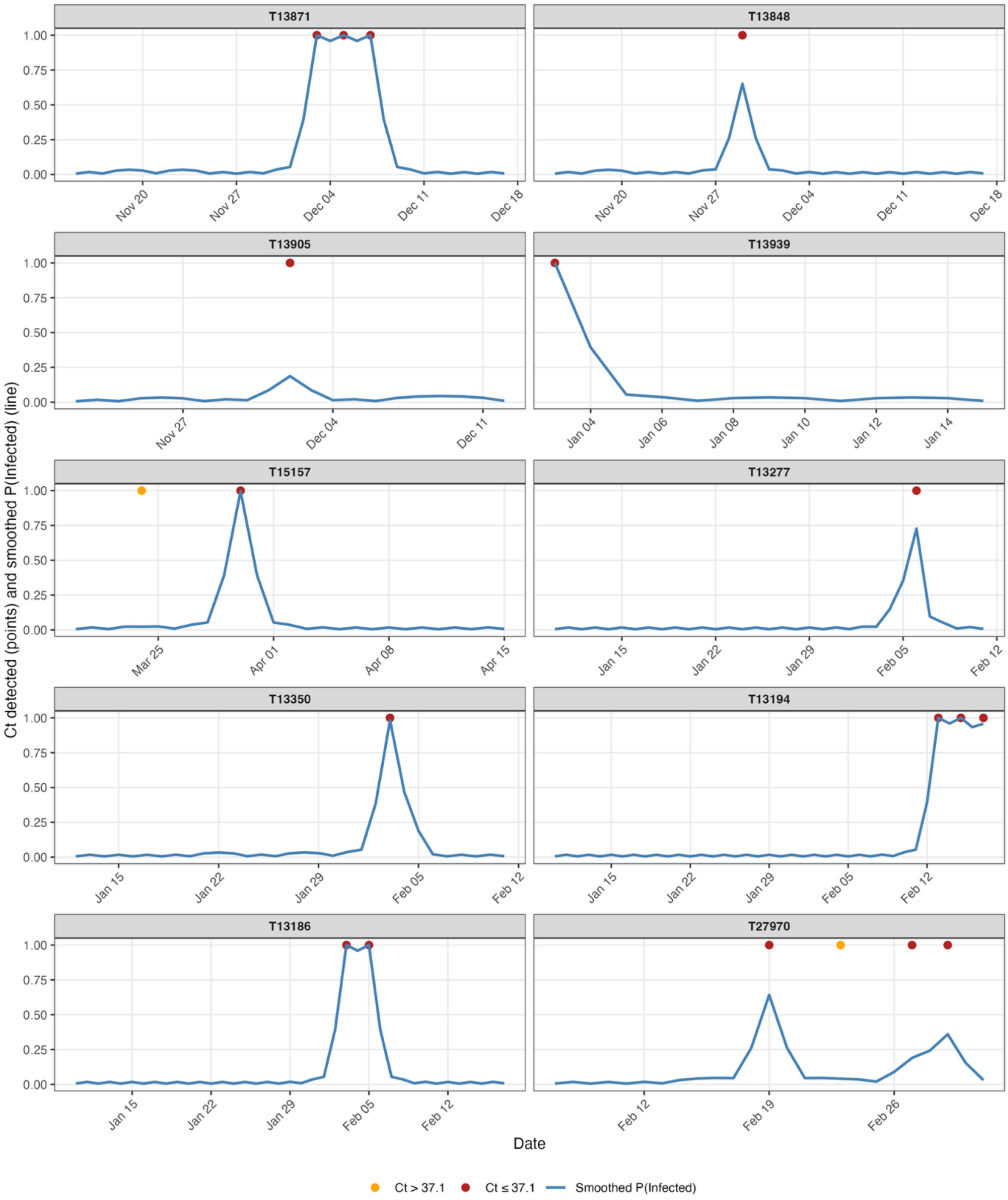

***Figure S 10 Predictive plots of latent infection trajectories per participant***

Each faceted plot represents a unique participant, and the blue line represents their smoothed latent infection probability estimated by the model. Red points indicate PCR amplifications with Ct-values ≤ 37.1, yellow points indicate amplifications > 37.1.

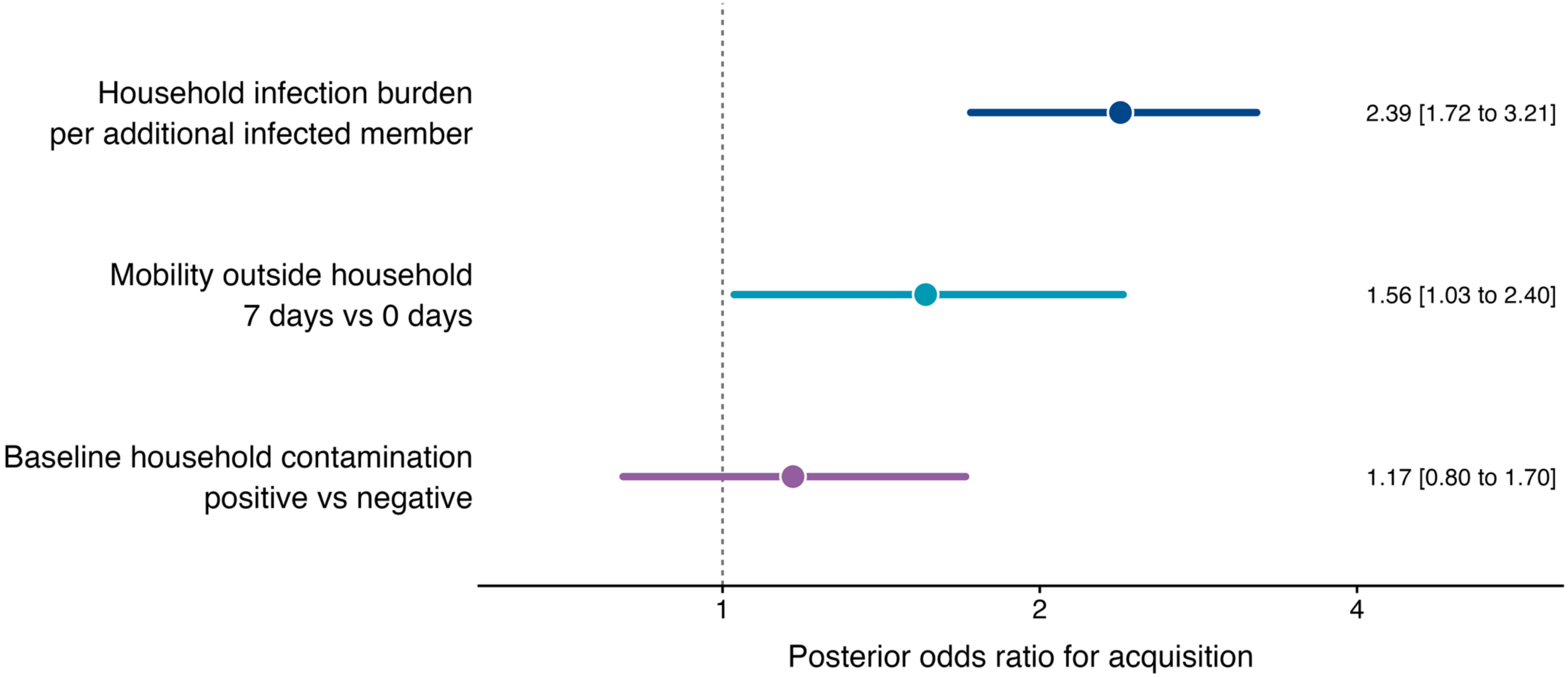

***Figure S 11 Posterior effects of model B covariates on acquisition***

Points show posterior median odds ratios and lines show 95% credible intervals. Household burden is per additional latently infected household member on the previous day; mobility compares self-reported days leaving the house (none versus seven); baseline household contamination compares the situation in which households had at least one baseline environmental sample positive versus none.

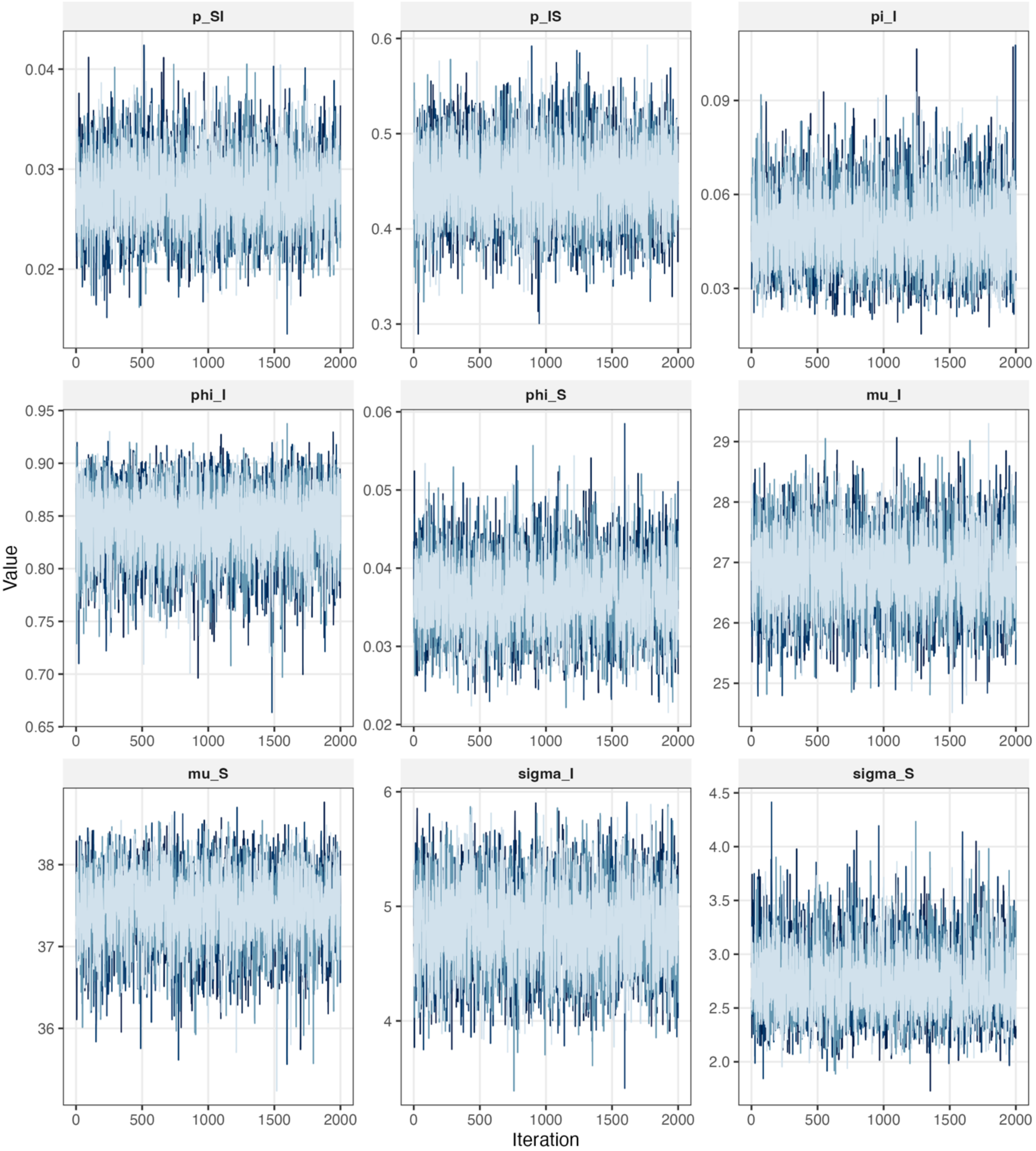

***Figure S 12 Traceplots showing the exploration of the posterior produced by the MCMC sampler for key parameters in model A***

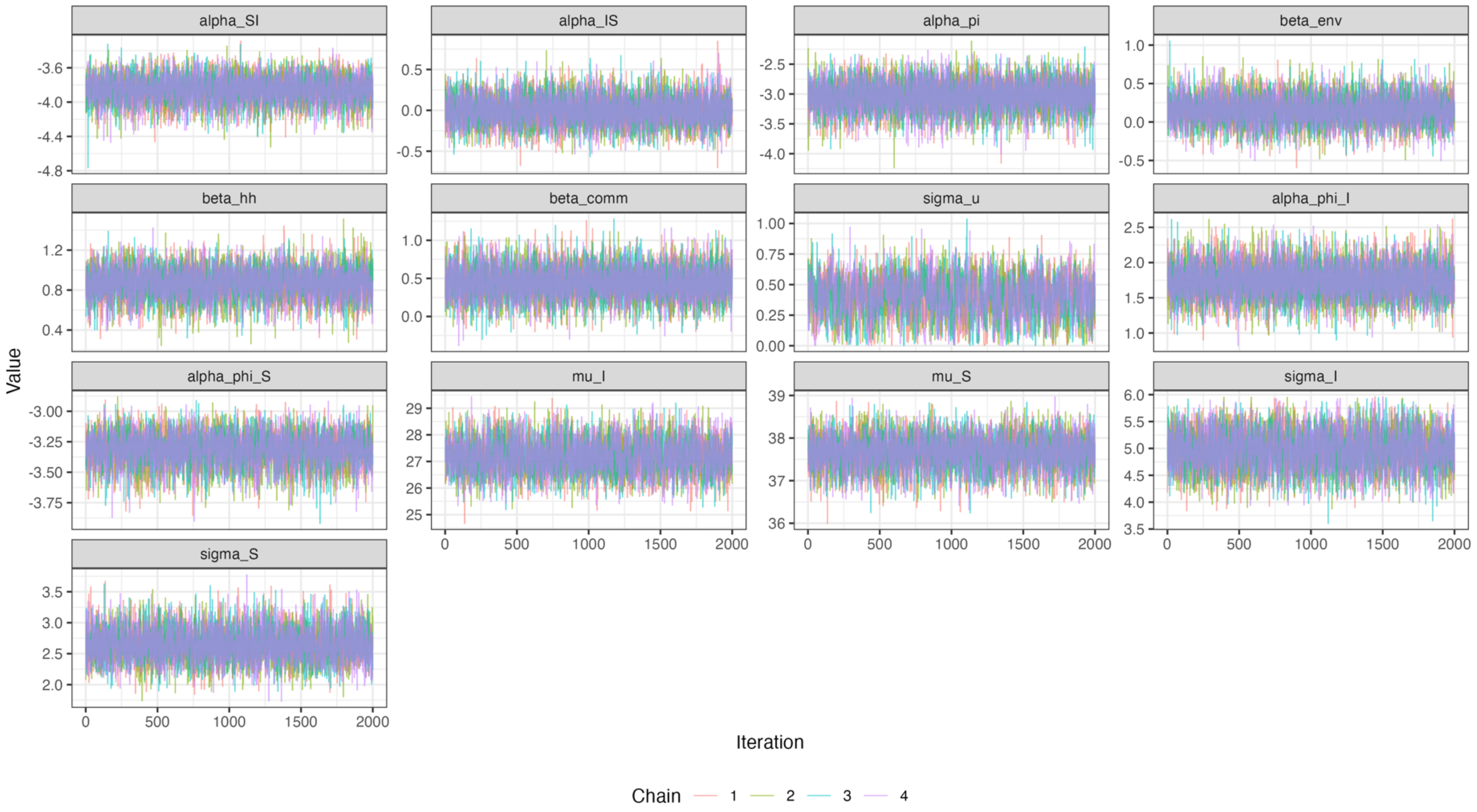

***Figure S 13 Traceplots showing the exploration of the posterior produced by the MCMC for key model B parameters.***

#### 3.13 Ct-threshold sensitivity analyses

As expected, estimates of the absolute burden of PCR-detected *Salmonella* increased progressively as the threshold was relaxed. The proportion of stools classified as positive increased from 3.5% at Ct ≤30 to 7.6% at Ct ≤40, compared with 6.0% using the primary Ct ≤37.1 threshold. Correspondingly, estimated incidence increased from 8.51 to 18.50 episodes per 1,000 person-days and person-time prevalence from 2.37% to 5.50%; the primary estimates were 14.76 episodes per 1,000 person-days and 4.26%, respectively.

In contrast, estimated duration of PCR positivity was strikingly insensitive to the Ct definition. Median episode duration remained 2 days at every threshold examined, while mean duration varied only from 2.77 to 3.14 days across the full Ct ≤30–40 range.

The principal exposure associations were also generally consistent across Ct thresholds, although the strength of statistical evidence varied. In the first-event analysis, washing utensils with piped water remained protective at every threshold (HR range 0.28–0.45). Days spent outside the house showed increased hazard at every threshold (HR 1.08–1.15 per additional day). In the recurrent-event analysis, each additional day spent outside the house was associated with higher hazard at every Ct threshold examined (HR 1.07–1.11). By comparison, the association with number of close contacts reached statistical significance only at the primary Ct ≤37.1 threshold, suggesting that this individual finding was less robust to outcome definition.

The outputs of the Ct-threshold sensitivity analyses are reproduced in Table S 16 and Figure S 14 shows how hazard ratios vary across the Ct threshold sensitivity analysis.

***Table S 16 Sensitivity of estimated eNTS burden, episode duration, and epidemiologic associations to alternative Ct thresholds.***

| Ct threshold | PCR-positive stools, n (%) | Participants positive, n (%) | Completed episodes, n | Mean duration, days | Median duration, days | Incidence /1,000 person-days | Person-time prevalence, % | First event: days left house, HR (95% CI) | First event: piped water for utensil washing, HR (95% CI) | First event: close contacts, HR (95% CI) |
|---|---|---|---|---|---|---|---|---|---|---|
| **≤30** | 156 (3.5) | 102 (30.4) | 77 | 2.86 | 2 | 8.51 | 2.37 | 1.11 (0.98–1.25) | 0.38 (0.15–0.94) | 1.01 (0.98–1.04) |
| **≤32** | 183 (4.2) | 120 (35.7) | 93 | 2.77 | 2 | 10.43 | 2.81 | 1.11 (0.99–1.24) | 0.28 (0.12–0.63) | 1.01 (0.98–1.03) |
| **≤35** | 221 (5.0) | 140 (41.7) | 106 | 2.91 | 2 | 12.17 | 3.42 | 1.12 (1.01–1.23) | 0.35 (0.15–0.81) | 1.01 (0.99–1.04) |
| **≤36** | 242 (5.5) | 149 (44.3) | 112 | 3.05 | 2 | 12.98 | 3.81 | 1.15 (1.03–1.28) | 0.32 (0.13–0.75) | 1.01 (0.99–1.03) |
| **≤37.1 (primary)** | 266 (6.0) | 158 (46.7) | 126 | 3.03 | 2 | 14.76 | 4.26 | 1.14 (1.02–1.28) | 0.28 (0.12–0.69) | 1.02 (1.01–1.04) |
| **≤38** | 280 (6.4) | 165 (49.1) | 130 | 3.00 | 2 | 15.35 | 4.40 | 1.13 (1.01–1.26) | 0.45 (0.23–0.88) | 1.01 (1.00–1.03) |
| **≤39** | 314 (7.1) | 181 (53.9) | 143 | 3.03 | 2 | 17.20 | 4.96 | 1.09 (0.99–1.21) | 0.43 (0.20–0.91) | 1.01 (1.00–1.03) |
| **≤40** | 334 (7.6) | 185 (55.1) | 152 | 3.14 | 2 | 18.50 | 5.50 | 1.08 (0.98–1.18) | 0.31 (0.14–0.67) | 1.01 (1.00–1.03) |

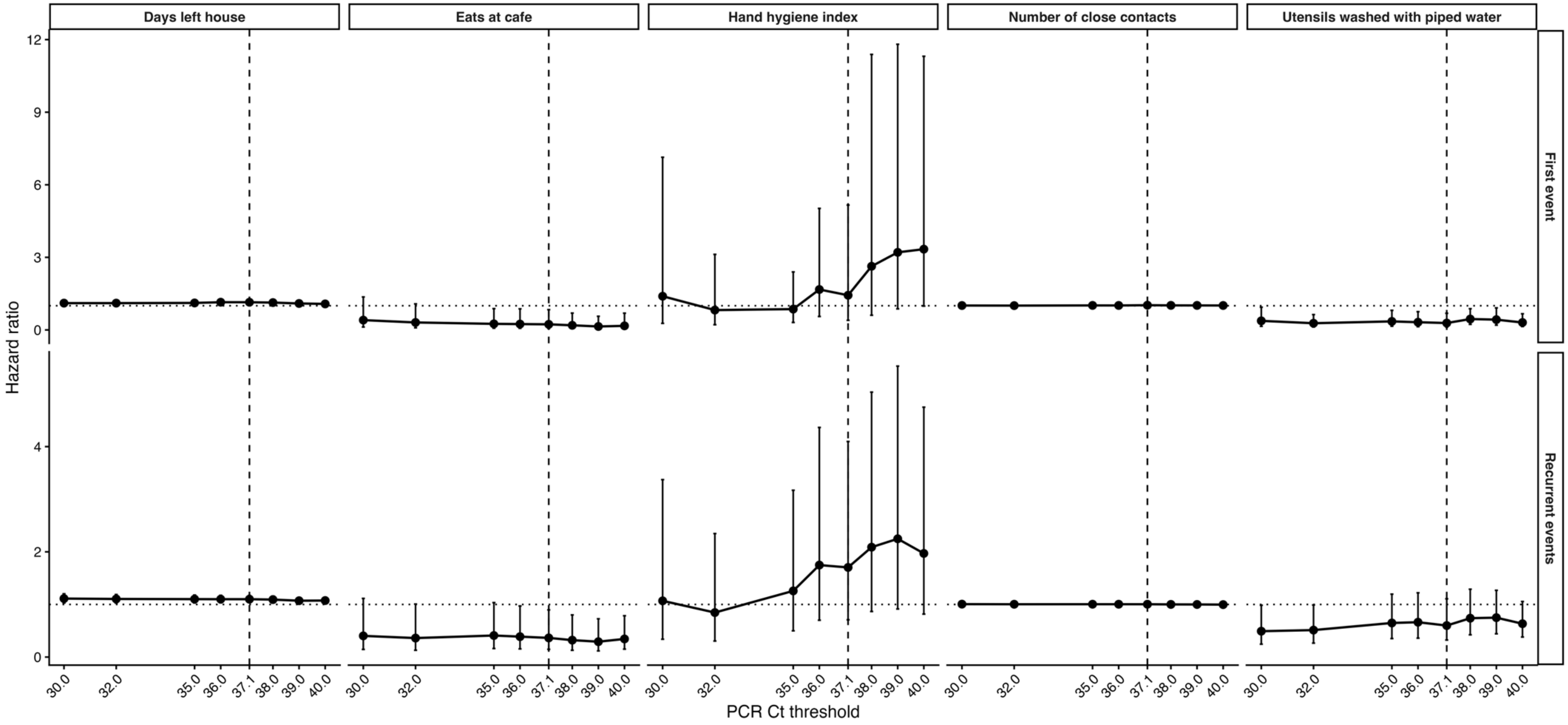

***Figure S 14 Sensitivity of key exposure hazard ratios to varying Ct thresholds.***

*Hazard ratios (HRs) and 95% confidence intervals are shown across PCR Ct thresholds from ≤30 to ≤40 for first-event (upper panels) and recurrent-event (lower panels) analyses. The dashed vertical line indicates the primary Ct threshold of ≤37.1 and the dotted horizontal line indicates the null value (HR = 1). Effect estimates for days spent outside the house, number of close contacts and washing utensils with piped water were generally stable across thresholds, whereas estimates for eating at a café and the composite hand-hygiene index were less precise.*

### 3.14 genomic identification, diversity and lineage context

#### 3.14.1 Organism identification and genome rescue

We obtained genus-level evidence for all 111 sequencing libraries. A clear lead genus was identified in 109; two had near-tied top genera and remained ambiguous. The 111 libraries represented 85 nominal biological isolates. At isolate level, 58 single-library isolates had an identified genus, 15 paired isolates were genus-concordant, ten paired isolates were genus-discordant, one paired isolate was ambiguous, and one single-library isolate was ambiguous.

Thirty-two libraries underwent *Salmonella*-specific rescue: eight had passed the original *Salmonella* read gate but failed assembly QC, and 24 contained 20–<70% *Salmonella* reads. All 32 produced assemblies meeting the unchanged final genome-quality criteria. Twenty-four also met the prespecified typing-consistency definition; eight entered typing review because of SISTR warnings, incomplete MLST, or a discordant typing scheme, rather than genome-quality failure.

#### 3.14.2 Final high-quality genomic set

The original workflow yielded 27 direct-pass genomes. Adding the 32 rescued assembly-pass genomes produced 59 high-quality library-level assemblies. We collapsed three concordant paired representations after core-SNP reconciliation and retained both lineages from three discordant nominal isolates.

The final broad phylogenetic dataset therefore comprised 56 genomic observations from 53 nominal biological isolates (Table S 17)**:**

***Table S 17 How genome traversed the workflow***

| Final-set characteristic | Count |
| --- | --- |
| **Direct-pass genomes** | 27 |
| **Rescued genomes** | 29 |
| **SISTR QC PASS** | 49 |
| **SISTR QC WARNING** | 7 |
| **Assigned *Salmonella* MLST ST** | 52 |
| **Distinct serovar or antigenic-profile calls** | 25 |
| **Distinct assigned STs** | 22 |
| **Typhimurium ST313 genomes** | 7 |
| **Enteritidis ST11 genomes** | 1 |

The broad Panaroo core alignment comprised 3,099,379 bp. The derived SNP alignment contained 216,374 variable sites, including 171,955 parsimony-informative and 44,419 singleton sites. IQ-TREE selected GTR+F+R5. The final 56-tip tree matched the frozen manifest exactly. The full sequencing-library and accession manifest is provided in Table S 20.

##### 3.14.3 Repeated household lineages

Six serovar/ST combinations were recovered more than once in one household (Table S 18)

***Table S 18 Repeatedley detected serovar/ST combinations***

| Household | Repeated lineage | Genomic observations |
| --- | --- | --- |
| **HH11845** | Typhimurium ST313 | 4 |
| **HH10011** | Amager ST293 | 3 |
| **HH10086** | Heidelberg ST15 | 2 |
| **HH10086** | subsp. *salamae* ST3262 | 2 |
| **HH10292** | subsp. *salamae* ST3262 | 2 |
| **HH11753** | Virchow ST16 | 2 |

HH11845 contained four ST313 isolates from three participants over ten days. Two were recovered from different participants on the same day; a third participant yielded ST313 on two occasions two days apart.

At serovar/ST resolution, five between-participant candidate links occurred, all within the HH11845 ST313 group. One human–environment serovar/ST match occurred: subsp. *salamae* ST3262 was recovered from household-associated grab water in HH10292, followed 20 days later by a human stool isolate. These shared the same conventional serovar/ST designation but had different SISTR cgMLST calls; we therefore did not infer strain identity.

##### 3.14.4 ST313 diversity within TiNTS

The seven TiNTS ST313 genomes shared a strict seven-genome callable core of 4,709,307 bp. Six were identical at every callable core position. DET188 differed from the other six by one strongly supported SNP at D23580 coordinate 142,041.

Thus pairwise TiNTS ST313 distances ranged from 0 to 1 core SNP. The identical genotype occurred in four households sampled over approximately six months. Genomic identity could therefore not uniquely identify direct household transmission.

##### 3.14.5 ST313 relationship to Malawian bloodstream isolates

All seven TiNTS ST313 genomes formed a strongly supported monophyletic cluster within Malawian bloodstream lineage 2:

- SH-aLRT: 99·6%;
- ultrafast bootstrap: 100%.

The TiNTS cluster was sister to the 2018 Malawian L2 bloodstream isolate BHATW9 in the prespecified comparator panel. Minimum recombination-filtered distances from the TiNTS isolates to the selected bloodstream genomes were 33–35 SNPs.

Public comparator accessions are listed in Table S 21.

##### 3.14.6 Enteritidis ST11 local context

The final 13-genome Enteritidis analysis had a strict callable core of 4,249,256 bp and 1,461 variable sites before recombination filtering.

DEX13M formed a strongly supported clade with all seven 2019–20 Blantyre environmental ST11 genomes:

- SH-aLRT: 100%;
- ultrafast bootstrap: 100%.

Its recombination-filtered distances are shown in table Table S 19.

***Table S 19 Recombination filtered SNP distances between study S Enteritidis isolates and representative genomes.***

| Comparator population | DEX13M distance |
| --- | --- |
| **Seven Blantyre environmental ST11 genomes** | 35–45 SNPs |
| **Global Epidemic anchors** | minimum 459 SNPs |
| **Central/Eastern African anchors** | minimum 874 SNPs |
| **West African anchor** | 882 SNPs |

The nearest local comparator was ERST_211020_2B, recovered from flowing river water on 21 October 2020, at 35 filtered core SNPs.

DEX13M therefore clustered with the recently described Blantyre ST11 outlier population rather than with the Global Epidemic, Central/Eastern African, or West African representatives included in the analysis.

***Table S 20 TiNTS isolate sequencing libraries, genomic characterisation, and European Nucleotide Archive accessions***

| Library ID | Nominal isolate | Source | Specimen | Sequencing stream | BioSample accession | ENA run accession | Final genome | Serovar / antigenic profile | MLST ST | WGS contig set accession |
|---|---|---|---|---|---|---|---|---|---|---|
| DEP109_MLW | DEP109 | human | stool | MLW | SAMEA123398036 | ERR17842570 | Yes | Durban | ST2330 | CGBKMT01 |
| DEP17I_MLW | DEP17I | human | stool | MLW | SAMEA123398037 | ERR17842707 | Yes | Bonn | ST2522 | CGBKMF01 |
| DEQ10M_MLW | DEQ10M | human | stool | MLW | SAMEA123398038 | ERR17842708 | Yes | II S:l,z38:z39 | | CGBKMQ01 |
| DEQ11L_MLW | DEQ11L | human | stool | MLW | SAMEA123398039 | ERR17842709 | Yes | II 42:r:- | ST3262 | CGBKLI01 |
| DEQ172_CGRdeep | DEQ172 | human | stool | CGRdeep | SAMEA123398040 | ERR17842710 | Yes | II 42:r:- | ST3262 | Failed |
| DEQ172_MLW | DEQ172 | human | stool | MLW | SAMEA123398040 | ERR17842711 | Yes | Senftenberg | ST14 | CGBKLF01 |
| DER13I_MLW | DER13I | human | stool | MLW | SAMEA123398041 | ERR17842712 | Yes | Amager | ST293 | CGBKMR01 |
| DET13Z_MLW | DET13Z | human | stool | MLW | SAMEA123398042 | ERR17842713 | Yes | Concord | ST694 | CGBKMP01 |
| DET16K_CGRdeep | DET16K | human | stool | CGRdeep | SAMEA123398043 | ERR17842714 | Yes | Typhimurium | ST313 | CGBKME01 |
| DET188_CGRdeep | DET188 | human | stool | CGRdeep | SAMEA123398044 | ERR17842715 | Yes | Typhimurium | ST313 | CGBKMV01 |
| DEU16T_MLW | DEU16T | human | stool | MLW | SAMEA123398045 | ERR17842716 | Yes | Bonn | ST2522 | CGBKLW01 |
| DEU186_MLW | DEU186 | human | stool | MLW | SAMEA123398046 | ERR17842717 | Yes | Zanzibar | ST3260 | CGBKLX01 |
| DEV108_MLW | DEV108 | human | stool | MLW | SAMEA123398047 | ERR17842718 | Yes | II B:-:e,n,x | | CGBKKX01 |
| DEV197_CGRdeep | DEV197 | human | stool | CGRdeep | SAMEA123398048 | ERR17842719 | Yes | Durban | ST2075 | CGBKMS01 |
| DEW10J_CGRdeep | DEW10J | human | stool | CGRdeep | SAMEA123398 | ERR178427 | Yes | Typhimurium | ST313 | CGBKMM |

| | | | | | | | | | | |
|---|---|---|---|---|---|---|---|---|---|---|
| | | | | | 049 | 20 | | | | 01 |
| DEW10J_MLW | DEW10J | human | stool | MLW | SAMEA123398049 | ERR17842721 | No | | | |
| DEW15Z_MLW | DEW15Z | human | stool | MLW | SAMEA123398050 | ERR17842722 | Yes | Hvittingfoss | ST446 | CGBKMD01 |
| DEW1AY_CGRdeep | DEW1AY | human | stool | CGRdeep | SAMEA123398051 | ERR17842723 | No | | | |
| DEW1B1_CGRdeep | DEW1B1 | human | stool | CGRdeep | SAMEA123398052 | ERR17842724 | Yes | Amager | ST293 | CGBKMH01 |
| DEX13M_MLW | DEX13M | human | stool | MLW | SAMEA123398053 | ERR17842725 | Yes | Enteritidis | ST11 | CGBKLV01 |
| DEX14T_MLW | DEX14T | human | stool | MLW | SAMEA123398054 | ERR17842726 | Yes | Durban | ST2075 | CGBKMG01 |
| DEX14U_MLW | DEX14U | human | stool | MLW | SAMEA123398055 | ERR17842727 | Yes | Bonn | ST2522 | CGBKMN01 |
| DEX15M_MLW | DEX15M | human | stool | MLW | SAMEA123398056 | ERR17842728 | Yes | Derby | ST40 | CGBKMO01 |
| DEX1BK_CGRdeep | DEX1BK | human | stool | CGRdeep | SAMEA123398057 | ERR17842729 | Yes | Typhimurium | ST313 | CGBKMK01 |
| DEY108_MLW | DEY108 | human | stool | MLW | SAMEA123398058 | ERR17842730 | Yes | Amager | ST293 | CGBKMB01 |
| DEY14G_CGRdeep | DEY14G | human | stool | CGRdeep | SAMEA123398059 | ERR17842731 | Yes | Concord | ST694 | CGBKMC01 |
| DEY14G_MLW | DEY14G | human | stool | MLW | SAMEA123398059 | ERR17842732 | No | | | |
| DEY179_MLW | DEY179 | human | stool | MLW | SAMEA123398060 | ERR17842733 | Yes | II 42:r:- | ST3262 | CGBKLN01 |
| DEY1AD_CGRdeep | DEY1AD | human | stool | CGRdeep | SAMEA123398061 | ERR17842734 | Yes | Typhimurium | ST313 | CGBKMI01 |
| DEY1AD_MLW | DEY1AD | human | stool | MLW | SAMEA123398061 | ERR17842735 | Yes | Larochelle | ST22 | CGBKMW01 |
| DEY1CR_CGRdeep | DEY1CR | human | stool | CGRdeep | SAMEA123398062 | ERR17842736 | No | | | |

| | | | | | | | | | | |
|---|---|---|---|---|---|---|---|---|---|---|
| DEY1CS_CGRdeep | DEY1CS | human | stool | CGRdeep | SAMEA123398063 | ERR17842737 | Yes | Senftenberg | ST14 | CGBKMX01 |
| DEY1CT_CGRdeep | DEY1CT | human | stool | CGRdeep | SAMEA123398064 | ERR17842738 | Yes | Muenster | ST321 | CGBKMU01 |
| DEY1CU_CGRdeep | DEY1CU | human | stool | CGRdeep | SAMEA123398065 | ERR17842739 | Yes | Typhimurium | ST313 | CGBKMZ01 |
| DEZ12H_MLW | DEZ12H | human | stool | MLW | SAMEA123398066 | ERR17842740 | Yes | Amager | ST293 | CGBKKZ01 |
| DEZ15L_MLW | DEZ15L | human | stool | MLW | SAMEA123398067 | ERR17842741 | Yes | II 1,13,22:g,t:[1,5] | ST3263 | CGBKLE01 |
| DEZ16G_MLW | DEZ16G | human | stool | MLW | SAMEA123398068 | ERR17842742 | Yes | Graz\|Berkeley | ST3242 | CGBKLL01 |
| DFA10Q_CGRdeep | DFA10Q | human | stool | CGRdeep | SAMEA123398069 | ERR17842743 | Yes | Typhimurium | ST313 | CGBKMY01 |
| DFA10Q_MLW | DFA10Q | human | stool | MLW | SAMEA123398069 | ERR17842744 | Yes | Amager | ST293 | CGBKLS01 |
| DFA12G_MLW | DFA12G | human | stool | MLW | SAMEA123398070 | ERR17842745 | No | | | |
| DFA141_CGRdeep | DFA141 | human | stool | CGRdeep | SAMEA123398071 | ERR17842746 | No | | | |
| DFA141_MLW | DFA141 | human | stool | MLW | SAMEA123398071 | ERR17842747 | No | | | |
| DFB11V_MLW | DFB11V | human | stool | MLW | SAMEA123398072 | ERR17842748 | Yes | II 42:r:- | ST3262 | CGBKLT01 |
| DFC10G_MLW | DFC10G | human | stool | MLW | SAMEA123398073 | ERR17842749 | Yes | II 42:r:- | ST3262 | CGBKLC01 |
| DFC11E_MLW | DFC11E | human | stool | MLW | SAMEA123398074 | ERR17842750 | Yes | II 42:r:- | ST3262 | CGBKLZ01 |
| DFC14V_MLW | DFC14V | human | stool | MLW | SAMEA123398075 | ERR17842751 | Yes | II 1,13,22:g,t:[1,5] | ST3263 | CGBKLM01 |
| DFC1AB_CGRdeep | DFC1AB | human | stool | CGRdeep | SAMEA123398076 | ERR17842752 | Yes | Urbana | ST9187 | CGBKLH01 |
| DFF10I_G1_MLW | DFF10I_G | environme | grab | MLW | SAMEA123398 | ERR178427 | No | | | |

| | | | | | | | | | | |
|---|---|---|---|---|---|---|---|---|---|---|
| | 1 | nt | water | | 077 | 53 | | | | |
| DFF10I_G2_CGRdeep | DFF10I_G2 | environment | grab water | CGRdeep | SAMEA123398078 | ERR17842754 | No | | | |
| DFF10I_G2_MLW | DFF10I_G2 | environment | grab water | MLW | SAMEA123398078 | ERR17842755 | Yes | II 42:r:- | ST3262 | CGBKLA01 |
| DFF10L_M1_MLW | DFF10L_M1 | environment | grab water | MLW | SAMEA123398079 | ERR17842756 | Yes | Mbandaka | ST413 | CGBKLP01 |
| DFF10N_B2_MLW | DFF10N_B2 | environment | grab water | MLW | SAMEA123398080 | ERR17842757 | No | | | |
| DFF10N_B3_CGRdeep | DFF10N_B3 | environment | grab water | CGRdeep | SAMEA123398081 | ERR17842758 | No | | | |
| DFF10N_B3_MLW | DFF10N_B3 | environment | grab water | MLW | SAMEA123398081 | ERR17842759 | Yes | II 42:r:- | ST3262 | CGBKLG01 |
| DFF10P_B3_CGRdeep | DFF10P_B3 | environment | grab water | CGRdeep | SAMEA123398082 | ERR17842760 | No | | | |
| DFF10P_B3_MLW | DFF10P_B3 | environment | grab water | MLW | SAMEA123398082 | ERR17842761 | No | | | |
| DFF10W_G3_MLW | DFF10W_G3 | environment | grab water | MLW | SAMEA123398083 | ERR17842762 | No | | | |
| DFF10X_B3_CGRdeep | DFF10X_B3 | environment | grab water | CGRdeep | SAMEA123398084 | ERR17842763 | No | | | |
| DFF10X_B3_MLW | DFF10X_B3 | environment | grab water | MLW | SAMEA123398084 | ERR17842764 | No | | | |
| DFF10Y_G2_CGRdeep | DFF10Y_G2 | environment | grab water | CGRdeep | SAMEA123398085 | ERR17842765 | No | | | |
| DFF10Y_G2_MLW | DFF10Y_G2 | environment | grab water | MLW | SAMEA123398085 | ERR17842766 | No | | | |
| DFF10Y_G3_CGRdeep | DFF10Y_G3 | environment | grab water | CGRdeep | SAMEA123398086 | ERR17842767 | No | | | |
| DFF10Y_G3_MLW | DFF10Y_G3 | environment | grab water | MLW | SAMEA123398086 | ERR17842768 | No | | | |
| DFF10Z_G3_CGRdeep | DFF10Z_G3 | environment | grab water | CGRdeep | SAMEA123398087 | ERR17842769 | Yes | Larochelle | ST22 | CGBKMA01 |

| | | | | | | | | | | |
|---|---|---|---|---|---|---|---|---|---|---|
| DFF10Z_G3_MLW | DFF10Z_G3 | environment | grab water | MLW | SAMEA123398087 | ERR17842770 | No | | | |
| DFF11F_B1_MLW | DFF11F_B1 | environment | grab water | MLW | SAMEA123398088 | ERR17842771 | No | | | |
| DFF11I_B1_CGRdeep | DFF11I_B1 | environment | grab water | CGRdeep | SAMEA123398089 | ERR17842772 | No | | | |
| DFF11I_B1_MLW | DFF11I_B1 | environment | grab water | MLW | SAMEA123398089 | ERR17842773 | No | | | |
| DFF11K_B2_MLW | DFF11K_B2 | environment | grab water | MLW | SAMEA123398090 | ERR17842774 | No | | | |
| DFF11P_G1_CGRdeep | DFF11P_G1 | environment | grab water | CGRdeep | SAMEA123398091 | ERR17842775 | No | | | |
| DFF11P_G1_MLW | DFF11P_G1 | environment | grab water | MLW | SAMEA123398091 | ERR17842776 | No | | | |
| DFF121_B3_CGRdeep | DFF121_B3 | environment | grab water | CGRdeep | SAMEA123398092 | ERR17842777 | Yes | II 40:b:-\|II 40:d:-\|II 1,40:g,[m],[s],t:[1,5] | ST3611 | CGBKLQ01 |
| DFF121_B3_MLW | DFF121_B3 | environment | grab water | MLW | SAMEA123398092 | ERR17842778 | No | | | |
| DFF122_B3_CGRdeep | DFF122_B3 | environment | grab water | CGRdeep | SAMEA123398093 | ERR17842779 | No | | | |
| DFF122_B3_MLW | DFF122_B3 | environment | grab water | MLW | SAMEA123398093 | ERR17842780 | No | | | |
| DFF122_G3_CGRdeep | DFF122_G3 | environment | grab water | CGRdeep | SAMEA123398094 | ERR17842781 | No | | | |
| DFF122_G3_MLW | DFF122_G3 | environment | grab water | MLW | SAMEA123398094 | ERR17842782 | No | | | |
| DFF124_B2_MLW | DFF124_B2 | environment | grab water | MLW | SAMEA123398095 | ERR17842783 | No | | | |
| DFF12C_B2_CGRdeep | DFF12C_B2 | environment | grab water | CGRdeep | SAMEA123398096 | ERR17842784 | No | | | |
| DFF12C_B2_MLW | DFF12C_B | environme | grab | MLW | SAMEA123398 | ERR178427 | No | | | |

| | | | | | | | | | | |
|---|---|---|---|---|---|---|---|---|---|---|
| | 2 | nt | water | | 096 | 85 | | | | |
| DFF12D_B1_MLW | DFF12D_B1 | environment | grab water | MLW | SAMEA123398097 | ERR17842786 | Yes | Infantis | ST603 | CGBKLK01 |
| DFF12V_B1_CGRdeep | DFF12V_B1 | environment | grab water | CGRdeep | SAMEA123398098 | ERR17842787 | No | | | |
| DFF12V_B1_MLW | DFF12V_B1 | environment | grab water | MLW | SAMEA123398098 | ERR17842788 | No | | | |
| DFF12V_B2_MLW | DFF12V_B2 | environment | grab water | MLW | SAMEA123398099 | ERR17842789 | No | | | |
| DFF12V_B3_MLW | DFF12V_B3 | environment | grab water | MLW | SAMEA123398100 | ERR17842790 | No | | | |
| DFF12Y_B2_MLW | DFF12Y_B2 | environment | grab water | MLW | SAMEA123398101 | ERR17842791 | No | | | |
| DFF12Y_G3_MLW | DFF12Y_G3 | environment | grab water | MLW | SAMEA123398102 | ERR17842792 | No | | | |
| DFF130_B2_CGRdeep | DFF130_B2 | environment | grab water | CGRdeep | SAMEA123398103 | ERR17842793 | No | | | |
| DFF130_B2_MLW | DFF130_B2 | environment | grab water | MLW | SAMEA123398103 | ERR17842794 | No | | | |
| DFF131_G1_CGRdeep | DFF131_G1 | environment | grab water | CGRdeep | SAMEA123398105 | ERR17842795 | No | | | |
| DFF131_G1_MLW | DFF131_G1 | environment | grab water | MLW | SAMEA123398105 | ERR17842796 | No | | | |
| DFF131_G2_MLW | DFF131_G2 | environment | grab water | MLW | SAMEA123398106 | ERR17842797 | No | | | |
| DFF131_G3_MLW | DFF131_G3 | environment | grab water | MLW | SAMEA123398107 | ERR17842798 | No | | | |
| DFF131_MLW | DFF131 | environment | grab water | MLW | SAMEA123398104 | ERR17842799 | No | | | |
| DFH102_M1_MLW | DFH102_M1 | environment | moore swab | MLW | SAMEA123398108 | ERR17842801 | Yes | Schwarzengrund | ST96 | CGBKLB01 |
| DFH103_M1_CGRdeep | DFH103_M1 | environment | moore swab | CGRdeep | SAMEA123398109 | ERR17842802 | Yes | Schwarzengrund | ST96 | CGBKNA01 |

| | | | | | | | | | | |
|---|---|---|---|---|---|---|---|---|---|---|
| DFH103_M1_MLW | DFH103_M1 | environment | moore swab | MLW | SAMEA123398109 | ERR17842803 | No | | | |
| DFH104_M1_CGRdeep | DFH104_M1 | environment | moore swab | CGRdeep | SAMEA123398110 | ERR17842804 | Yes | Virchow | ST16 | CGBKLU01 |
| DFH104_M2_CGRdeep | DFH104_M2 | environment | moore swab | CGRdeep | SAMEA123398111 | ERR17842805 | Yes | Virchow | ST16 | CGBKLO01 |
| DFH105_M1_CGRdeep | DFH105_M1 | environment | moore swab | CGRdeep | SAMEA123398112 | ERR17842806 | Yes | Concord | ST694 | CGBKLY01 |
| DFH10M_M1_MLW | DFH10M_M1 | environment | moore swab | MLW | SAMEA123398113 | ERR17842807 | Yes | II 1,13,22:g,t:[1,5] | ST3263 | CGBKLD01 |
| DFH10N_MLW | DFH10N | environment | moore swab | MLW | SAMEA123398114 | ERR17842808 | No | | | |
| DFH10Q_M1_CGRdeep | DFH10Q_M1 | environment | moore swab | CGRdeep | SAMEA123398115 | ERR17842809 | No | | | |
| DFH10Q_M1_MLW | DFH10Q_M1 | environment | moore swab | MLW | SAMEA123398115 | ERR17842810 | No | | | |
| DFH10R_M1_CGRdeep | DFH10R_M1 | environment | moore swab | CGRdeep | SAMEA123398116 | ERR17842811 | Yes | II 1,4,12,[27]:b:[e,n,x] | | CGBKLR01 |
| DFH10R_M1_MLW | DFH10R_M1 | environment | moore swab | MLW | SAMEA123398116 | ERR17842812 | No | | | |
| DFH10S_M1_CGRdeep | DFH10S_M1 | environment | moore swab | CGRdeep | SAMEA123398117 | ERR17842813 | No | | | |
| DFH10S_M1_MLW | DFH10S_M1 | environment | moore swab | MLW | SAMEA123398117 | ERR17842815 | No | | | |
| DFH10T_M1_MLW | DFH10T_M1 | environment | moore swab | MLW | SAMEA123398118 | ERR17842816 | Yes | II 40:b:-\|II 40:d:-\|II 1,40:g,[m],[s],t:[1,5] | ST3611 | CGBKLJ01 |
| DFL101_MLW | DFL101 | human | stool | MLW | SAMEA123398119 | ERR17842817 | Yes | Heidelberg | ST15 | CGBKMJ01 |
| DFM103_MLW | DFM103 | human | stool | MLW | SAMEA123398120 | ERR17842818 | Yes | Heidelberg | ST15 | CGBKML01 |

***Table S 21 Public genomic comparators used in ST313 and S. Enteritidis ST11 contextual analyses***

| Analysis | Comparator isolate | Lineage / population | Year | Source | Accession | Role in analysis |
| --- | --- | --- | --- | --- | --- | --- |
| ST313 bloodstream-lineage context | 1166 | L1 | 1996 | bloodstream | ERR3638228 | Prespecified Malawian bloodstream comparator |
| ST313 bloodstream-lineage context | A29781 | L1 | 2004 | bloodstream | ERR3638971 | Prespecified Malawian bloodstream comparator |
| ST313 bloodstream-lineage context | 2701 | L1 | 2016 | bloodstream | ERR3638288 | Prespecified Malawian bloodstream comparator |
| ST313 bloodstream-lineage context | BHAS5G | L2 | 2018 | bloodstream | SRR12152298 | Prespecified Malawian bloodstream comparator |
| ST313 bloodstream-lineage context | BHAT8X | L2 | 2018 | bloodstream | SRR12152312 | Prespecified Malawian bloodstream comparator |
| ST313 bloodstream-lineage context | BHATC5 | L2 | 2018 | bloodstream | SRR12152299 | Prespecified Malawian bloodstream comparator |
| ST313 bloodstream-lineage context | BHATUX | L2 | 2018 | bloodstream | SRR12152302 | Prespecified Malawian bloodstream comparator |
| ST313 bloodstream-lineage context | BHATW9 | L2 | 2018 | bloodstream | SRR12152301 | Prespecified Malawian bloodstream comparator |
| ST313 bloodstream-lineage context | BHATZY | L2 | 2018 | bloodstream | SRR12152310 | Prespecified Malawian bloodstream comparator |
| ST313 bloodstream-lineage context | BHAU8B | L2 | 2018 | bloodstream | SRR12152303 | Prespecified Malawian bloodstream comparator |
| ST313 bloodstream-lineage context | CAAD8L | L2 | 2018 | bloodstream | SRR12152294 | Prespecified Malawian bloodstream comparator |
| ST313 bloodstream-lineage context | CAADZP | L2 | 2018 | bloodstream | SRR12152305 | Prespecified Malawian bloodstream comparator |
| ST313 bloodstream- | CAAEIQ | L2 | 2018 | bloodstream | SRR12152315 | Prespecified Malawian bloodstream |

| | | | | | | |
|---|---|---|---|---|---|---|
| lineage context | | | | | | comparator |
| ST313 bloodstream-lineage context | BHAGI1 | L3 | 2016 | bloodstream | SRR12152348 | Prespecified Malawian bloodstream comparator |
| ST313 bloodstream-lineage context | BKQYKI | L3 | 2016 | bloodstream | SRR12152344 | Prespecified Malawian bloodstream comparator |
| ST313 bloodstream-lineage context | BKQZM9 | L3 | 2017 | bloodstream | SRR12152334 | Prespecified Malawian bloodstream comparator |
| ST313 bloodstream-lineage context | BZD2WD | L3 | 2017 | bloodstream | SRR12152316 | Prespecified Malawian bloodstream comparator |
| ST313 bloodstream-lineage context | CAA8BY | L3 | 2017 | bloodstream | SRR12152329 | Prespecified Malawian bloodstream comparator |
| ST313 bloodstream-lineage context | SAL_IC9447AA_AS | L3 | 2017 | bloodstream | SRR12444889 | Prespecified Malawian bloodstream comparator |
| ST313 bloodstream-lineage context | CAAAW4 | L3 | 2018 | bloodstream | SRR12152309 | Prespecified Malawian bloodstream comparator |
| ST313 bloodstream-lineage context | CAADRV | L3 | 2018 | bloodstream | SRR12152311 | Prespecified Malawian bloodstream comparator |
| ST313 bloodstream-lineage context | CAAEY7 | L3 | 2018 | bloodstream | SRR12152304 | Prespecified Malawian bloodstream comparator |
| Enteritidis ST11 local context | ERST_091219_03 | Blantyre environmental ST11 | 2019 | biofilm | ERS9899516 | Local environmental comparator; two technical runs merged |
| Enteritidis ST11 local context | ERST_091219_19 | Blantyre environmental ST11 | 2019 | biofilm | ERS9899522 | Local environmental comparator; two technical runs merged |
| Enteritidis ST11 local context | ERST_250620_W2 | Blantyre environmental ST11 | 2020 | river water | ERS9899580 | Local environmental comparator; two technical runs merged |
| Enteritidis ST11 local context | ERST_170820_09 | Blantyre environmental ST11 | 2020 | wastewater (Moore swab) | ERS9899589 | Local environmental comparator; two technical runs merged |
| Enteritidis ST11 local context | ERST_070920_1b | Blantyre environmental ST11 | 2020 | wastewater (grab sample) | ERS9899547 | Local environmental comparator; two technical runs merged |
| Enteritidis ST11 local context | ERST_061020_3A | Blantyre environmental ST11 | 2020 | river water | ERS9899640 | Local environmental comparator; two technical runs merged |

| | | | | | | |
|---|---|---|---|---|---|---|
| Enteritidis ST11 local context | ERST_211020_2B | Blantyre environmental ST11 | 2020 | river water | ERS9899665 | Local environmental comparator; two technical runs merged |
| Enteritidis ST11 clade context | P125109 | Global epidemic | 1988 | public isolate genome | SRR12953600; AM933172.1 | Prespecified Global Epidemic clade anchor and mapping reference |
| Enteritidis ST11 clade context | A1636 | Global epidemic | 1998 | public isolate genome | SRR12953598 | Prespecified clade anchor |
| Enteritidis ST11 clade context | D7795 | Central/Eastern African | 2000 | public isolate genome | SRR12953602 | Prespecified clade anchor |
| Enteritidis ST11 clade context | CP255 | Central/Eastern African | 1991 | public isolate genome | SRR12953596 | Prespecified clade anchor |
| Enteritidis ST11 clade context | MARG-18AL-BROO | West African | NA | public isolate genome | ERR5690522 | Prespecified clade anchor |
| ST313 bloodstream-lineage context | D23580 | Typhimurium ST313 lineage 2 reference | | reference chromosome | FN424405.1 | Mapping reference |

### 4: Data, code and SOP availability

#### 4.1 SOP availability

The complete TiNTS field and laboratory standard operating procedure collection, together with case record forms, participant information sheets, and consent and assent materials, is deposited on Zenodo at https://doi.org/10.5281/zenodo.15690901.

#### 4.2 Analytic code availability

Analysis code is publicly available at https://github.com/PeterJohnston296/TiNTS-study-analysis, with the manuscript submission version archived as release v1.0.0. The repository contains the R-based epidemiological analyses, Bayesian hidden Markov models and associated Stan code, and the bioinformatics pipeline used for the genomic analyses, including frozen configurations, software environment specifications, accession manifests, and provenance records.

#### 4.3 Data availability

Pseudonymised individual-level analytic data sufficient to reproduce the R-based analyses are available through controlled access upon reasonable request.

Host-depleted paired-end sequencing reads from all 111 TiNTS isolate sequencing libraries are deposited in the European Nucleotide Archive under Study PRJEB124629. Final draft assemblies for the 56 genomic observations retained in the genomic analysis are deposited under the same study and linked to their corresponding BioSamples and source sequencing runs. BioSample, run, and assembly accessions are provided in Table S20.

Publicly available Malawian bloodstream ST313 genomes, Blantyre environmental *S.* Enteritidis ST11 genomes, and prespecified lineage-reference genomes used in contextual analyses were obtained from ENA/SRA and were not re-deposited. Their accessions and roles in the genomic analyses are provided in Table S21.

### 5: Supplementary references

1 Kariuki, S. *et al.* Invasive multidrug-resistant non-typhoidal Salmonella infections in Africa: zoonotic or anthroponotic transmission? *J Med Microbiol*, doi:10.1099/jmm.0.46375-0 (2006).

2 Koolman, L. *et al.* Case-control investigation of invasive Salmonella disease in Malawi reveals no evidence of environmental or animal transmission of invasive strains, and supports human to human transmission. *PLoS Negl Trop Dis*, doi:10.1371/journal.pntd.0010982 (2022).

3 Post, A. S. *et al.* Supporting evidence for a human reservoir of invasive non-Typhoidal Salmonella from household samples in Burkina Faso. *PLoS Negl Trop Dis*, doi:10.1371/journal.pntd.0007782 (2019).

4 Falay, D. *et al.* Intestinal carriage of invasive non-typhoidal Salmonella among household members of children with Salmonella bloodstream infection, Kisangani, DR Congo. *Front Microbiol*, doi:10.3389/fmicb.2023.1241961 (2023).

5 Mbuyi-Kalonji, L. *et al.* Invasive non-typhoidal Salmonella from stool samples of healthy human carriers are genetically similar to blood culture isolates: a report from the Democratic Republic of the Congo. *Front Microbiol*, doi:10.3389/fmicb.2023.1282894 (2023).

6 Kering, K. *et al.* Shedding of nontyphoidal Salmonella by asymptomatic convalescing children under 5 years as a risk factor for invasive disease in Mukuru informal settlement in Nairobi, Kenya. *J Clin Microbiol*, doi:10.1128/jcm.00750-24 (2024).

7 Héma, A. *et al.* Incidence and antimicrobial resistance of non-typhoidal Salmonella enterica in stool samples from children under five in peri-urban Ouagadougou, Burkina Faso. *BMC Microbiol*, doi:10.1186/s12866-025-04515-1 (2025).

8 Wilson, C. N. *et al.* Salmonella carriage by geckos detected within households in Malawi. *One Health*, doi:10.1016/j.onehlt.2024.100848 (2024).

9 R: A language and environment for statistical computing (R Foundation for Statistical Computing, Vienna, Austria, 2025).

10 psych: Procedures for Psychological, Psychometric, and Personality Research v. 2.5.6 (Northwestern University, Evanston, Illinois, 2025).

11 Tay, J. K., Narasimhan, B. & Hastie, T. Elastic net regularization paths for all generalized linear models. *Journal of statistical software* **106**, 1-31 (2023).

12 A package for survival analysis in R (R Foundation for Statistical Computing, 2024).

13 Stan Reference Manual v. 2.37.0 (2025).

14 bayesplot: Plotting for Bayesian Models v. 1.14.0 (2025).

15 cmdstanr: R Interface to 'CmdStan' (2025).

16 posterior: Tools for Working with Posterior Distributions v. 1.6.1 (2025).

17 loo: Efficient leave-one-out cross-validation and WAIC for Bayesian models v. 2.8.0 (2024).

18 tmap: Thematic Maps in R v. 4.2 (CRAN (R package), 2024).

19 osmdata: Import OpenStreetMap Data as Simple Features or Spatial Objects v. 0.3.0 (R package, 2023).

20 OpenStreetMap Contributors. *OpenStreetMap*, <https://www.openstreetmap.org/#map=6/54.91/-3.43> (2023).

21 Chen, S., Zhou, Y., Chen, Y. & Gu, J. fastp: an ultra-fast all-in-one FASTQ preprocessor. *Bioinformatics* **34**, i884-i890, doi:10.1093/bioinformatics/bty560 (2018).

22 Langmead, B. & Salzberg, S. L. Fast gapped-read alignment with Bowtie 2. *Nature Methods* **9**, 357-359, doi:10.1038/nmeth.1923 (2012).

23 Lu, J. *et al.* Metagenome analysis using the Kraken software suite. *Nature Protocols* **17**, 2815-2839, doi:10.1038/s41596-022-00738-y (2022).

24 Hall, M. B. Rasusa: randomly subsample sequencing reads to a specified coverage. *Journal of Open Source Software* **7**, 3941, doi:10.21105/joss.03941 (2022).

25 Bankevich, A. *et al.* SPAdes: a new genome assembly algorithm and its applications to single-cell sequencing. *Journal of Computational Biology* **19**, 455-477, doi:10.1089/cmb.2012.0021 (2012).

26 Gurevich, A., Saveliev, V., Vyahhi, N. & Tesler, G. QUAST: quality assessment tool for genome assemblies. *Bioinformatics* **29**, 1072-1075, doi:10.1093/bioinformatics/btt086 (2013).

27 Parks, D. H., Imelfort, M., Skennerton, C. T., Hugenholtz, P. & Tyson, G. W. CheckM: assessing the quality of microbial genomes recovered from isolates, single cells, and metagenomes. *Genome Research* **25**, 1043-1055, doi:10.1101/gr.186072.114 (2015).

28 Rigby, J. *et al.* Diversity of Salmonella enterica isolates from urban river and sewage water in Blantyre, Malawi. *PLoS neglected tropical diseases* **19**, e0012413 (2025).

29 Yoshida, C. E. *et al.* The Salmonella In Silico Typing Resource (SISTR): an open web-accessible tool for rapidly typing and subtyping draft Salmonella genome assemblies. *PLOS ONE* **11**, e0147101, doi:10.1371/journal.pone.0147101 (2016).

30 mlst: scan contig files against PubMLST typing schemes v. 2.35.0 (GitHub, 2026).

31 Feldgarden, M. *et al.* AMRFinderPlus and the Reference Gene Catalog facilitate examination of the genomic links among antimicrobial resistance, stress response, and virulence. *Scientific Reports* **11**, 12728, doi:10.1038/s41598-021-91456-0 (2021).

32 Snippy: rapid haploid variant calling and core genome alignment v. 4.6.0 (GitHub, 2026).

33 Seemann, T. Prokka: rapid prokaryotic genome annotation. *Bioinformatics* **30**, 2068-2069, doi:10.1093/bioinformatics/btu153 (2014).

34 Tonkin-Hill, G. *et al.* Producing polished prokaryotic pangenomes with the Panaroo pipeline. *Genome Biology* **21**, 180, doi:10.1186/s13059-020-02090-4 (2020).

35 Wong, T. K. F. *et al.* IQ-TREE 3: phylogenomic inference software using complex evolutionary models. *Molecular Biology and Evolution* **43**, msag117, doi:10.1093/molbev/msag117 (2026).

36 Jia, C. *et al.* Distinct genomic trajectory among invasive Salmonella Typhimurium ST313 infections. *Nature Communications* (2026).

37 Pulford, C. V. *et al.* Stepwise evolution of Salmonella Typhimurium ST313 causing bloodstream infection in Africa. *Nature microbiology* **6**, 327-338 (2021).
